# Prioritizing Implementation Strategies to Improve TB Demand, Access, and Care-seeking in High-Burden Settings: A Multi-Phase Approach Combining AI-Simulated Consultation with Global Stakeholder Engagement

**DOI:** 10.64898/2026.12.07.26369867

**Authors:** Andrew D. Kerkhoff, Kalee Singh, Ketholelie Angami, Mercy Kukundakwe, Mangala Namasivayam, Nyiko Kubai, Thea Sigerman, Matthew Brandner, Erica Lessem, Priya B. Shete

## Abstract

**Background:** Many evidence-based implementation strategies exist to improve outcomes across the tuberculosis (TB) care cascade, but programs in high-burden settings lack guidance on which strategies are most likely to be effective for their complex barriers, especially with limited resources.

**Methods:** From August to November 2025, we conducted a four-phase stakeholder engagement process to prioritize implementation strategies for improving TB outcomes in high-burden settings. We compiled candidate strategies from the Expert Recommendations for Implementing Change (ERIC) and Behavior Change Technique (BCT) taxonomies. In Phase 1, 10 diverse AI-simulated TB stakeholder personas evaluated strategies against the APEASE (Acceptability, Practicability, Effectiveness, Affordability, Side-effects, Equity) criteria and screened out less promising strategies. In Phase 2, a TB Community Advisory Board (CAB) rated strategies on impact and feasibility to identify a manageable set of promising strategies for detailed evaluation. Phase 3 convened regional stakeholder workshops in India and Kenya for a detailed APEASE-grounded evaluation of strategies to identify those with the greatest potential to improve demand, access, and care-seeking. Phase 4 engaged global policy and program stakeholders to assess current implementation gaps and relative priority for each strategy. The final prioritized strategies (i.e., TB Change Strategies) were classified against a validated, TB-specific barrier set to assess direct barrier-modification coverage.

**Results:** From 84 candidate strategies, AI-simulated consultation (Phase 1) identified 52 potentially promising strategies for TB programs. CAB review (n=9) and expert consolidation (Phase 2) yielded 30 highly promising strategies for detailed evaluation. Phase 3 participants (n=58 from 24 countries) rated all 30 strategies highly for acceptability, effectiveness, safety, and equity, with greater variation in affordability and practicability; from these, 12 strategies were prioritized. In Phase 4, participants (n=12) reported that most strategies were already implemented to some extent, but with insufficient scale, consistency, and sustainment. Feedback across phases led to further refinement of the 12 TB Change Strategies, including four as a Foundational, multi-level, multicomponent strategy (“DASH-4-TB”) that could directly address 77% (30/39) of TB prevention and care barriers.

**Conclusions:** This novel multi-phase stakeholder-engagement approach identified and refined 12 highly promising, intervention-agnostic implementation strategies to increase demand, access, and care-seeking for TB services in high-burden settings.

**Contributions to the literature:**

- Demonstrates a novel AI-simulated stakeholder consultation method for efficiently screening large numbers of implementation strategies before human stakeholder evaluation.
- Provides the first systematic prioritization of contextually appropriate implementation strategies with strong potential to improve TB outcomes by increasing demand, access, and care-seeking in high-burden, resource-limited settings.
- Establishes a foundational, multicomponent implementation strategy (DASH-4-TB), agnostic to specific interventions or tools, that can directly address most TB care barriers across patient/community, frontline healthcare worker, and health system levels.

## Background

Despite the availability of effective interventions for tuberculosis (TB) prevention, diagnosis, treatment, and care, critical gaps persist across the TB care cascade in high-burden settings.^1,2^ TB preventive treatment coverage remains low, reaching only 60% of people living with HIV and 26% of eligible household contacts of people with TB.^1^ Additionally, an estimated 2.2 million people with TB remain undiagnosed or unreported annually, with only 59% of those diagnosed receiving WHO-recommended rapid molecular testing.^1^ Further, despite the availability of shorter regimens, treatment success rates remain at 90% for drug-susceptible TB and 70% for drug-resistant TB.^1^ These gaps reflect not only the availability of specific TB innovations but also failures to ensure that people are aware of TB services, motivated to seek care, and able to access and sustain engagement with appropriate interventions.^3,4^ Collectively, these gaps contribute to more than 10 million new TB cases and 1.1 million TB-related deaths each year. ^1^

Closing these pervasive gaps will require strengthening implementation by better leveraging evidence-based strategies and accounting for the resources and needs of TB programs in high-burden settings. This is even more pressing as national and global health budgets become increasingly constrained, making it essential to prioritize the strategies most likely to be effective and feasible. Several comprehensive taxonomies exist for strategies to promote adoption of evidence-based practices, of which two of the most applied are the Expert Recommendations for Implementing Change (ERIC) compilation and the Behavior Change Technique (BCT) taxonomy. ERIC provides 73 discrete implementation strategies with standardized definitions, primarily operating at organizational and system levels, addressing how health systems and programs can be structured to support evidence-based practice. The BCT taxonomy, drawn from behavioral psychology, offers 93 techniques targeting individual-level behavior change mechanisms.^5,6^ Together, these taxonomies provide complementary coverage across implementation levels, from individual behavior change to system restructuring, offering a comprehensive foundation for strategy selection.^7^

Operationalizing strategies from within these general taxonomies presents several challenges for TB programs in low- and middle-income countries (LMICs). First, strategies are defined in technical language intended for academic audiences rather than frontline implementers, and the descriptions can be vague, limiting accessibility and clarity for program decision-makers. Second, these taxonomies and the strategies within them may be unfamiliar to program implementers, and the sheer number of available strategies with limited guidance on their relative promise makes selection difficult.^8,9^ Third, most strategy compilations were developed in high-income country contexts and have not been systematically evaluated for appropriateness in high TB burden, resource-limited settings, where system and policy-level strategies may be less modifiable, and programs must work within rigid constraints.^10–13^ Lastly, most strategies have not been vetted by the communities most affected by TB or the frontline healthcare workers (HCWs) most responsible for delivering the services shaped by their use.

To address these gaps, we conducted a multi-phase, stakeholder-engaged process to identify, evaluate, and prioritize implementation strategies specifically for improving TB outcomes across the care cascade in high-burden settings, with a focus on enhancing demand, access, and care-seeking. This work forms a core component of TB-DASH (Accelerating Demand, Access, and Seeking of TB-related Health Services), a global initiative to develop an evidence-based framework and operational tools that help TB programs, affected communities, researchers, and implementing partners select and design context-appropriate implementation strategies based on the specific barriers they face.

## Methods

### Overview

From August to November 2025, we conducted a multi-phase process combining evidence synthesis with stakeholder engagement to prioritize implementation strategies that address individual, HCW, and system-level barriers and improve TB outcomes across the care cascade in high-burden settings. Following this process, the resulting strategies were refined to account for stakeholder feedback and mapped against a validated TB barrier set to assess which barriers each strategy could directly modify.^14^ Each step is described in detail below.

### Strategy Compilation

We compiled 84 candidate implementation strategies from three primary sources. We initially included all 73 strategies from ERIC, the most widely used taxonomy of implementation strategies, which primarily operate at organizational and system levels.^15,16^ To better address individual and HCW barriers across the cascade, we supplemented ERIC strategies with 11 additional strategies, primarily targeting individual-level behavior change. Nine were identified by cross-referencing the StrategEase Tool (The Center for Implementation),^17^ a curated compilation of strategies from ERIC,^15,16^ the Behavior Change Technique (BCT) taxonomy,^5,6^ the Effective Practice and Organisation of Care (EPOC) taxonomy,^18^ and intervention mapping sources;^19^ we selected from strategies that did not directly overlap with any ERIC strategies. Two additional BCTs were identified from a scoping review of the TB implementation research literature (manuscript in preparation) as commonly applied and promising for improving demand, care-seeking, uptake, and retention in TB services (prevention, diagnosis, treatment, and/or post-TB care). All strategies and their source taxonomy are summarized in **Additional file 1: Table S1**.

For stakeholder engagement activities, we presented these as “TB Change Strategies” rather than “implementation strategies.” This terminology, aligning with the BCTs and the StrategEase Tool,^5,6,17^ was chosen to be more accessible and action-oriented, to encompass behavior change at multiple levels. Change Strategies were defined for participants as approaches that specifically target barriers to help affected people and communities, HCWs, and TB programs use proven TB tools, treatments, and practices (i.e., interventions), by changing behaviors, removing obstacles, and building on existing strengths and resources.

### Phase 1: AI-Simulated Stakeholder Consultation

To efficiently evaluate and reduce the 84 candidate strategies to a more manageable number for human stakeholder evaluation, focusing on those with greater potential promise and appropriateness for TB programs in LMICs, we developed an AI-simulated stakeholder consultation approach.^20,21^ Using a single structured prompt (**Additional file 2**) to a large language model (LLM; ChatGPT-5, OpenAI), rather than autonomous AI agents, we created 10 diverse stakeholder personas representing individuals with distinct roles, geographic contexts, and perspectives relevant to TB care in LMICs (**Table 1**). Each persona was characterized by a stakeholder type, high TB burden country context, setting (e.g., urban, peri-urban, rural), level of focus (patient/community, HCW/provider, or facility/systems), and APEASE criteria emphasis (i.e., the criteria each persona was likely to weigh most heavily) reflecting likely priorities based on their role and context.^22^

**Table 1.**
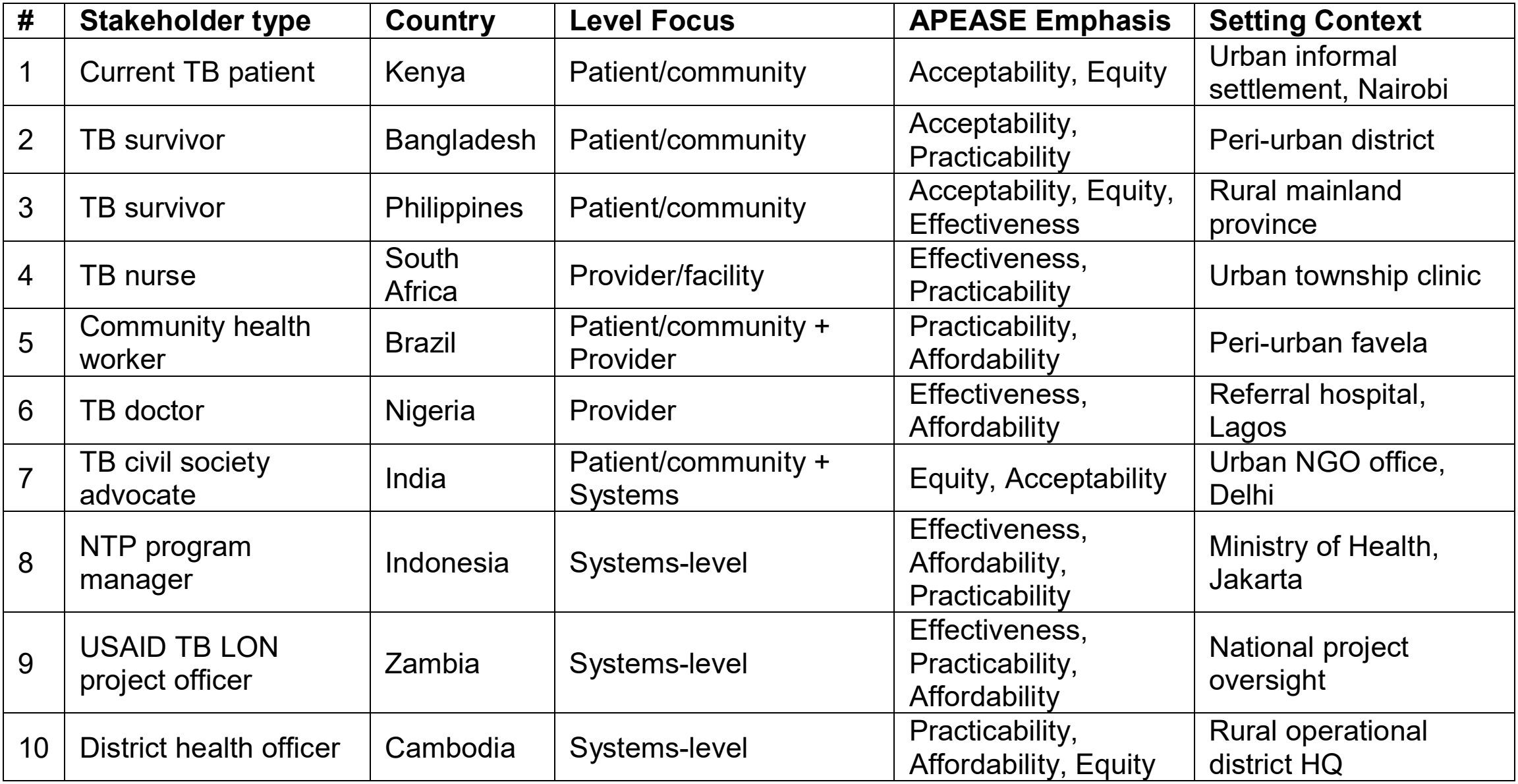
Overview of AI-simulated stakeholder characteristics.

Each simulated stakeholder evaluated all candidate strategies against the six APEASE criteria (Affordability, Practicability, Effectiveness, Acceptability, Side-effects/Safety, and Equity)^22^ using a 0-2 scale: 0 (does not meet criterion in most LMIC high TB burden contexts), 1 (partially meets criterion or context-dependent), 2 (strongly meets criterion in most contexts), with guardrails to minimize score inflation (**Additional file 2**). The study team (ADK, KS, PBS) reviewed AI-generated ratings for each strategy for consistency and plausibility, checking that variation across APEASE dimensions (e.g., affordability, practicability) aligned with expectations for each strategy type and that the accompanying AI-generated rationales reflected sound reasoning, with particular attention to confirming that deprioritized strategies were indeed a poorer fit for LMIC, high-burden TB settings.

As this consolidation step was intended to ensure the most relevant strategies advanced for further stakeholder evaluation, we applied a deliberately inclusive approach using three a priori criteria: strategies advanced if they ranked in the top 10 for at least one persona (strongly held individual priorities), in the overall top 20 across personas (strong aggregate support), or in the top 30 for at least two personas (moderate, shared support). One strategy, task shifting/changing job responsibilities, did not meet any criterion but was retained based on expert judgment due to its widespread use by TB programs in LMICs; the study team identified no additional highly relevant strategies for exception.

### Phase 2: TB Community Advisory Board Review and Expert Consolidation

To further reduce the number of strategies to a manageable set for in-person stakeholder consultation in Phase 3, and to complement and cross-check AI-simulated and study team assessments with the perspectives of people affected by TB and community advocates working on TB in these settings, we engaged the University of California, San Francisco Tuberculosis Research Advancement Center (UCSF TRAC) TB Community Advisory Board (CAB). The CAB comprised nine diverse community activists from TB-affected communities with representation from Uganda, Zimbabwe, Vietnam, and the San Francisco Bay Area.

In a two-hour facilitated virtual session, CAB members reviewed each strategy via a Qualtrics survey that included a plain-language title, an accessible description, and an illustrative example of a barrier the strategy could potentially address (**Additional file 3**). Accessible descriptions were generated using an LLM (Claude Opus version 4, Anthropic) and refined by the study team. CAB members rated each strategy on 4-point scales for (1) potential impact on TB outcomes in their setting and (2) feasibility in their setting.

Following CAB review, we applied a four-tier selection framework combining AI-simulated and CAB ratings to identify the most promising strategies (**Additional file 1: Table S2**). Three study team members with implementation science expertise (ADK, KS, PBS) then merged functionally related strategies to reduce redundancy (conceptual merging) and excluded those with lower perceived applicability or feasibility in resource-constrained TB programs (strategic exclusions) (**Additional file 1: Table S1**). Together, these processes yielded 30 strategies, the maximum considered manageable for rigorous in-person stakeholder evaluation (Phase 3).

### Phase 3: Regional Stakeholder Workshops

#### Workshop design and participants

We convened two regional workshops (in-person and virtual participation) to validate and conduct a detailed evaluation of the 30 prioritized strategies: the first in Hyderabad, India, on September 22-23, 2025, and the second in Nairobi, Kenya, on October 14-15, 2025; these have previously been described in detail. Each workshop spanned two days: Day 1 focused on barrier identification and prioritization (reported separately), and Day 2 focused on strategy evaluation.

Participants were recruited through TB advocacy networks, community-based organizations, national TB programs, and the research team’s professional networks. For this phase, we deliberately prioritized participation from individuals from high TB burden countries typically underrepresented in TB policy discussions: TB survivors, community advocates, and frontline HCWs. To facilitate in-person participation, stakeholders were reimbursed for travel and accommodation.

#### Strategy evaluation process

Before participants began the evaluation, study team members (ADK, KS, PBS) provided an overview of the exercise, introduced the APEASE criteria^22^ with TB-specific definitions (**Additional file 4**), and answered participants’ questions. Strategies were evaluated across six one-hour blocks of five strategies each, with each strategy allocated up to 10 minutes. For each strategy, a study team member presented a standardized overview slide (**Figure 1).**

**Figure 1.**
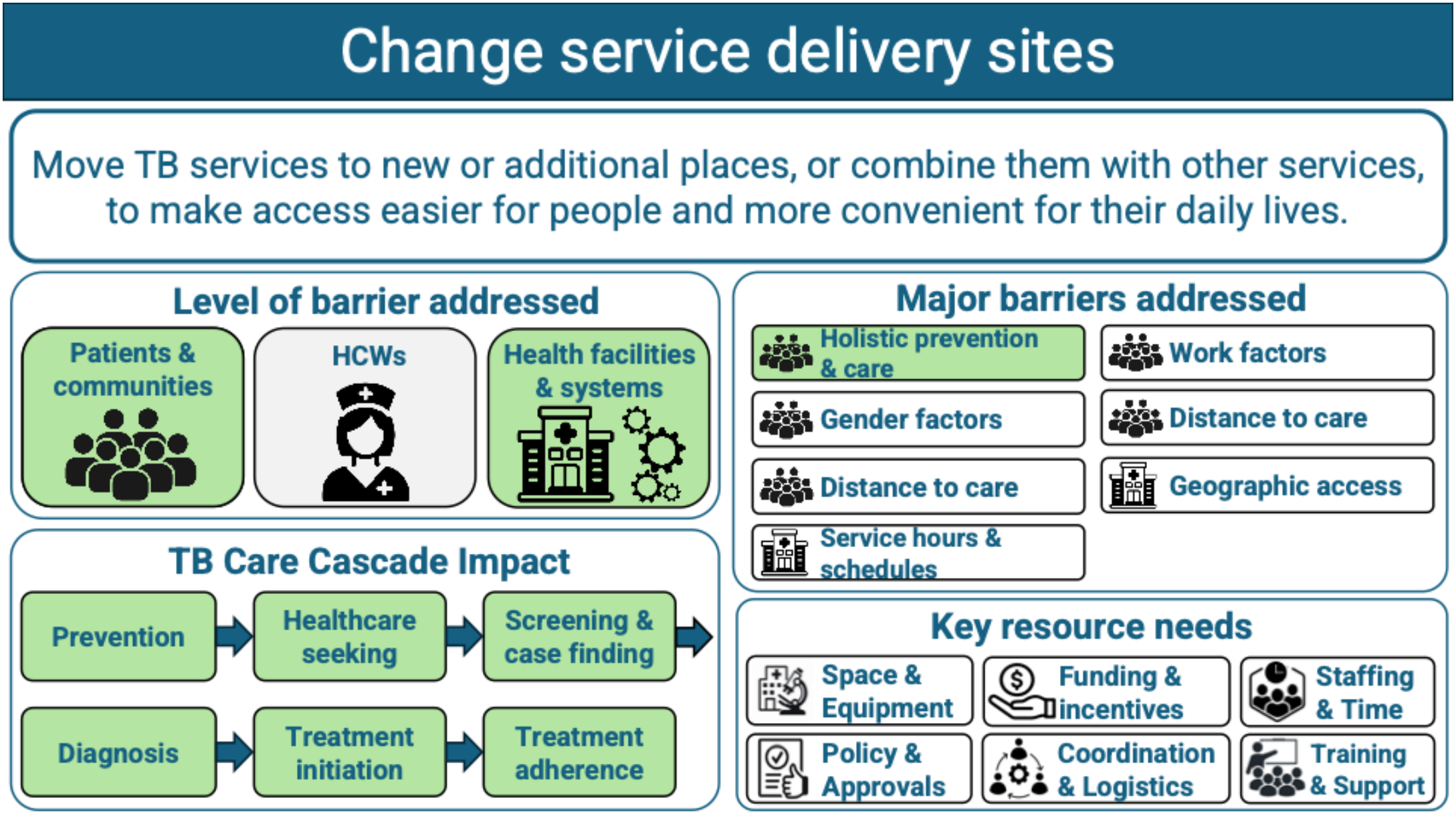
Example of a TB Change Strategy overview slide presented to participants. Each slide included an accessible description, the level(s) at which the strategy addresses barriers, the care cascade steps it could affect, the major barriers addressed (including priority barriers identified on Day 1), and key resource requirements. Note that the strategy title reflects what was actually shown to participants and that, due to visual space and session time constraints, major barriers reflect most but not all barriers directly modifiable by that strategy.

Following presentation of each strategy, participants had five minutes to complete a Likert-style evaluation rating the strategy against each of the six APEASE criteria,^22^ with optional open-ended feedback, focusing on the most significant challenges to operationalizing the strategy in their setting. Evaluations were administered via Sawtooth Discovery and completed on participants’ computers, tablets, or phones. As they evaluated each strategy, participants were instructed to consider their experience with TB programs and services, including typical resources, staff, and conditions in settings they were familiar with. Any remaining time within each one-hour block was used for group discussion of the strategies presented, facilitated by community TB technical advisors (KA, MK, MN, NK) and focused on participants’ experiences, perceived challenges, and opportunities.

### Phase 4: Global Policy and Program Stakeholder Workshop

#### Workshop design and participants

To complement community-centered regional workshops with perspectives from global policy, program, and regulatory stakeholders, we convened a three-hour workshop in Copenhagen, Denmark, on November 19, 2025, as part of the Union World Conference on Lung Health. The purpose was to sensitize partners to the TB-DASH framework and to gather feedback on implementation gaps and priorities. Participants were recruited through the study team’s professional networks and included funders, national TB program managers, implementers, and industry representatives. In contrast to Phase 3, which prioritized TB survivors and frontline HCWs, Phase 4 engaged stakeholders with decision-making authority over resource allocation and program scale-up.

#### Prioritizing strategies for demand, access, and care-seeking

While Phase 3 evaluated all 30 prioritized strategies across the full TB care cascade, Phase 4 focused specifically on strategies with the greatest potential direct effects on barriers to demand, access, and care-seeking, corresponding to the earlier steps in the TB care cascade, which have the largest current gaps globally and thus offer the greatest opportunity for improving TB outcomes.^1,2,23^

Based on Phase 3 APEASE ratings and stakeholder feedback, as well as expert judgment regarding each strategy’s mechanism of action,^24^ study team members (ADK, KS, PS) applied a demand-side lens to identify a set of 12 strategies with the greatest direct potential to build demand, expand access, and promote care-seeking. Candidate strategies were deprioritized if they were primarily formative or preparatory, exerted their greatest effects later in the care cascade (e.g., after engagement), or were felt by stakeholders to be very broad and difficult to operationalize; the rationale for inclusion or exclusion of each candidate strategy is provided in **Additional file 1: Table S3**. The resultant strategies were organized into four categories reflecting the level at which they predominantly act: (1) partner with communities and stakeholders (cross-cutting), (2) build community knowledge, awareness, and trust, (3) strengthen HCW capacity and support, and (4) address practical and structural barriers to care (**Additional file 1: Table S4**).

#### Implementation status and priority assessment

For each strategy, a study team member first presented a standardized slide with the same components used in Phase 3 (**Figure 1**). Using an electronic survey, participants then assessed for each strategy: current implementation status in high-burden settings; whether they were actively involved in its planning, implementation, or evaluation; potential impact on TB demand, access, and care-seeking; relative priority compared with other TB implementation activities; main challenges to current use; and resources most needed for more effective implementation. Participants could also provide optional open-ended comments.

### Analysis for Stakeholder Engagement

#### Quantitative analysis

In Phase 1, each persona’s six APEASE ratings for a strategy were averaged with equal weighting to give a persona-level score, ^22^ and these scores were then averaged across all personas to give each strategy’s overall score. In Phase 2, mean impact and feasibility ratings were calculated; to examine convergent validity between AI-simulated and human stakeholder evaluations, we compared overlap in top-ranked strategies across Phases 1 and 2. In Phase 3, each strategy’s mean rating was calculated for every APEASE criterion and across all six, for both regions combined and separately. In Phase 4, proportions were calculated for implementation status, priority rankings, main challenges, and resource needs.

#### Qualitative analysis

Open-ended feedback from Phase 3 workshops (collected through surveys and group discussions) was synthesized via inductive thematic analysis.^25^ Analysis focused on understanding the contextual, organizational, and social factors influencing implementation feasibility, identifying common implementation challenges, contextual adaptations, and resource needs while capturing both cross-cutting and context-specific considerations that informed strategy prioritization and refinement.

#### Strategy Refinement and Barrier Mapping

Following Phase 4, the 12 prioritized strategies were refined to finalize their titles and operational definitions. Refinement incorporated feedback gathered from stakeholders across all phases with the goal of ensuring each strategy was clear and specific enough to be put into practice and included options for operationalizing that were feasible even with very limited resources.

The refined strategies were then mapped against a systematically derived set of 39 TB care barriers spanning patient/community, HCW, and health system levels (**Additional file 1: Table S5)**.^14,26,27^ For each of the 468 strategy–barrier pairs, we classified the strategy’s likely effect as direct (an intrinsic mechanism that could modify the barrier itself) or not direct (an indirect or implausible effect). Initial classifications were generated by an LLM (Claude Opus 5, Anthropic) and reviewed by one reviewer (ADK); pairs with disagreement or uncertainty were independently re-reviewed by a second reviewer (KS) and resolved by consensus. Each pair classified as direct was then confirmed by developing a one-sentence mechanistic description (**Additional file 8**); pairs without a clearly defensible mechanism were re-reviewed (ADK and KS) and reclassified where indicated.

## Ethics Statement

This study was reviewed by the University of California, San Francisco Institutional Review Board and determined not to meet the threshold for human subjects research (#26-45819). Involvement of people and communities affected by TB is reported using the Guidance for Reporting Involvement of Patients and the Public long form (GRIPP2-LF) checklist (**Additional file 5**).^28^

## Results

The multi-phase process and its results are summarized in **Figure 2**.

**Figure 2.**
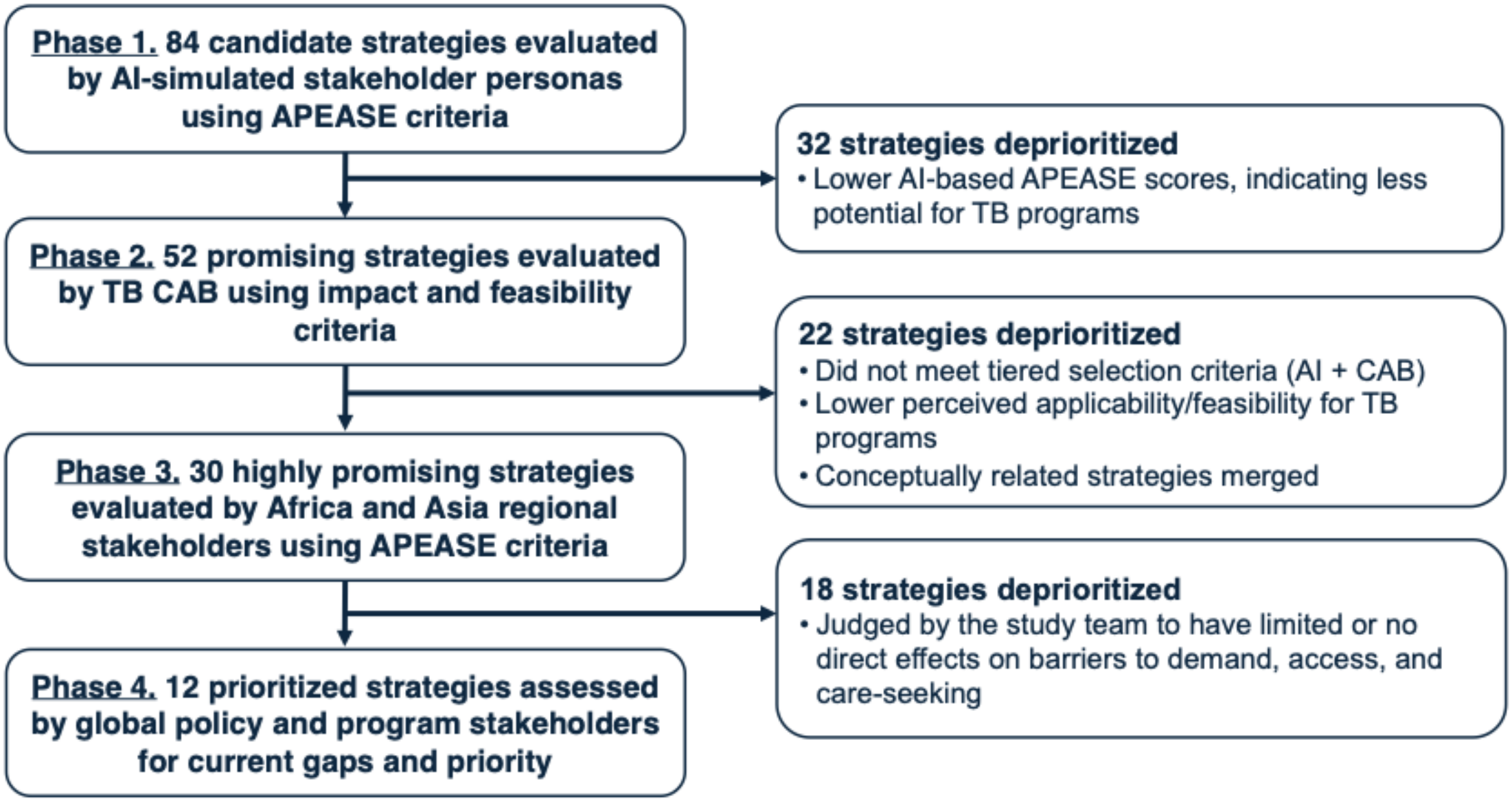
**Overview of the Multi-Phase Process for Identifying, Consolidating, and Prioritizing TB Change Strategies**

### Phase 1 Results: AI-Simulated Stakeholder Consultation and Consolidation

AI-simulated ratings of the 84 candidate Change Strategies revealed substantial variation, with overall mean APEASE scores (range: 0-2) ranging from 0.38 to 2.0. There were 28 strategies that had an overall mean score of ≥1.9, 45 strategies with a mean score of 1-1.89, and 11 strategies with a mean score of <1. Lower-scoring strategies tended to have lower affordability and practicability ratings compared to other APEASE criteria (**Additional file 1: Table S6**) and were predominantly structural or policy-focused. Overall, 51 (61%) strategies met at least one of the three criteria for further evaluation (**Additional file 1: Table S1**). One additional strategy (Revise professional roles) was retained by the study team, leaving 52 strategies for evaluation in Phase 2.

### Phase 2 Results: CAB Review and Consolidation

Of the 52 Change Strategies evaluated by the 9 CAB members, impact scores ranged from 2.89 to 3.78 (out of 4) and feasibility scores from 2.33 to 3.67 (out of 4). Application of the tiered selection criteria identified 43 strategies meeting at least one tier criterion: 14 in Tier 1 (strong alignment), 9 in Tier 2 (moderate alignment), 10 in Tier 3 (CAB endorsed), and 10 in Tier 4 (high impact potential); 9 strategies did not meet any tier criteria and were excluded after review and agreement by the study team. Of these 52 strategies, 28 also scored ≥1.9 in AI-simulated evaluation, and 17 (61%) of these were also rated in the top half by CAB members on combined impact and feasibility.

Expert-guided consolidation further refined this set through conceptual merging (15 strategies merged into 7 strategies) and strategic exclusions (n=5 strategies), leaving 30 strategies for detailed evaluation in Phase 3. The details of merged and strategically excluded strategies, along with their rationales, are provided in **Additional file 1: Table S1**.

### Phase 3 Results: Regional Workshop Evaluation

A total of 58 stakeholders from 24 high TB burden countries participated across both workshops and evaluated the candidate strategies (28 in India, 30 in Kenya; **Additional file 1: Table S7**); This comprised 17 (29%) community representatives, 20 (35%) frontline HCWs, 12 (21%) policy- and decision-makers, 7 (12%) researchers, and 2 (3%) with other roles; 14 (24%) participants reported they were TB survivors.

Overall, all 30 candidate TB Change Strategies were rated favorably by stakeholders, with overall mean scores ranging from 3.41 to 3.79 (out of 4) (**Table 3**). Ratings were consistently high for acceptability, safety, effectiveness, and equity, with greater variation for affordability and practicability (**Table 3**). There was substantial concordance between the Asia and Africa workshops, with similar results observed across all APEASE dimensions (**Additional file 1: Tables S8a and S8b**).

**Table 3.**
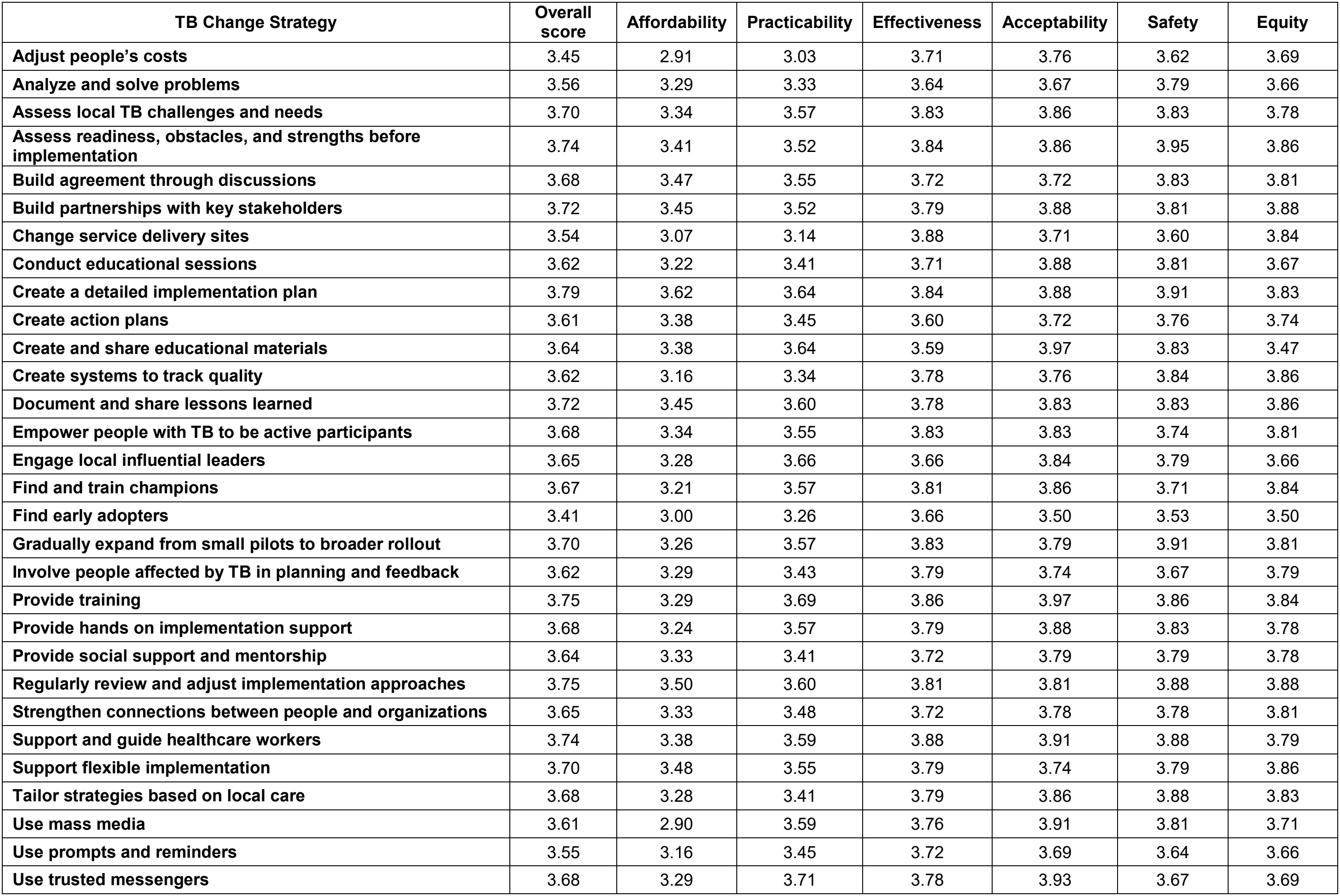
Results of the Asia and Africa regional stakeholder workshop evaluation of the 30 candidate TB Change Strategies according to each APEASE domain. Scores ranged from 1 to 4 (4 being the most favorable), and results represent the mean score overall or for each APEASE domain across the 58 in-person and virtual stakeholders. Strategy titles reflect what was shown to participants.

| **TB Change Strategy** | **Overall score** | **Affordability** | **Practicability** | **Effectiveness** | **Acceptability** | **Safety** | **Equity** |
|---|---|---|---|---|---|---|---|
| **Adjust people’s costs** | 3.45 | 2.91 | 3.03 | 3.71 | 3.76 | 3.62 | 3.69 |
| **Analyze and solve problems** | 3.56 | 3.29 | 3.33 | 3.64 | 3.67 | 3.79 | 3.66 |
| **Assess local TB challenges and needs** | 3.70 | 3.34 | 3.57 | 3.83 | 3.86 | 3.83 | 3.78 |
| **Assess readiness, obstacles, and strengths before implementation** | 3.74 | 3.41 | 3.52 | 3.84 | 3.86 | 3.95 | 3.86 |
| **Build agreement through discussions** | 3.68 | 3.47 | 3.55 | 3.72 | 3.72 | 3.83 | 3.81 |
| **Build partnerships with key stakeholders** | 3.72 | 3.45 | 3.52 | 3.79 | 3.88 | 3.81 | 3.88 |
| **Change service delivery sites** | 3.54 | 3.07 | 3.14 | 3.88 | 3.71 | 3.60 | 3.84 |
| **Conduct educational sessions** | 3.62 | 3.22 | 3.41 | 3.71 | 3.88 | 3.81 | 3.67 |
| **Create a detailed implementation plan** | 3.79 | 3.62 | 3.64 | 3.84 | 3.88 | 3.91 | 3.83 |
| **Create action plans** | 3.61 | 3.38 | 3.45 | 3.60 | 3.72 | 3.76 | 3.74 |
| **Create and share educational materials** | 3.64 | 3.38 | 3.64 | 3.59 | 3.97 | 3.83 | 3.47 |
| **Create systems to track quality** | 3.62 | 3.16 | 3.34 | 3.78 | 3.76 | 3.84 | 3.86 |
| **Document and share lessons learned** | 3.72 | 3.45 | 3.60 | 3.78 | 3.83 | 3.83 | 3.86 |
| **Empower people with TB to be active participants** | 3.68 | 3.34 | 3.55 | 3.83 | 3.83 | 3.74 | 3.81 |
| **Engage local influential leaders** | 3.65 | 3.28 | 3.66 | 3.66 | 3.84 | 3.79 | 3.66 |
| **Find and train champions** | 3.67 | 3.21 | 3.57 | 3.81 | 3.86 | 3.71 | 3.84 |
| **Find early adopters** | 3.41 | 3.00 | 3.26 | 3.66 | 3.50 | 3.53 | 3.50 |
| **Gradually expand from small pilots to broader rollout** | 3.70 | 3.26 | 3.57 | 3.83 | 3.79 | 3.91 | 3.81 |
| **Involve people affected by TB in planning and feedback** | 3.62 | 3.29 | 3.43 | 3.79 | 3.74 | 3.67 | 3.79 |
| **Provide training** | 3.75 | 3.29 | 3.69 | 3.86 | 3.97 | 3.86 | 3.84 |
| **Provide hands on implementation support** | 3.68 | 3.24 | 3.57 | 3.79 | 3.88 | 3.83 | 3.78 |
| **Provide social support and mentorship** | 3.64 | 3.33 | 3.41 | 3.72 | 3.79 | 3.79 | 3.78 |
| **Regularly review and adjust implementation approaches** | 3.75 | 3.50 | 3.60 | 3.81 | 3.81 | 3.88 | 3.88 |
| **Strengthen connections between people and organizations** | 3.65 | 3.33 | 3.48 | 3.72 | 3.78 | 3.78 | 3.81 |
| **Support and guide healthcare workers** | 3.74 | 3.38 | 3.59 | 3.88 | 3.91 | 3.88 | 3.79 |
| **Support flexible implementation** | 3.70 | 3.48 | 3.55 | 3.79 | 3.74 | 3.79 | 3.86 |
| **Tailor strategies based on local care** | 3.68 | 3.28 | 3.41 | 3.79 | 3.86 | 3.88 | 3.83 |
| **Use mass media** | 3.61 | 2.90 | 3.59 | 3.76 | 3.91 | 3.81 | 3.71 |
| **Use prompts and reminders** | 3.55 | 3.16 | 3.45 | 3.72 | 3.69 | 3.64 | 3.66 |
| **Use trusted messengers** | 3.68 | 3.29 | 3.71 | 3.78 | 3.93 | 3.67 | 3.69 |

### Stakeholder feedback on TB Change Strategies

Detailed insights from open-ended survey responses and facilitated group discussions are summarized in **Additional file 6**. Participants indicated that barriers to implementing Change Strategies were driven primarily by structural and system-level constraints rather than deficiencies in the strategies themselves. Funding and resource limitations were universally cited, particularly for strategies requiring sustained investment, such as mass media campaigns, champion programs, and expanded service delivery sites, with participants emphasizing the fragility of donor-dependent models and the difficulty of sustaining activities beyond pilot phases. HCW capacity and workload emerged as a major potential barrier, with participants noting that HCWs are “too busy” to take on additional implementation tasks. Participants in both regions emphasized that one-time trainings are insufficient; ongoing supervision, mentorship, and feedback are needed to maintain motivation and implementation fidelity over time. Infrastructure gaps, including limited internet connectivity, could limit the feasibility of strategies requiring digital systems (e.g., prompts and reminders, quality tracking). Participants also cautioned against ‘tokenistic’ engagement of people affected by TB and community champions, highlighting the need for fair compensation, recognition, and enabling environments to sustain involvement.

Regional differences in the implementation context also emerged. Asian regional stakeholders highlighted challenges such as lack of political will and power dynamics within hierarchical health systems, explaining that staff may be reluctant to speak openly in the presence of leadership. Stakeholders emphasized the need for flexibility in adapting guidelines to local contexts rather than rigidly interpreting them. They also noted that national strategies often overlook local realities and marginalized populations, and that implementation activities can have unintended consequences such as diverting HCWs from direct patient care. African regional stakeholders emphasized coordination gaps between planning and execution, challenges in scaling beyond pilot programs, and the limited use of local data to inform development of sub-national TB strategies.

### Phase 4 Results: Global Stakeholder Workshop

Twelve regional and global stakeholders participated in the Denmark workshop, including technical assistance providers (n=6), national TB program managers (n=2), researchers (n=1), funders (n=1), and others (n=2); 11 had 10+ years of TB experience (**Additional file 1: Table S9**). Participants reported that all 12 prioritized TB Change Strategies were already being implemented in high-burden countries or regions of focus, though most commonly at a local or sub-national scale rather than nationwide (**Figure 3a, Additional file 1: Table S10**). The main challenges most frequently cited as affecting the current use of TB Change Strategies were insufficient resources (cited for all 12 strategies), insufficient scale or coverage (10 of 12), inconsistent/infrequent use (8 of 12), lack of follow-up and sustainment (7 of 12), and poor stakeholder coordination (3 of 12).

**Figure 3.**
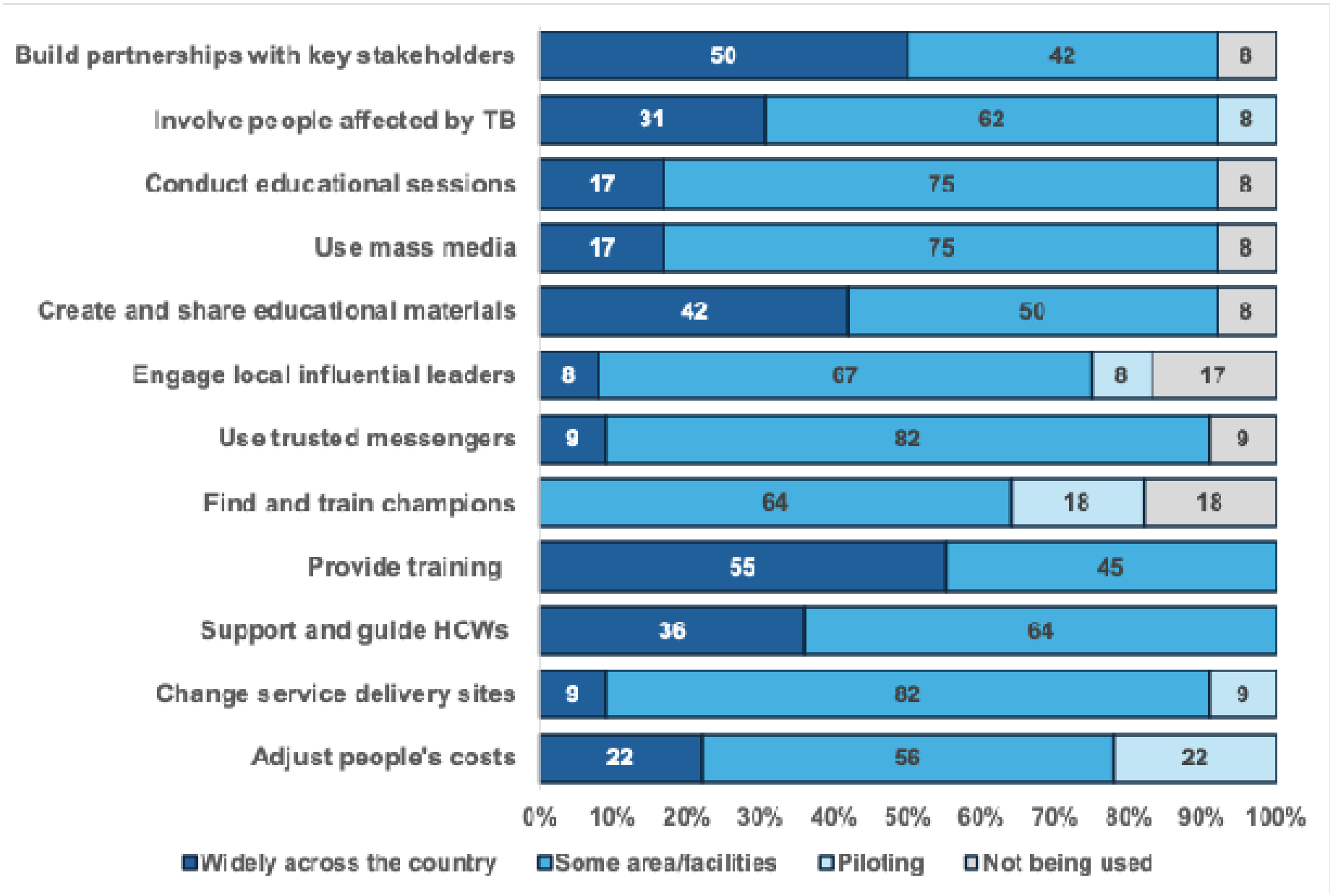
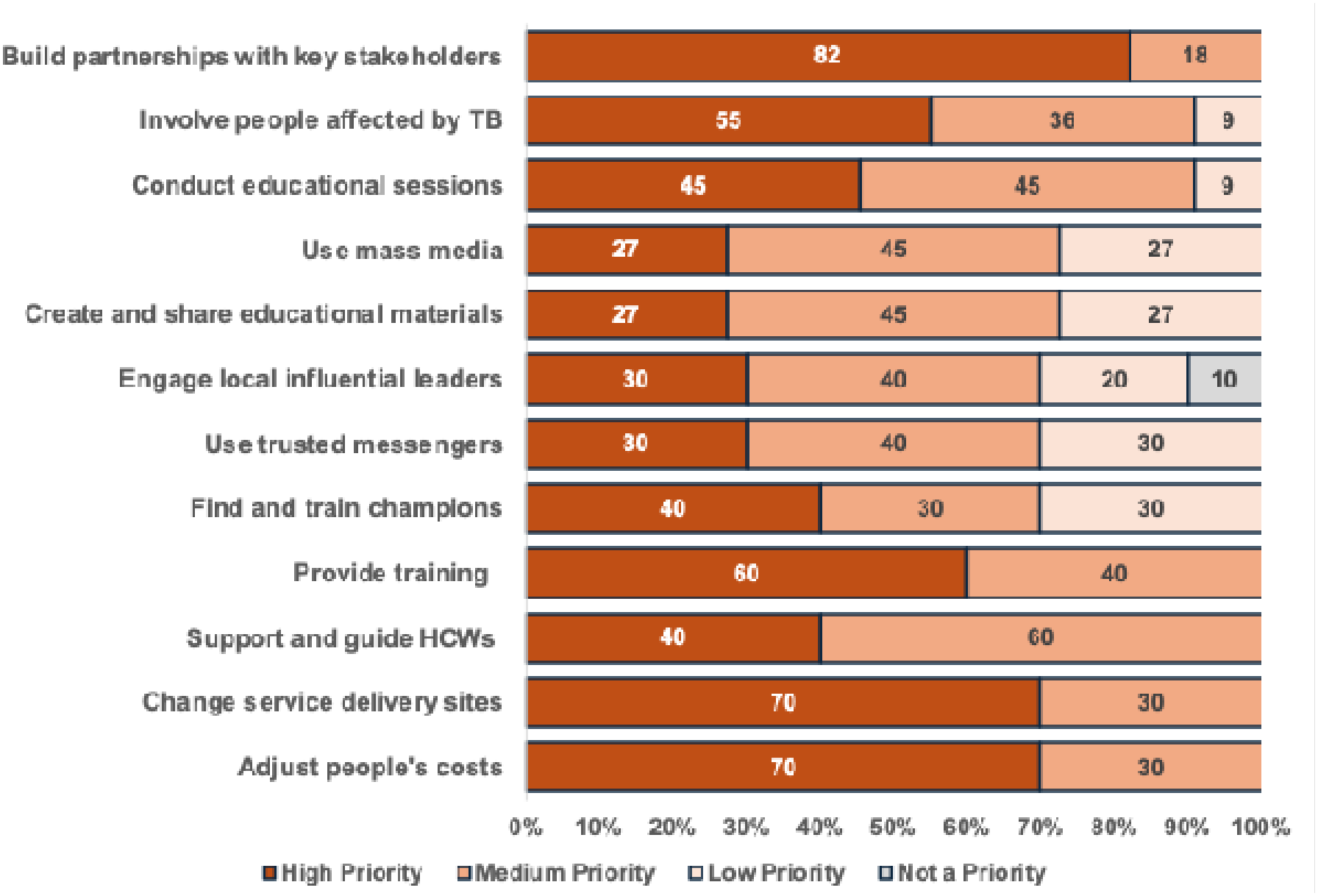
**Global Stakeholder Assessment of the 12 TB Change Strategies Prioritized for Improving Demand, Access, and Care Seeking for TB services (Phase 4)**. (a) Current degree of application for each strategy in the participants’ country/setting of focus. (b) Perceived priority for improving the application and scale of the strategy compared to improving the implementation of other TB activities. Numbers reflect the proportion of stakeholders in each category, per strategy. Strategy labels are the titles presented to participants; final strategy titles are provided in Table 4.

**Table 4.** Overview of the Foundational and Targeted TB Change Strategies and their associated coverage of TB care barriers. SYS refers to the systems level; HCW refers to the health care worker level; PAT refers to the patient/community level.

| **TB Change Strategy** | **Description** | **Barriers Directly Modifiable (of 39)** |
|---|---|---|
| ***Foundational Strategies (DASH-4-TB) – designed to be used together; recommended to be used for all TB programs and activities*** |  |  |
| **Build Community and Multisectoral Partnerships** (A. Partner with communities and stakeholders) | This strategy involves building sustained relationships with the groups and structures that can support TB efforts, such as communities, civil society, government sectors, the private sector, academia, and funders. It includes forming coalitions and partnerships, setting up advisory or coordinating bodies, sharing resources and expertise, and agreeing what each partner will do and decide. Partners bring reach, legitimacy, resources, and local knowledge, helping create the conditions for TB initiatives, including other TB Change Strategies, to be effective. | **8/39:** [SYS] Care Transitions, [SYS] Commitment and Policy, [SYS] Community Engagement, [SYS] Cross-Border & Regional Coordination, [SYS] Emergency Readiness, [SYS] Health Records and Data, [SYS] Multisectoral Coordination, [SYS] Public-Private Coordination |
| **Offer Tailored Educational Sessions**<br>(B. Build community knowledge, awareness, and trust) | This strategy provides structured, interactive opportunities to learn about TB, delivered one-on-one or in groups, formally or informally, and in person or virtually. While the focus is on communities, sessions can be designed for any group, such as HCWs, decision makers, and civil society. Sessions may address knowledge gaps, correct misconceptions, reduce stigma, build confidence to act, and promote uptake of available and new TB services. "Tailored" means sessions are adapted to the audience, local language and culture, and the specific knowledge gaps or misconceptions identified. | **6/39:** [PAT] Cultural Beliefs, [PAT] Fear and Concerns, [HCW] Knowledge (HCW), [PAT] Knowledge (Patient), [PAT] Stigma, [PAT] Symptom Perception |
| **Provide Enhanced Training**<br>(C. Strengthen HCW capacity and support) | This strategy focuses on building HCW capacity through ongoing, dynamic training approaches. "Enhanced" means training that includes features such as holistic content (clinical skills plus communication, stigma reduction, person-centered care), interactive and engaging methods (hands-on, case-based, role-plays), continuous learning, and sustainable capacity (train-the-trainer models). | **9/39:** [SYS] Alternative Protocols & Contingencies, [HCW] Attitudes (HCW), [HCW] Communication Skills, [SYS] Holistic Prevention and Care, [HCW] Knowledge (HCW), [HCW] Role Clarity, [PAT] Substance Use & Mental Health, [SYS] Training, [PAT] Trust in Healthcare |
| **Change How and Where Services Are Delivered**<br>(D. Address practical and structural barriers to care) | This strategy improves access by changing how and where TB services are delivered. Changing how, by redesigning workflows and care models, improves efficiency and the experience of care, and may include fast-track services, extended hours, reduced waiting times, appointment systems, differentiated service delivery, and multi-month dispensing. Changing where brings care closer to people through integration within primary care and other services, decentralization to lower levels of care, and community-based care. | **13/39:** [SYS] Care Environment, [SYS] Care Transitions, [PAT] Distance to Care, [PAT] Financial Factors, [PAT] Gender Factors, [SYS] Geographic Access, [SYS] Holistic Prevention and Care, [SYS] Service Hours & Schedules, [PAT] Stigma, [PAT] Substance Use & Mental Health, [PAT] Trust in Healthcare, [PAT] Work Factors, [HCW] Workload |
| ***Targeted Strategies – recommended to be added based on local barriers and available resources*** |  |  |
| **Engage People Affected by TB**<br>(A. Partner with communities and stakeholders) | This strategy centers the voices and lived experiences of people affected by TB, their families, and caregivers in design and implementation. It may include their involvement in planning and decision-making, co-design of services, delivery of the TB response, and assessment of how services are working, including through community consultations, representation in decision-making bodies, and feedback and grievance mechanisms. | **3/39:** [SYS] Community Engagement, [SYS] Intervention & Tool Acceptability, [PAT] Trust in Healthcare |
| **Use Mass and Social Media**<br>(B. Build community knowledge, awareness, and trust) | This strategy uses media to reach large populations with TB information. Media campaigns can raise awareness, correct misconceptions, reduce stigma, improve symptom recognition, and promote care-seeking and uptake of available and new TB services. Channels span traditional media such as radio, television, newspapers, billboards, megaphones, and community drama, and social or digital media such as Facebook, WhatsApp, TikTok, and SMS messaging. | **6/39:** [PAT] Cultural Beliefs, [PAT] Fear and Concerns, [SYS] Intervention & Tool Acceptability, [PAT] Knowledge (Patient), [PAT] Stigma, [PAT] Symptom Perception |
| **Create and Share Tailored Educational Materials**<br>(B. Build community knowledge, awareness, and trust) | This strategy involves developing and distributing materials that help people learn about TB. Materials can support community education, HCW reference, and engagement of stakeholders such as policymakers. "Tailored" means materials are adapted to local language, literacy levels, cultural context, and audience needs. Materials span print formats such as brochures, posters, flip charts, job aids, and pictorial guides, and digital formats such as videos, infographics, mobile apps, and audio or e-learning content. | **6/39:** [PAT] Cultural Beliefs, [PAT] Fear and Concerns, [HCW] Knowledge (HCW), [PAT] Knowledge (Patient), [PAT] Stigma, [PAT] Symptom Perception |
| **Secure Support from Local Leaders**<br>(B. Build community knowledge, awareness, and trust) | This strategy gains the endorsement and active support of people whose local authority or influence can affect access to TB activities, the conditions for participation, or whether specific TB actions can proceed. Leaders may include traditional and village chiefs, religious and faith leaders, traditional healers, politicians and local government officials, business and occupational representatives, and clinical opinion leaders. | **3/39:** [SYS] Commitment and Policy, [PAT] Gender Factors, [PAT] Work Factors |
| **Amplify Trusted Voices**<br>(B. Build community knowledge, awareness, and trust) | This strategy uses trusted messengers to deliver TB messages, reflecting the principle that who delivers a message can matter as much as the message itself. Credibility can stem from shared experience (TB survivors, peer educators, affected family members), professional expertise (experienced HCWs and CHWs), community standing (religious or community leaders), public profile (celebrities, sports stars, government officials), or anyone else regarded as credible by the group being reached. | **4/39:** [PAT] Cultural Beliefs, [PAT] Fear and Concerns, [PAT] Stigma, [PAT] Trust in Healthcare |
| **Find and Prepare Champions**<br>(B. Build community knowledge, awareness, and trust) | This strategy identifies and prepares individuals to take on active, ongoing roles supporting and advancing TB efforts within their settings. Through preparation and support, champions use their influence to build support, sustain momentum, and overcome resistance to TB activities. They may include TB survivor champions, community champions, clinical or facility champions, and management or policy champions. | **8/39:** [HCW] Attitudes (HCW), [SYS] Community Engagement, [PAT] Cultural Beliefs, [HCW] Knowledge (HCW), [PAT] Knowledge (Patient), [HCW] Motivation, [PAT] Stigma, [PAT] Trust in Healthcare |
| **Provide Supportive Supervision and Mentorship**<br>(C. Strengthen HCW capacity and support) | This strategy provides HCWs with ongoing supervision and mentorship focused on continuous improvement. "Supportive" means a non-punitive, developmental approach emphasizing problem-solving and skill-building rather than accountability alone. It includes formal supervision (observation, feedback, and supervisory visits) and relational mentorship (coaching, case consultation, peer learning, and communities of practice). | **9/39:** [HCW] Attitudes (HCW), [HCW] Communication Skills, [HCW] Knowledge (HCW), [HCW] Motivation, [HCW] Role Clarity, [SYS] Staffing, [PAT] Substance Use & Mental Health, [SYS] Supervision and Support, [SYS] Training |
| **Address Financial and Social Needs**<br>( D. Address practical and structural barriers to care) | This strategy removes financial, social, and practical barriers that prevent people affected by TB from accessing and remaining in TB care, whether by providing support directly or linking people with TB to existing services. Financial support may include transport vouchers, fee waivers, cash transfers, and compensation for lost wages. Broader material and social support may include nutritional support, childcare, housing, and linkage to social protection, disability, livelihood, employment, and legal services. | **6/39:** [SYS] Cost of Care, [PAT] Financial Factors, [PAT] Gender Factors, [SYS] Holistic Prevention and Care, [PAT] Legal Issues, [PAT] Work Factors |

The six strategies rated by stakeholders as highest priority for more consistent application and greater scale were: Build partnerships with key stakeholders (82%), Change service delivery sites (70%), Adjust people’s costs (70%), Provide training (60%), Involve people affected by TB (55%), and Conduct educational sessions (45%) (**Figure 3b**). The most consistently identified valuable resources for implementing these TB Change Strategies more effectively were practical guidance on different ways to implement the strategy (cited for 11 of 12 strategies), dedicated funding for the strategy (10 of 12), training/capacity building (7 of 12), evidence on the cost-effectiveness of different delivery approaches (7 of 12), and improved stakeholder coordination (4 of 12).

### Refinement and barrier coverage of prioritized TB Change Strategies

Through iterative refinement informed by stakeholder feedback across all phases, the titles and operational definitions of the 12 prioritized TB Change Strategies were finalized (**Table 4**, **Figure 4**). Within each of the four thematic strategy categories, one strategy was identified as ‘Foundational’ by virtue of its broad applicability regardless of TB program type or setting, its potential to be operationalized in some form even with very limited resources, and its potential to directly address a large number of barriers; together, these four form a multicomponent strategy (DASH-4-TB) intended to be implemented as an integrated bundle for building demand, access, and care-seeking for existing and new TB services: (a) Build Community and Multisectoral Partnerships, (b) Offer Tailored Educational Sessions, (c) Provide Enhanced Training, and (d) Change How and Where Services are Delivered. The remaining eight ‘Targeted Strategies’ are instead intended to be selected and applied in addition to the foundational strategies based on locally prioritized barriers and available resources, recognizing that not every strategy is necessary or feasible in every setting.

**Figure 4.**
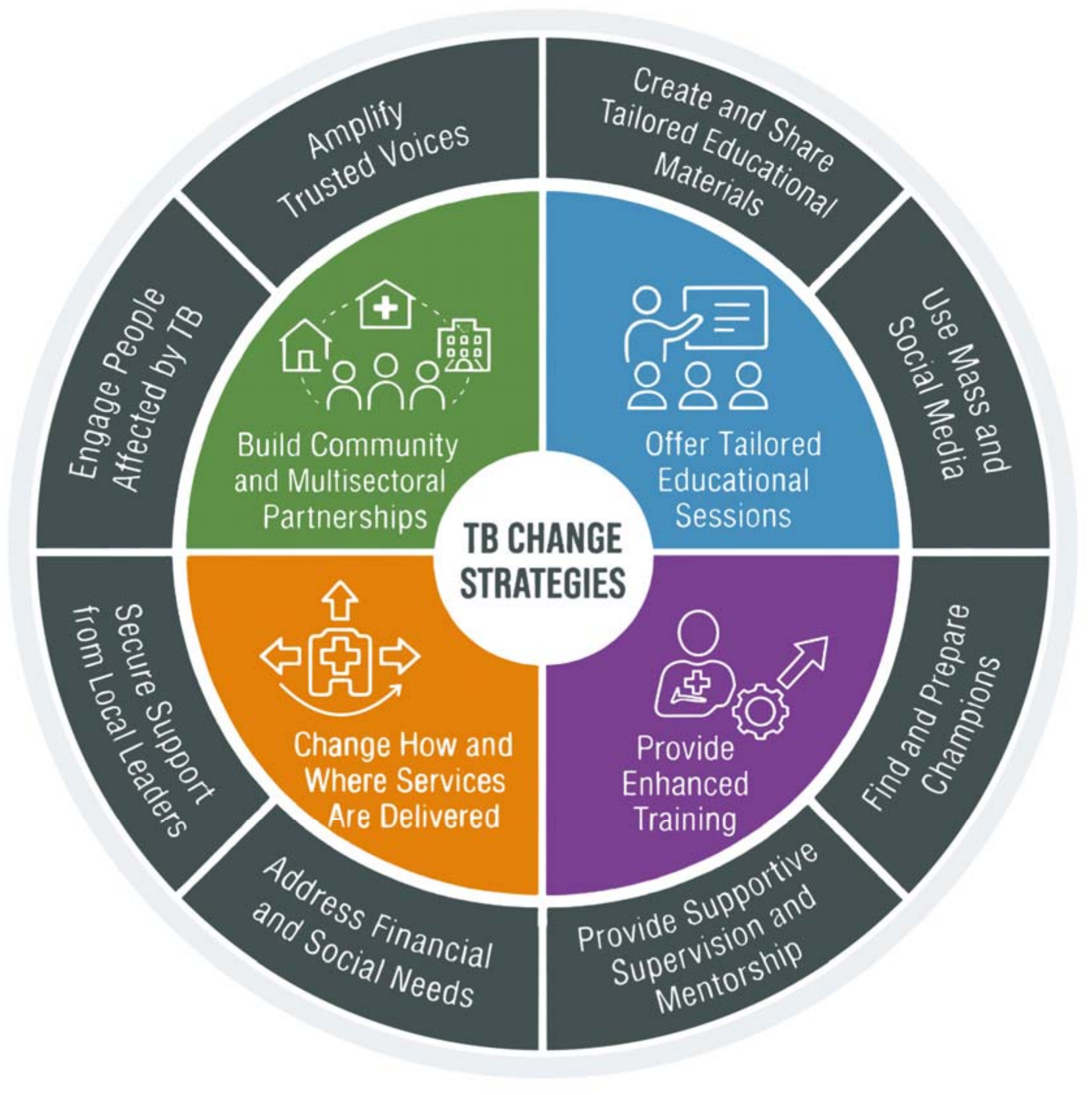
The 12 TB Change Strategies. The four Foundational Strategies (inner circle) together form the DASH-4-TB multicomponent strategy, recommended for all TB programs and activities; the eight Targeted Strategies (outer ring) can be added based on locally prioritized barriers and available resources.

Barrier mapping identified 81 of 468 (17.3%) strategy–barrier pairs across the 12 TB Change Strategies where a strategy had a potential direct (rather than indirect or implausible) effect on the barrier (**Additional files 7 and 8**). The four Foundational Strategies have the potential to directly modify 76.9% (30/39) of barriers to TB care, and the full set of 12 strategies could directly modify up to 92.3% (36/39). The barriers not directly addressed by any of the 12 strategies were social support (patient/community-level), drugs and supplies (systems-level), and financing and resource allocation (systems-level). Initial AI classifications agreed with human consensus-resolved final classifications on 83.3% (390/468) of the strategy–barrier pairs on the direct versus not-direct distinction.

## Discussion

This global multi-phase stakeholder engagement process identified and prioritized TB Change Strategies with the greatest perceived potential to improve TB care engagement and outcomes in high-burden settings with a focus on demand, access, and care-seeking for TB services. Stakeholders from across Africa and Asia rated all 30 evaluated strategies favorably against the APEASE criteria, suggesting they may be appropriate for addressing multilevel TB care barriers across diverse contexts, although affordability and practicability varied more, reflecting context-dependent implementation challenges. Within this broader set, stakeholder feedback across all phases informed the selection of 12 TB Change Strategies as highly promising for closing the largest gap in the TB care cascade globally: demand, access, and care-seeking.^1,2^ Notably, stakeholders reported that most of these strategies are already being implemented in some form, but with major challenges, including limited coverage, infrequent use, and poor sustainment. When considering how to improve TB prevention, diagnosis, and care outcomes, therefore, the question is not whether these Change Strategies are being used, but how to optimize their use and impact in regular practice.^29^ This distinction is important, as modeling indicates that realizing the population-level impact of effective TB interventions, both existing and future, depends on their delivery at sufficient scale, reach, and sustainment in routine practice.^23,30^

This study utilized a novel stakeholder-driven, multi-phase approach to prioritizing implementation strategies for improving TB outcomes in high burden, resource-limited settings, combining AI-assisted screening with community-centered and policy-level evaluation. The use of AI-simulated stakeholders in Phase 1, where a large language model was prompted to systematically evaluate candidate TB Change Strategies as 10 diverse TB stakeholder personas, enabled rapid initial screening of 84 strategies, deprioritizing more than 30 before investing valuable human stakeholder time and resources.^20,21^ AI-generated strategy-specific APEASE scores were reviewed by the study team and found to be plausible and internally consistent, and appeared broadly promising when compared with human stakeholder ratings. However, direct comparison and concordance assessment (i.e., kappa) were limited by differences in candidate sets (84 vs. 52 strategies) and rating criteria (APEASE vs. impact and feasibility only). Future research should explore whether AI-simulated consultation can further accelerate implementation science-informed approaches, including whether it improves the efficiency and focus of stakeholder consultation by prioritizing the most valuable areas for human input.

Our phased approach deliberately prioritized community voices, often underrepresented in implementation research, within a structured, criteria-based evaluation process. The Phase 3 regional workshops, co-led by community technical advisors, centered on the perspectives of TB survivors, community advocates, and frontline HCWs, capturing authentic insights grounded in lived experience and current care-delivery realities. This not only enabled meaningful evaluations of each TB Change Strategy’s potential but also provided insights into how strategies are operating (or not) in practice, which expert-led consultations may miss. Stakeholders described community engagement that was often tokenistic rather than meaningfully resourced, partnerships formed without clear roles or mechanisms for community input to influence decisions, and community volunteers and TB champions inadequately compensated. They also described HCW training delivered as ineffective one-time events without follow-up supervision, hierarchical systems that discourage frontline HCWs from providing honest feedback, and rigid interpretation of guidelines that limit local adaptation under constrained resources. Inadequate resources were consistently identified across phases as a key challenge to improving the consistency and scale of TB Change Strategies. Yet stakeholders also described a distinct problem: strategies are often poorly operationalized, with limited attention to local context and the specific needs of TB-affected communities and frontline HCWs. While researchers and implementers were also included in Phase 3, the subsequent deliberate engagement of regional and global policy and program stakeholders (Phase 4) complemented these community-centered findings with perspectives on limited coverage, scale, and sustainment. Policy stakeholders also identified what would help improve operationalization of TB Change Strategies: practical guidance on the different ways strategies can be delivered given local barriers and available funding, dedicated funding, training and capacity building, evidence of cost-effectiveness, and improved stakeholder coordination.

Directly drawing on stakeholder feedback across all engagement phases, we designed DASH-4-TB as a bundled strategy, composed of four Foundational Strategies, that can be applied to any TB implementation effort, regardless of the specific tool, intervention, or care cascade step. Together with its operational guides, DASH-4-TB aims to address most of the barriers to TB care identified in this work and the challenges to operationalizing strategies described above. The titles and definitions of these strategies were deliberately chosen to encode quality dimensions rather than mere presence: ‘tailored’ educational sessions rather than generic ones, ‘enhanced’ training rather than baseline instruction only, and restructuring how and where services are delivered rather than simply adding sites. This framing directly speaks to the tension between whether strategies are used and how well they are put into practice. Together, these four Foundational Strategies can directly address 77% of the 39 TB care barriers spanning patient and community, HCW, and health system levels. This broad coverage supports applying DASH-4-TB to existing and new interventions and services alike, unless programs can confidently confirm either that important barriers at a given level are already well addressed, or that these strategies are already being delivered effectively and sustainably.

Eight additional Targeted Strategies can be layered on based on local barrier assessments and available resources, expanding potential direct coverage to 92% of the 39 TB care barriers. Depending on how they are applied, some can act on barriers the Foundational Strategies already address but through a different mechanism of action,^24^ while others can address barriers the Foundational Strategies cannot directly act upon. Depending on the scope of implementation, not every Targeted Strategy may be applicable or needed (e.g., Use Mass and Social Media for a targeted intervention or quality improvement initiative), and some may require resources not currently available (e.g., Addressing Financial and Social Needs). Where there is demonstrated need, more resource-intensive strategies may represent longer-term priorities and investments for TB programs.

Traditional approaches to implementation strategy selection and design require formative assessments and technical knowledge of determinant frameworks, such as the ability to navigate over 70 ERIC strategies or 90 behavior change techniques (potentially with unclear applicability to resource-constrained TB programs).^5,8,11,15^ This process is time-consuming and often inaccessible to TB program managers, implementers, advocates, and policymakers. By contrast, DASH-4-TB, a foundational multicomponent strategy that can address multilevel barriers prevalent across diverse contexts, brings the potential impact of evidence-based implementation strategies within closer reach. Local assessment of TB challenges and needs remains crucial, not to determine whether these foundational strategies are needed, but to guide how best to tailor the DASH-4-TB Strategy, including each Foundational Strategy, and to assess the need for additional context-specific, Targeted Strategies. To support this, we developed the Change TB Tool (tbdash.ucsf.edu), which guides TB programs, affected communities, and advocates, ideally working together, to assess barriers at a given step of the TB care cascade, prioritize them by harm and modifiability, and identify the TB Change Strategies that can directly address them. Each strategy is accompanied by an operational guide, grounded in a scoping review of more than 750 TB implementation studies (manuscript in preparation) and refined through feedback from people affected by TB, frontline HCWs, implementation and technical experts, national TB program managers, and global TB partners. Each guide explains why typical approaches fall short and sets out a menu of design and delivery options (who delivers the strategy, what it involves, where and how it is delivered, and how much), along with key considerations, an implementation checklist, and supporting resources. These components are intended to meet stakeholder-identified needs for practical, detailed, and accessible guidance that translates evidence-based implementation strategies into action across different operational contexts to improve TB outcomes.

This study has several limitations. Our multi-phase approach prioritized depth over breadth of engagement, and while we meaningfully engaged diverse stakeholder groups with broad geographic and role representation, the total number of participants in each phase was modest. Despite concerted efforts, national TB program managers were underrepresented, but were subsequently engaged as part of operational guidance and digital tool refinement. Additionally, we used AI-assisted approaches at two points in this work: as simulated stakeholders for early-stage strategy screening and prioritization, and as initial classifiers for the strategy–barrier mapping underlying the digital tool. Both approaches showed good concordance with human reviewer input and offer promising efficiencies for implementation science methods. However, AI approaches remain limited in their ability to reflect the judgment, lived experience, and contextual expertise essential to strategy prioritization and barrier–strategy mapping, and cannot substitute for the ongoing engagement of affected communities, implementation scientists, and other key stakeholders whose input remained central throughout this work.^31^ Finally, while the Foundational Strategies comprising DASH-4-TB and the additional Targeted Strategies are theory-, evidence-, and stakeholder-informed, they require formal evaluation of implementation and effectiveness outcomes across diverse epidemiological and resource contexts.

Effective interventions exist across the TB care cascade, with more on the horizon, but all require appropriate and sustainable implementation strategies to increase their reach, uptake, and impact in high-burden, resource-limited settings. Our multi-phase approach, combining AI-assisted screening with diverse stakeholder engagement, identified, prioritized, and refined 12 TB Change Strategies, including the foundational DASH-4-TB Strategy, that hold the greatest promise to improve demand, access, and care-seeking, but are applicable across the full TB care cascade. These strategies should be applied and evaluated across diverse settings as part of future TB implementation efforts and research to translate proven interventions into measurable impact.

## Supporting information

Additional file 2. AI-simulated stakeholder consultation prompt.

Additional file 3. TB Change Strategy Prioritization Survey

Additional file 4. APEASE Criteria: Workshop Reference Guide

Additional file 5. GRIPP2 long form (GRIPP2-LF) reporting checklist

Additional file 6. Thematic analysis of regional stakeholder feedback (Phase 3)

Additional file 7. TB barriers each TB change strategy can directly modify

Additional file 8. Description of the direct mechanism by which a TB Change Strategy can modify a given barrier.

## Supplementary Information

**Additional file 1. Supplementary tables (Tables S1 to S10).**

**Additional file 2. AI-simulated stakeholder consultation prompt.**

**Additional file 3. TB Change Strategy Prioritization Survey.**

**Additional file 4. APEASE Criteria: Workshop Reference Guide.**

**Additional file 5. GRIPP2 long form reporting checklist.**

**Additional file 6. Thematic analysis of regional stakeholder feedback (Phase 3)**

**Additional file 7. TB barriers each TB change strategy can directly modify**

**Additional file 8. Description of the direct mechanism by which a TB Change Strategy can modify a given barrier.**

## Declarations

### Ethics approval and consent to participate

This study was reviewed by the University of California, San Francisco Institutional Review Board and determined not to meet the threshold for human subjects research (#26-45819). Workshop participants were informed of the purpose of the activities and that their anonymized feedback would be used to inform this work; participation was voluntary.

### Consent for publication

Not applicable.

### Availability of data and materials

The data supporting the findings of this study are included in this article and its additional files.

### Author contributions

ADK and PBS conceived and designed the study. ADK, KS, PBS, NK, MK, MN, and KA designed and facilitated the regional stakeholder workshops. KS, NK, MK, MN, KA, TS, EL, and PBS led stakeholder engagement, while MB and KS coordinated stakeholder engagement activities. ADK designed the AI prompts with input from KS and PBS. ADK conducted the analyses. ADK, KS, and PBS drafted the initial manuscript. All authors contributed to data interpretation, critically reviewed and revised the manuscript, and approved the final version.

## Data Availability

All data produced in the present work are contained in the manuscript

## Acknowledgements

We thank UC TRAC TB Community Advisory Board members, Community Technical Advisors and our stakeholder participants who made crucial contributions to this work by sharing their expertise and lived experience.

