## Additional file 1. Supplementary tables (Tables S1 to S10) for "Prioritizing Implementation Strategies to Improve TB Demand, Access, and Care-seeking in High-Burden Settings: A Multi-Phase Approach Combining AI-Simulated Consultation with Global Stakeholder Engagement"

**Table S1. Overview of all candidate TB Change Strategies and Phase 1 and 2 Results for prioritization**

| **TB Change Strategy** | **Source** |  | **Phase 1** | | **Phase 2** | | | | | |
| --- | --- | --- | --- | --- | --- | --- | --- | --- | --- | --- |
|  |  | **AI Mean APEASE Score** | **Ranking**  **Criteria Met*** | **Status** | **CAB Mean Impact Score** | **CAB Mean Feasibility Score** | **CAB Mean Priority Score** | **Tier** | **Status** | **Notes** |
| **Access new funding** | ERIC | 1.28 | - | Excluded | - | - | - | - | - | - |
| **Action planning** | StrategEease (BCT) | 1.98 | A, B, C | Retained | 3.33 | 3.11 | 3.22 | 2 | Retained | “Create action plans” |
| **Alter incentive/ allowance structures** | ERIC | 1.00 | - | Excluded | - | - | - | - | - | - |
| **Alter patient/ consumer fees** | ERIC | 1.42 | C | Retained | 3.33 | 3 | 3.17 | 3 | Retained & Broadened | “Adjust people’s costs.” Expanded to include vouchers/incentives, nutrition support and social protections. |
| **Assess for readiness and identify barriers and facilitators** | ERIC | 1.8 | C | Retained | 3.33 | 2.78 | 3.06 | 4 | Retained | “Assess readiness, obstacles, and strengths before implementation” |
| **Audit and provide feedback** | ERIC | 1.23 | - | Excluded | - | - | - | - | - | - |
| **Build a coalition** | ERIC | 1.55 | C | Retained | 3.22 | 3.11 | 3.17 | 3 | Retained | “Build partnerships with key stakeholders” |
| **Capture and share local knowledge** | ERIC | 1.77 | C | Retained | 3.33 | 2.89 | 3.11 | 4 | Retained | “Document and share lessons learned” |
| **Centralize technical assistance** | ERIC | 1.4 | - | Excluded | - | - | - | - | - | - |
| **Change accreditation or membership requirements** | ERIC | 1.22 | - | Excluded | - | - | - | - | - | - |
| **Change liability laws** | ERIC | 0.88 | - | Excluded | - | - | - | - | - | - |
| **Change physical structure and equipment** | ERIC | 1.3 | - | Excluded | - | - | - | - | - | - |
| **Change policies** | StrategEease (other) | 1.10 | - | Excluded | - | - | - | - | - | - |
| **Change record systems** | ERIC | 0.95 | - | Excluded | - | - | - | - | - | - |
| **Change service sites** | ERIC | 1.93 | B, C | Retained | 3.56 | 3.22 | 3.39 | 1 | Retained & Broadened | “Change service delivery sites.” Expanded to include how services are delivered, including integration. |
| **Conduct cyclical small tests of change** | ERIC | 1.67 | C | Retained | 3.22 | 2.67 | 2.95 | - | Excluded | - |
| **Conduct educational meetings** | ERIC | 1.58 | C | Retained | 3.11 | 3.44 | 3.28 | 3 | Merged | “Conduct educational sessions” |
| **Conduct educational outreach visits** | ERIC | 1.67 | C | Retained | 3.11 | 3.67 | 3.39 | 2 | Merged | “Conduct educational sessions” |
| **Conduct local consensus discussions** | ERIC | 1.53 | C | Retained | 3.67 | 3 | 3.34 | 2 | Retained | “Assess local TB challenges and needs” |
| **Conduct local needs assessment** | ERIC | 2 | A, B, C | Retained | 3.78 | 3.11 | 3.45 | 1 | Retained | “Build agreement through discussions” |
| **Conduct ongoing training** | ERIC | 2 | A, B, C | Retained | 3.44 | 2.78 | 3.11 | 4 | Merged | “Provide training” |
| **Create a learning collaborative** | ERIC | 1.83 | C | Retained | 3 | 2.67 | 2.84 | - | Excluded | - |
| **Create new clinical teams** | ERIC | 0.93 | - | Excluded | - | - | - | - | - | - |
| **Create or change credentialing and/or licensure standards** | ERIC | 1.00 | - | Excluded | - | - | - | - | - | - |
| **Credible source** | TB Review (BCT) | 2 | A, B, C | Retained | 3.44 | 3.67 | 3.56 | 1 | Retained | “Use trusted messengers” |
| **Develop a formal implementation blueprint** | ERIC | 1.78 | C | Retained | 3.44 | 3 | 3.22 | 3 | Retained | “Create a detailed implementation plan” |
| **Develop academic partnerships** | ERIC | 1 | - | Excluded | - | - | - | - | - | - |
| **Develop an implementation glossary** | ERIC | 1.50 | - | Excluded | - | - | - | - | - | - |
| **Develop and implement tools for quality monitoring** | ERIC | 1.75 | C | Retained | 3.44 | 3.67 | 3.56 | 2 | Retained | “Create systems to track quality and performance” |
| **Develop and organize quality monitoring systems** | ERIC | 1.75 | C | Retained | 3 | 2.78 | 2.89 | - | Excluded |  |
| **Develop disincentives** | ERIC | 0.37 | - | Excluded | - | - | - | - | - | - |
| **Develop educational materials** | ERIC | 2 | A, B, C | Retained | 3.67 | 3.22 | 3.45 | 1 | Merged | “Create and share educational materials” |
| **Develop resource sharing agreements** | ERIC | 1.5 | - | Excluded | - | - | - | - | - | - |
| **Distribute educational materials** | ERIC | 2 | A, B, C | Retained | 3.56 | 3.44 | 3.50 | 1 | Merged | “Create and share educational materials” |
| **Facilitate relay of clinical data to providers** | ERIC | 1.55 | - | Excluded | - | - | - | - | - | - |
| **Facilitation** | ERIC | 1.73 | C | Retained | 3.22 | 3 | 3.11 | 3 | Retained | “Provide hands on implementation support” |
| **Fund and contract for the clinical innovation** | ERIC | 1.38 | - | Excluded | - | - | - | - | - | - |
| **Goal setting** | StrategEease (BCT) | 2 | A, B, C | Retained | 3.11 | 2.78 | 2.95 | 4 | Strategic Exclusion | Goals typically predetermined by national/international targets. |
| **Identify and prepare champions** | ERIC | 1.90 | B, C | Retained | 3.56 | 3.11 | 3.34 | 1 | Retained | “Find and train champions” |
| **Identify early adopters** | ERIC | 1.72 |  | Retained | 3.33 | 3 | 3.17 | 3 | Retained | “Find early adopters” |
| **Increase demand** | ERIC | 1.73 | C | Retained | 3.44 | 3 | 3.22 | 3 | Strategic Exclusion | Focuses on market competition dynamics with limited applicability to public-sector TB programs. |
| **Inform local opinion leaders** | ERIC | 2 | A, B, C | Retained | 3.67 | 3.11 | 3.39 | 1 | Retained | “Engage local influential leaders” |
| **Integrating the topic into staff meetings** | StrategEease (other) | 1.50 | - | Excluded | - | - | - | - | - | - |
| **Intervene with patients/ consumers to enhance uptake and adherence** | ERIC | 2 | A, B, C | Retained | 3.67 | 3.44 | 3.56 | 1 | Merged | “Empower people with TB to be active participants” |
| **Involve executive boards** | ERIC | 0.83 | - | Excluded | - | - | - | - | - | - |
| **Involve patients/ consumers and family members** | ERIC | 2 | A, B, C | Retained | 3.56 | 3.33 | 3.45 | 1 | Merged | “Involve people affected by TB in planning, implementation, and feedback” |
| **Make billing easier** | ERIC | 1.17 | - | Excluded | - | - | - | - | - | - |
| **Make training dynamic** | ERIC | 2 | A, B, C | Retained | 3.11 | 2.89 | 3.00 | 4 | Merged | “Provide training” |
| **Mandate change** | ERIC | 0.83 | - | Excluded | - | - | - | - | - | - |
| **Mentorship** | StrategEease (other) | 2 | A, B, C | Retained | 3.22 | 2.78 | 3.00 | 4 | Merged | “Provide social support and mentorship” |
| **Model and simulate change** | ERIC | 1.73 | C | Retained | 3.11 | 2.56 | 2.84 | - |  |  |
| **Obtain and use patients/consumers and family feedback** | ERIC | 2 | A, B, C | Retained | 3.44 | 3.56 | 3.50 | 1 | Merged | “Involve people affected by TB in planning, implementation, and feedback” |
| **Obtain formal commitments** | ERIC | 1.72 | - | Excluded | - | - | - | - | - | - |
| **Offer incentives (primarily conditional)** | TB Review (BCT) | 1.38 | - | Excluded^#^ | - | - | - | - | - | - |
| **Organize clinician implementation team meetings** | ERIC | 1.73 | C | Retained | 3.22 | 2.67 | 2.95 | - | Excluded | - |
| **Place innovation on fee for service lists/formularies** | ERIC | 0.83 | - | Excluded | - | - | - | - | - | - |
| **Prepare patients/ consumers to be active participants** | ERIC | 2 | A, B, C | Retained | 3.67 | 3.22 | 3.45 | 1 | Merged | “Empower people with TB to be active participants” |
| **Problem solving** | StrategEease (BCT) | 2 | A, B, C | Retained | 3.56 | 3 | 3.28 | 1 | Retained | “Analyze and solve problems” |
| **Promote adaptability** | ERIC | 2 | A, B, C | Retained | 3.56 | 3 | 3.28 | 1 | Retained | “Support flexible implementation” |
| **Promote network weaving** | ERIC | 1.90 | B, C | Retained | 3.33 | 3 | 3.17 | 2 | Retained | “Strengthen connections between people and organizations” |
| **Prompts/cues** | StrategEease (BCT) | 2 | A, B, C | Retained | 3.44 | 3.22 | 3.33 | 2 | Merged | “Use prompts and reminders” |
| **Provide clinical supervision** | ERIC | 2 | A, B, C | Retained | 3.11 | 3.11 | 3.11 | 2 | Retained | “Support and guide healthcare workers” |
| **Provide local technical assistance** | ERIC | 1.60 | C | Retained | 3.33 | 2.78 | 3.06 | 4 | Strategic Exclusion | Mechanism captured by other included strategies (supervision, facilitation, training). Introduces sustainability and dependency concerns. |
| **Provide ongoing consultation** | ERIC | 1.73 | C | Retained | 3.22 | 2.67 | 2.95 | - | Excluded | - |
| **Purposely re-examine the implementation** | ERIC | 1.73 | C | Retained | 3.44 | 3.33 | 3.39 | 3 | Retained | “Regularly review and adjust implementation approaches” |
| **Recruit, designate, and train for leadership** | ERIC | 1.90 | B, C | Retained | 3.44 | 2.78 | 3.11 | 4 | Strategic Exclusion | Resource intensive with more indirect impact on demand/ access/care-seeking. |
| **Remind clinicians** | ERIC | 1.83 | C | Retained | 3.78 | 2.89 | 3.34 | 3 | Merged | “Use prompts and reminders” |
| **Revise professional roles** | ERIC | 1.38 | - | Excluded | - | - | - | - | - | - |
| **Self-monitoring of behavior** | StrategEease (BCT) | 1.48 | - | Excluded | - | - | - | - | - | - |
| **Shadow other experts** | ERIC | 1.90 | B, C | Retained | 3 | 2.67 | 2.84 | - | Excluded | - |
| **Social support** | StrategEease (BCT) | 1.90 | B, C | Retained | 3.33 | 3.22 | 3.28 | 2 | Merged | “Provide social support and mentorship” |
| **Stage implementation scale up** | ERIC | 1.72 | C | Retained | 3.78 | 3.56 | 3.67 | 2 | Retained | “Gradually expand from small pilots to broader rollout” |
| **Start a dissemination organization** | ERIC | 0.72 | - | Excluded | - | - | - | - | - | - |
| **Tailor strategies** | ERIC | 2 | A, B, C | Retained | 3.44 | 2.44 | 2.94 | 4 | Retained | “Tailor strategies based on local data” |
| **Use advisory boards and workgroups** | ERIC | 1.90 | B, C | Retained | 3.44 | 2.89 | 3.17 | 4 | Strategic Exclusion | Requires sustained infrastructure. May have less direct impact on demand/ access/ care-seeking. |
| **Use an implementation advisor** | ERIC | 1.72 | - | Excluded | - | - | - | - | - | - |
| **Use capitated payments** | ERIC | 0.38 | - | Excluded | - | - | - | - | - | - |
| **Use data experts** | ERIC | 1.72 | - | Excluded | - | - | - | - | - | - |
| **Use data warehousing techniques** | ERIC | 0.95 | - | Excluded | - | - | - | - | - | - |
| **Use mass media** | ERIC | 1.73 | C | Retained | 3.44 | 3.33 | 3.39 | 3 | Retained | “Use mass media” |
| **Use other payment schemes** | ERIC | 0.38 | - | Excluded | - | - | - | - | - | - |
| **Use train-the-trainer strategies** | ERIC | 2 | A, B, C | Retained | 3.56 | 3 | 3.28 | 1 | Merged | “Provide training” |
| **Visit other sites** | ERIC | 1.90 | B, C | Retained | 3 | 2.33 | 2.67 | - | Excluded | - |
| **Work with educational institutions** | ERIC | 1.50 | - | Excluded | - | - | - | - | - | - |

*****A = Top 20 overall, B = Top 10 for ≥1 stakeholder, C = Top 30 for ≥2 stakeholders, — = none met, † = retained by study team. #Later incorporated into broader strategy, “Address financial and social needs” (Phase 3)

**Table S2. TB Change Strategy prioritization criteria for Phase 3 based on the results of Phase 1 and 2 stakeholder evaluations**

| **Tier** | **Criteria** |
| --- | --- |
| **Tier 1: Strong alignment** | - AI stakeholder simulation mean APEASE score ≥1.9 (near-perfect/perfect score – corresponding to top 25 of 84) - AND TB CAB rating: one dimension (impact or feasibility) mean score ≥3.5/4 with other dimension mean score ≥3.0/4 |
| **Tier 2: Moderate alignment** | - AI stakeholder simulation mean APEASE score ≥1.9 - OR TB CAB rating: one dimension mean score ≥3.5/4 with other dimension mean score ≥3.0/4 (corresponding to at least ‘good impact’ or ‘feasible’ stakeholder rating) |
| **Tier 3: CAB Endorsed** | - TB CAB rating: both impact and feasibility mean scores ≥3.0/4 - (regardless of AI stakeholder score) |
| **Tier 4: High impact potential** | - AI stakeholder simulation mean APEASE score ≥1.9 AND TB CAB average of impact and feasibility scores ≥3.0/4 - OR strategies with TB CAB impact mean score ≥3.33/4 (indicating at least 3 of 9 CAB members rated highest possible impact) |

**Table S3. Rationale for inclusion or exclusion of each candidate TB Change Strategy in the final set prioritized for improving demand, access, and care-seeking (Phase 4).**

| **TB Change Strategy** | **Core**  **strategy** | **Rationale** |
| --- | --- | --- |
| **Adjust people’s costs** | Yes | Directly addresses health system and structural barriers to engagement and retention by reducing or eliminating financial constraints and out-of-pocket costs, a near-universal barrier to care-seeking and retention. |
| **Analyze and solve problems** | No | Enables problem-solving during implementation and could support patient/community and healthcare worker barriers, but operates through a more indirect mechanism, and for patients, primarily after they are already engaged in services, rather than shaping initial demand or care-seeking. |
| **Assess local TB challenges and needs** | No | Upstream, formative strategy that informs strategy selection and design but does not itself directly build demand, expand access, or promote care-seeking. |
| **Assess readiness, obstacles, and strengths before implementation** | No | Pre-implementation strategy that informs planning and identifies facilitators and barriers but does not itself directly build demand, expand access, or promote care-seeking. |
| **Build agreement through discussions** | No | Supports stakeholder alignment and consensus-building during planning but operates indirectly, facilitating implementation processes rather than directly building demand, expanding access, or promoting care-seeking. Other included stakeholder-engagement strategies (e.g., building partnerships, involving people affected by TB) act more directly on these outcomes. |
| **Build partnerships with key stakeholders** | Yes | Cross-cutting strategy that enables community involvement and multisectoral coordination that builds trust and expands access through partnerships. |
| **Change service delivery sites** | Yes | Directly expands access by relocating or adding TB service delivery points closer to where people live, work, or already seek care, and by reorganizing how services are delivered within existing facilities. |
| **Conduct educational sessions** | Yes | Directly addresses knowledge, awareness, and motivation barriers to care-seeking by providing tailored information, supporting both initial and sustained engagement. |
| **Create a detailed implementation plan** | No | Formative, pre-implementation strategy that establishes a roadmap for strategy rollout but does not itself directly build demand, expand access, or promote care-seeking. |
| **Create action plans** | No | Supports structured goal-setting and follow-through; direct effects occur later in the care cascade, after initial engagement, rather than on demand, access, or care-seeking. |
| **Create and share educational materials** | Yes | Directly addresses knowledge and awareness barriers by providing accessible, tailored materials that reinforce TB-related information, supporting both initial and sustained engagement. |
| **Create systems to track quality** | No | Supports ongoing quality improvement and monitoring but does not itself directly build demand, expand access, or promote care-seeking, operating indirectly by generating data that can inform adaptation of other strategies. |
| **Document and share lessons learned** | No | Supports organizational learning and dissemination of implementation experience but does not directly engage patients, communities, or healthcare workers, or build demand, expand access, or promote care-seeking. |
| **Empower people with TB to be active participants** | No | Directly addresses patient-level barriers to retention, but largely after accessing services rather than on initial demand, access, or care-seeking; distinct from "Involve people affected by TB," which shapes program design and implementation rather than individual adherence. |
| **Engage local influential leaders** | Yes | Directly addresses community-level trust and normative barriers by securing endorsement and support from individuals with existing positional authority, leveraging their standing to shift social norms and mobilize community support for TB services. |
| **Find and train champions** | Yes | Directly addresses awareness, motivation, and normative barriers by identifying and preparing individuals to actively promote and drive TB efforts within their settings, sustaining community and healthcare worker engagement over time. |
| **Find early adopters** | No | Identifies individuals or sites likely to embrace a strategy early, which can support scale-up, but has a more indirect and diffuse effect on demand, access, or care-seeking than other core strategies. |
| **Gradually expand from small pilots to broader rollout** | No | Supports staged implementation and scale-up but does not itself directly build demand, expand access, or promote care-seeking, operating as an implementation sequencing approach rather than a barrier-modifying strategy. |
| **Involve people affected by TB in planning and feedback** | Yes | Cross-cutting strategy that identifies the key needs and priorities of affected individuals, helping to design and deliver more patient-centered services. |
| **Provide training** | Yes | Directly builds healthcare worker capacity and competence, preparing healthcare workers to meet demand generated by other strategies. |
| **Provide hands on implementation support** | No | Supports healthcare workers and programs in applying strategies through direct, on-the-ground assistance, but operates indirectly by improving implementation quality rather than directly building demand, expanding access, or promoting care-seeking. |
| **Provide social support and mentorship** | No | Supports adherence and retention for patients, and continued capacity building for healthcare workers; narrower mechanism and more downstream than strategies acting earlier in the care cascade. |
| **Regularly review and adjust implementation approaches** | No | Supports iterative quality improvement by prompting periodic reassessment of implementation approaches, but does not itself directly build demand, expand access, or promote care-seeking. |
| **Strengthen connections between people and organizations** | No | Supports network-building between individuals and organizations but is less direct than building partnerships with key stakeholders, focusing largely on inner-setting relationships rather than the broader multisectoral coordination that supports demand, access, and care-seeking. |
| **Support and guide healthcare workers** | Yes | Builds and sustains healthcare worker capacity beyond training, preparing healthcare workers to meet demand generated by other strategies. |
| **Support flexible implementation** | No | Supports adaptation of strategies to local context and constraints but operates indirectly, improving implementation quality rather than directly building demand, expanding access, or promoting care-seeking. |
| **Tailor strategies based on local care** | No | Supports adaptation of strategies to local data and conditions, but functions as a cross-cutting principle applied within other strategies rather than a standalone strategy with its own direct mechanism for building demand, expanding access, or promoting care-seeking. |
| **Use mass media** | Yes | Directly addresses knowledge and awareness barriers by reaching large populations supporting care-seeking and normalization of TB services at scale. |
| **Use prompts and reminders** | No | Supports patient adherence and clinician practice, but narrower mechanisms and effects predominate later in the care cascade, after initial engagement. |
| **Use trusted messengers** | Yes | Directly addresses trust and motivational barriers to care engagement by using individuals with existing credibility to deliver TB messages and support. |

**Table S4. Overview of the 12 TB Change Strategies Prioritized for Increasing Demand for, Access to, and Care-seeking for TB services in high TB burden settings, evaluated by stakeholders in phase 4.** Note that strategy titles reflect what was shown to participants and differ from the final core TB Change Strategy titles.

| **Category** | **Strategies** |
| --- | --- |
| **Partner with communities and stakeholders** | - Build partnerships with key stakeholders - Involve people affected by TB |
| **Build community knowledge, awareness, and trust** | - Conduct educational sessions - Use mass media - Create and share educational materials - Engage local influential leaders - Use trusted messengers - Find and train champions |
| **Strengthen healthcare worker capacity and support** | - Provide training - Support and guide healthcare workers |
| **Address practical and structural barriers to care** | - Change service delivery sites - Adjust people’s costs |

**Table S5. Barriers to TB prevention and care**

| **Barrier** | **Description** |
| --- | --- |
| **Patient and Community Level Barriers** | |
| **Cultural Beliefs** | People prefer traditional practices or religious healing or have different beliefs about what causes illness. These beliefs about health and healing can affect whether and when they seek care for TB. |
| **Distance to Care** | People live far from facilities, move often for work, or follow a nomadic lifestyle. This can make it difficult to reach TB services and stay engaged in care. These barriers reflect individual circumstances such as migration for work (like truckers or seasonal laborers), traditional nomadic mobility (like moving with animals), or simply living in a remote location. |
| **Fear and Concerns** | People have fears and concerns about receiving a TB diagnosis, treatment, and/or healthcare experiences. These fears can make it hard to seek care, accept testing or prevention, or stay on treatment. Common fears and concerns include receiving a TB or HIV diagnosis, medication side effects, pill burden or length of treatment, safety at healthcare facilities, ability to return to normal functions, or interactions with healthcare workers, but do not include fears of judgment, rejection, or discrimination due to stigma. |
| **Financial Factors** | People cannot afford the direct costs of TB care, like transportation, medication, or official and “under-the-table” fees, or the indirect costs, like lost wages or extra childcare. These pressures make it harder to access care or complete treatment. This is about economic challenges rather than workplace policies or employer practices. |
| **Gender Factors** | People face extra challenges based on gender roles and expectations. Women may need permission to seek care, manage housework or childcare duties, or feel unsafe traveling alone. Men may be less likely to seek care or be deprioritized in TB programs. These barriers, which come from gender roles and expectations, can make it harder to seek or stay in care. |
| **Knowledge** | People have limited or incorrect knowledge about TB – its symptoms, how it spreads, how to prevent it, and that it can be treated and cured. It also includes practical knowledge about TB services, like not knowing where to go for TB care, or that services are free. |
| **Legal Issues** | People face legal constraints that prevent or limit access to TB services due to undocumented immigration status, lack of work permits, fear of deportation or arrest, or insufficient knowledge of their legal rights and available protections. These legal vulnerabilities make it difficult to seek care, stay engaged in treatment, or access health insurance and social services. |
| **Social Support** | People lack emotional support, guidance, or help from family, friends, or peers. This lack of support can make it harder to seek or stay in TB care. |
| **Stigma** | People fear being judged, rejected, or treated differently by family, friends, colleagues, or community because of TB. This can make it harder to seek care or stay in treatment. It includes both what people worry might happen and what they’ve already experienced. |
| **Substance Use and Mental Health** | People struggle with alcohol or drug use, and/or with mental health conditions such as depression or anxiety. These challenges can affect all steps in the TB care cascade, including recognition of symptoms, care-seeking, and staying on treatment. |
| **Symptom Perception** | People think their symptoms are minor, getting better, or are not related to TB. This can lead to delays in seeking care or stopping treatment too soon. This is different from TB knowledge - it’s about how people interpret and respond to their symptoms. |
| **Trust in Healthcare** | People have low confidence in or distrust healthcare workers or facilities due to past negative experiences, or perceptions of poor provider competence or quality of care. This makes it harder for people to trust TB services and stay in care and is different from provider attitudes. |
| **Work Factors** | People have heavy job demands, employers that don’t allow time off, or fear of losing their jobs. These pressures can make it hard to seek or stay in care. This is different from financial constraints and is about time, work schedules, and workplace discrimination. |
| **Health Care Worker Level Barriers** | |
| **Attitudes** | Healthcare workers show stigmatizing, disrespectful, judgmental, discriminatory, or generally rude behavior toward people with TB and others seeking care. This barrier is about underlying negative attitudes and biases that affect care quality across the TB care cascade. While these attitudes may be expressed through communication, they are different from communication skills. |
| **Communication Skills** | Healthcare workers communicate poorly with people, such as not listening, giving little or no counseling, failing to explain risks or next steps, using difficult-to-understand language, or not speaking in a person’s preferred language. This affects the quality of care across the TB care cascade. It is about the clarity and effectiveness of communication, not about underlying attitudes or stigma. |
| **Knowledge** | Healthcare workers lack knowledge on TB symptoms, screening and diagnosis protocols, prevention and treatment regimens, monitoring guidelines, or basic skills for procedures like sputum collection. This can reduce the quality of TB services and can affect whether people are diagnosed, treated, and supported effectively. |
| **Motivation** | Healthcare workers do not have enough motivation to prioritize TB prevention, diagnosis, and care activities due to limited system-level incentives or recognition, including lack of career development opportunities and TB assignments being viewed negatively rather than as valued professional experience. This leads to reduced attention to TB services compared with other clinical duties and lowers the quality and consistency of TB care. This is different from workload constraints. |
| **Role Clarity** | Healthcare workers are uncertain about their responsibilities, face unclear workflows, or feel that new protocols are “not their job.” These issues affect coordination and delivery of care and are about unclear roles and responsibilities rather than knowledge or skills. |
| **Workload** | Healthcare workers face excessive workload demands, competing job responsibilities, and unrealistic performance expectations that prevent them from giving adequate time and attention to TB care. This affects the quality of care across the TB care cascade. It reflects pressures on individual providers rather than broader staffing decisions about workforce size, hours, or task distribution. |
| **Health Facility and System Level Barriers** | |
| **Alternative Protocols and Contingencies** | Health systems provide clinical guidelines and protocols without adequate guidance for working in resource-constrained settings, leaving healthcare workers without clear direction on acceptable alternatives when recommended tools, medications, or procedures are not available. This affects all steps of the care cascade. |
| **Care Environment** | The places where TB services are delivered do not have the infrastructure, equipment, or environment needed to deliver TB care that is appropriate and acceptable for people and healthcare workers. This reduces the quality and safety of TB services and can discourage people from seeking or staying in care. Examples include broken or missing diagnostic machines, lack of clean water or ventilation, or spaces that are too small, poorly maintained, unsafe, unwelcoming, or not appropriate for privacy, cultural, or gender needs. |
| **Care Transitions** | People are not consistently referred or supported when moving between different providers or phases of TB care because there are not strong processes or systems in place to connect them. This results in delays and loss to follow-up across the TB care cascade during transitions between hospitals and clinics, diagnostic and treatment centers, or public and private facilities. |
| **Commitment and Policy** | TB programs do not get the political commitment or policy support they need, with TB not treated as an urgent priority requiring immediate action. This leads to delays or lack of approval and adoption of new drugs, tools, and guidelines. This is often demonstrated by weak regulatory frameworks, inadequate program funding, and lack of national TB policy guidance or programmatic tools. |
| **Community Engagement** | Health systems lack formal mechanisms and adequate funding for meaningful community involvement in TB program design, decision-making, and governance. This reduces community ownership and responsiveness of TB programs. This includes government policies that limit community organization participation, inadequate support for community representatives to attend planning meetings, and failure to create systematic pathways for community input into TB service delivery and policy development. |
| **Cost of Care** | TB services have costs that people cannot afford, such as user fees or not being covered by insurance or financial protection programs. This makes it harder to access and complete TB care. Examples of user fees include charges for diagnostic tests (like chest X-rays or lab work), medications, or physician fees. This is different from individual-level financial constraints. |
| **Cross-Border and Regional Coordination** | Health systems lack coordination mechanisms to ensure resource availability and care continuity for people who move across national borders or within regions, including inadequate systems for sharing patient information, transferring care between countries, tracking treatment across borders, and coordinating TB policies and resources at regional levels. This affects migrants, mobile workers, and others who cross international boundaries during their TB care. |
| **Drugs and Supplies** | TB services have intermittent shortages of essential drugs and supplies. This reduces the quality and continuity of TB care and can prevent timely diagnosis, treatment, or prevention. Examples include stockouts of TB medications (both preventive and treatment), diagnostic supplies, laboratory reagents, and protective equipment for healthcare workers. |
| **Emergency Readiness** | Health systems are not ready to keep TB services running during pandemics, natural disasters, or other crises. This causes service disruptions, reduced access to care, and limited capacity to respond to sudden increases in demand because contingency plans and surge systems are weak or absent. |
| **Financing and Resource Allocation** | Health systems allocate resources and structure payment systems in ways that create barriers to coordinated TB care, including financing different levels of healthcare differently, payment structures that discourage appropriate referrals and timely disease notification, and resource allocation that does not align with program priorities. This leads to fragmented service delivery and reduced quality of care. |
| **Geographic Access** | Health facilities are located far from where people live, with limited service coverage in rural and remote communities and poor transportation options. These are systems-level barriers about how services are planned and distributed, not about where people live or their mobility. |
| **Health Records and Data** | Health systems do not have strong systems for documenting, storing, or sharing TB information. This makes it harder to track patients, monitor outcomes, and coordinate TB services. It includes poor record-keeping, weak surveillance and monitoring data, delays in accessing up-to-date information, and electronic health records that are limited or not connected across facilities. |
| **Holistic Prevention and Care** | Health systems design TB services that focus narrowly on diagnosing and treating TB as a disease without adequate attention to prevention, health promotion, social determinants of health, and whole-person primary care approaches, including failing to provide integrated support for nutrition, mental health, substance use, housing, income, legal aid, comorbidities, and post-TB wellbeing. This fragmented approach affects all steps of the care cascade and limits overall treatment success and patient wellbeing. |
| **Intervention and Tool Acceptability** | Health systems do not provide or prioritize TB interventions, treatment regimens, and diagnostic tools based on patient and community acceptability, leading to complex, burdensome, or culturally inappropriate approaches that reduce uptake and adherence despite clinical effectiveness. This affects all steps of the care cascade. Examples include lengthy treatment regimens with multiple daily medications and difficult side effects, diagnostic procedures that conflict with cultural practices, or lack of choice for different prevention tools. |
| **Multisectoral Coordination** | Health systems lack effective coordination mechanisms and operational resources to implement multisectoral engagement across government ministries (such as education, labor, housing, social services, and justice) and non-governmental stakeholders to comprehensively address TB risk, transmission, and treatment outcomes. This results in fragmented efforts to address the broader social, economic, and structural drivers of TB unaddressed by the health sector alone. |
| **Public-Private Coordination** | There is poor coordination between private providers and national TB programs. This reduces the quality of TB care through weak adherence to national guidelines and poor notification and reporting into national systems. Because many private facilities do not provide TB diagnostic or treatment services, patients can face delays in diagnosis and gaps in treatment. |
| **Service Hours and Schedules** | Health facilities have limited operating hours and appointments, long waiting times, and inflexible treatment or monitoring schedules that conflict with people’s work or household responsibilities. This makes it harder for people to access and stay in TB care and reflects when and how services are offered rather than the physical infrastructure, location, or distribution of facilities. |
| **Staffing** | There are not enough trained healthcare workers to provide TB services. This makes it harder to deliver consistent, high-quality TB care. Health systems often fail to plan for and retain staff, leading to uneven distribution, high turnover, and workers leaving for other opportunities or because of burnout. |
| **Supervision and Support** | Health systems do not provide healthcare workers with enough supervision or support from managers. This makes it harder to provide consistent, high-quality TB care because workers do not get regular feedback, encouragement, and checks on how care is being delivered. |
| **Training** | Health systems do not provide enough high-quality initial training, ongoing education and training, skill development opportunities, or standardized training materials for healthcare workers. This limits providers’ ability to deliver consistent, high-quality TB care. |

**Table S6. Results of AI-simulated stakeholder consultation evaluation of candidate TB Change Strategy according to each APEASE domain.** Scores ranged from 0 to 2, and results represent the mean score overall or for each APEASE domain across the 10 virtual stakeholder personas.

| **TB Change Strategy** | **Overall score** | **Affordability** | **Practicability** | **Effectiveness** | **Acceptability** | **Side-effects/ Safety** | **Equity** |
| --- | --- | --- | --- | --- | --- | --- | --- |
| **Access new funding** | 1.28 | 1.0 | 1.0 | 1.4 | 1.7 | 1.0 | 1.6 |
| **Action planning** | 1.98 | 1.9 | 2.0 | 2.0 | 2.0 | 2.0 | 2.0 |
| **Alter incentive/allowance structures** | 1.00 | 1.0 | 1.0 | 1.0 | 1.0 | 1.0 | 1.0 |
| **Alter patient/consumer fees** | 1.42 | 1.0 | 1.0 | 1.5 | 1.5 | 2.0 | 1.5 |
| **Assess for readiness and identify barriers and facilitators** | 1.80 | 1.9 | 1.9 | 2.0 | 2.0 | 2.0 | 1.0 |
| **Audit and provide feedback** | 1.23 | 0.7 | 1.0 | 1.6 | 1.1 | 2.0 | 1.0 |
| **Build a coalition** | 1.55 | 1.5 | 1.0 | 1.1 | 2.0 | 2.0 | 1.7 |
| **Capture and share local knowledge** | 1.77 | 2.0 | 2.0 | 1.0 | 2.0 | 2.0 | 1.6 |
| **Centralize technical assistance** | 1.40 | 1.0 | 1.0 | 1.4 | 2.0 | 2.0 | 1.0 |
| **Change accreditation or membership requirements** | 1.22 | 1.3 | 0.4 | 1.6 | 1.0 | 2.0 | 1.0 |
| **Change liability laws** | 0.88 | 1.0 | 0.0 | 1.0 | 0.3 | 2.0 | 1.0 |
| **Change physical structure and equipment** | 1.30 | 1.0 | 1.0 | 1.8 | 1.0 | 1.0 | 1.0 |
| **Change policies** | 1.10 | 1.0 | 1.0 | 1.2 | 1.0 | 1.0 | 1.4 |
| **Change record systems** | 0.95 | 0.5 | 1.0 | 1.2 | 1.0 | 1.0 | 0.0 |
| **Change service sites** | 1.93 | 2.0 | 1.9 | 2.0 | 2.0 | 1.8 | 1.9 |
| **Conduct cyclical small tests of change** | 1.67 | 1.0 | 2.0 | 2.0 | 2.0 | 2.0 | 1.0 |
| **Conduct educational meetings** | 1.58 | 1.0 | 2.0 | 1.5 | 2.0 | 2.0 | 1.0 |
| **Conduct educational outreach visits** | 1.67 | 1.0 | 2.0 | 2.0 | 2.0 | 2.0 | 1.0 |
| **Conduct local consensus discussions** | 1.53 | 1.5 | 1.0 | 1.2 | 2.0 | 2.0 | 1.5 |
| **Conduct local needs assessment** | 2 | 2.0 | 2.0 | 2.0 | 2.0 | 2.0 | 2.0 |
| **Conduct ongoing training** | 2 | 2.0 | 2.0 | 2.0 | 2.0 | 2.0 | 2.0 |
| **Create a learning collaborative** | 1.83 | 1.0 | 2.0 | 2.0 | 2.0 | 2.0 | 2.0 |
| **Create new clinical teams** | 0.93 | 0.3 | 0.3 | 2.0 | 1.0 | 1.0 | 1.0 |
| **Create or change credentialing and/or licensure standards** | 1.00 | 1.0 | 0.0 | 1.0 | 1.0 | 2.0 | 1.0 |
| **Credible source** | 2 | 2.0 | 2.0 | 2.0 | 2.0 | 2.0 | 2.0 |
| **Develop a formal implementation blueprint** | 1.78 | 1.7 | 2.0 | 2.0 | 2.0 | 2.0 | 1.0 |
| **Develop academic partnerships** | 1.00 | 1.0 | 1.0 | 1.0 | 1.0 | 1.0 | 1.0 |
| **Develop an implementation glossary** | 1.50 | 1.0 | 1.0 | 1.0 | 2.0 | 2.0 | 1.0 |
| **Develop and implement tools for quality monitoring** | 1.75 | 1.5 | 1.0 | 2.0 | 2.0 | 2.0 | 1.0 |
| **Develop and organize quality monitoring systems** | 1.75 | 1.5 | 1.0 | 2.0 | 2.0 | 2.0 | 1.0 |
| **Develop disincentives** | 0.37 | 0.2 | 0.0 | 1.0 | 0.0 | 1.0 | 0.0 |
| **Develop educational materials** | 2 | 2.0 | 2.0 | 2.0 | 2.0 | 2.0 | 2.0 |
| **Develop resource sharing agreements** | 1.5 | 1.0 | 1.0 | 1.0 | 2.0 | 2.0 | 1.0 |
| **Distribute educational materials** | 2 | 2.0 | 2.0 | 2.0 | 2.0 | 2.0 | 2.0 |
| **Facilitate relay of clinical data to providers** | 1.55 | 1.3 | 1.0 | 2.0 | 1.0 | 2.0 | 1.0 |
| **Facilitation** | 1.73 | 1.4 | 2.0 | 2.0 | 2.0 | 2.0 | 1.0 |
| **Fund and contract for the clinical innovation** | 1.38 | 1.3 | 1.0 | 2.0 | 1.0 | 1.0 | 2.0 |
| **Goal setting** | 2 | 2.0 | 2.0 | 2.0 | 2.0 | 2.0 | 2.0 |
| **Identify and prepare champions** | 1.9 | 1.4 | 2.0 | 2.0 | 2.0 | 2.0 | 2.0 |
| **Identify early adopters** | 1.72 | 1.3 | 1.0 | 2.0 | 2.0 | 2.0 | 2.0 |
| **Increase demand** | 1.73 | 1.7 | 1.7 | 2.0 | 2.0 | 1.0 | 2.0 |
| **Inform local opinion leaders** | 2 | 2.0 | 2.0 | 2.0 | 2.0 | 2.0 | 2.0 |
| **Integrating the topic into staff meetings** | 1.50 | 1.3 | 1.6 | 1.6 | 1.6 | 1.6 | 1.3 |
| **Intervene with patients/consumers to enhance uptake and adherence** | 2 | 2.0 | 2.0 | 2.0 | 2.0 | 2.0 | 2.0 |
| **Involve executive boards** | 0.83 | 1.0 | 0.0 | 1.0 | 1.0 | 1.0 | 1.0 |
| **Involve patients/consumers and family members** | 2 | 2.0 | 2.0 | 2.0 | 2.0 | 2.0 | 2.0 |
| **Make billing easier** | 1.17 | 1.0 | 1.0 | 1.0 | 1.0 | 2.0 | 1.0 |
| **Make training dynamic** | 2 | 2.0 | 2.0 | 2.0 | 2.0 | 2.0 | 2.0 |
| **Mandate change** | 0.83 | 1.0 | 0.0 | 1.0 | 1.0 | 1.0 | 1.0 |
| **Mentorship** | 2 | 2.0 | 2.0 | 2.0 | 2.0 | 2.0 | 2.0 |
| **Model and simulate change** | 1.73 | 1.4 | 2.0 | 2.0 | 2.0 | 2.0 | 1.0 |
| **Obtain and use patients/consumers and family feedback** | 2 | 2.0 | 2.0 | 2.0 | 2.0 | 2.0 | 2.0 |
| **Obtain formal commitments** | 1.72 | 1.3 | 1.0 | 2.0 | 2.0 | 2.0 | 1.0 |
| **Offer incentives (primarily conditional, with non-conditional variants)** | 1.38 | 1.0 | 1.6 | 2.0 | 1.1 | 1.1 | 1.5 |
| **Organize clinician implementation team meetings** | 1.73 | 1.4 | 2.0 | 2.0 | 2.0 | 2.0 | 1.0 |
| **Place innovation on fee for service lists/formularies** | 0.83 | 1.0 | 0.0 | 1.0 | 1.0 | 1.0 | 1.0 |
| **Prepare patients/consumers to be active participants** | 2 | 2.0 | 2.0 | 2.0 | 2.0 | 2.0 | 2.0 |
| **Problem solving** | 2 | 2.0 | 2.0 | 2.0 | 2.0 | 2.0 | 2.0 |
| **Promote adaptability** | 2 | 2.0 | 2.0 | 2.0 | 2.0 | 2.0 | 2.0 |
| **Promote network weaving** | 1.90 | 1.4 | 2.0 | 2.0 | 2.0 | 2.0 | 2.0 |
| **Prompts/cues** | 2 | 2.0 | 2.0 | 2.0 | 2.0 | 2.0 | 2.0 |
| **Provide clinical supervision** | 2 | 2.0 | 2.0 | 2.0 | 2.0 | 2.0 | 2.0 |
| **Provide local technical assistance** | 1.6 | 1.3 | 1.3 | 2.0 | 2.0 | 2.0 | 1.0 |
| **Provide ongoing consultation** | 1.73 | 1.4 | 2.0 | 2.0 | 2.0 | 2.0 | 1.0 |
| **Purposely re-examine the implementation** | 1.73 | 1.4 | 2.0 | 2.0 | 2.0 | 2.0 | 1.0 |
| **Recruit, designate, and train for leadership** | 1.90 | 1.4 | 2.0 | 2.0 | 2.0 | 2.0 | 2.0 |
| **Remind clinicians** | 1.83 | 2.0 | 2.0 | 1.0 | 2.0 | 2.0 | 2.0 |
| **Revise professional roles** | 1.38 | 1.3 | 1.0 | 2.0 | 1.0 | 2.0 | 1.0 |
| **Self-monitoring of behavior** | 1.48 | 1.4 | 1.4 | 1.4 | 1.3 | 2.0 | 1.4 |
| **Shadow other experts** | 1.90 | 1.4 | 2.0 | 2.0 | 2.0 | 2.0 | 2.0 |
| **Social support** | 1.90 | 1.7 | 1.7 | 2.0 | 2.0 | 2.0 | 2.0 |
| **Stage implementation scale up** | 1.72 | 1.3 | 1.0 | 2.0 | 2.0 | 2.0 | 2.0 |
| **Start a dissemination organization** | 0.72 | 0.3 | 0.0 | 1.0 | 1.0 | 1.0 | 1.0 |
| **Tailor strategies** | 2 | 2.0 | 2.0 | 2.0 | 2.0 | 2.0 | 2.0 |
| **Use advisory boards and workgroups** | 1.90 | 1.4 | 2.0 | 2.0 | 2.0 | 2.0 | 2.0 |
| **Use an implementation advisor** | 1.72 | 1.3 | 1.0 | 2.0 | 2.0 | 2.0 | 1.0 |
| **Use capitated payments** | 0.38 | 0.3 | 0.0 | 1.0 | 0.0 | 1.0 | 0.0 |
| **Use data experts** | 1.72 | 1.3 | 1.0 | 2.0 | 2.0 | 2.0 | 1.0 |
| **Use data warehousing techniques** | 0.95 | 0.6 | 0.6 | 1.5 | 1.0 | 1.0 | 0.0 |
| **Use mass media** | 1.73 | 1.7 | 1.7 | 2.0 | 2.0 | 1.0 | 2.0 |
| **Use other payment schemes** | 0.38 | 0.3 | 0.0 | 1.0 | 0.0 | 1.0 | 0.0 |
| **Use train-the-trainer strategies** | 2 | 2.0 | 2.0 | 2.0 | 2.0 | 2.0 | 2.0 |
| **Visit other sites** | 1.90 | 1.4 | 2.0 | 2.0 | 2.0 | 2.0 | 2.0 |
| **Work with educational institutions** | 1.50 | 1.0 | 1.0 | 1.0 | 2.0 | 2.0 | 2.0 |

**Table S7. Characteristics of regional workshop participants who completed assessments of candidate TB Change Strategies (Phase 3)**

|  | **Overall (n=58)** | **Asia Workshop (n=28)** | **Africa Workshop (n=30)** |
| --- | --- | --- | --- |
| **Countries represented**^†^ | 24 | 10 | 14 |
| **Age group** |  |  |  |
| <34 years | 14 (24) | 6 (21) | 8 (27) |
| 35-54 | 34 (59) | 16 (57) | 18 (60) |
| 55+ | 10 (17) | 6 (21) | 4 (13) |
| **Sex^^^** |  |  |  |
| Female | 33 (58) | 14 (52) | 19 (63) |
| Male | 24 (42) | 13 (48) | 11 (37) |
| **TB survivor** |  |  |  |
| Yes | 14 (24) | 8 (29) | 6 (20) |
| No | 44 (76) | 20 (71) | 24 (80) |
| **Primary role** |  |  |  |
| Community Representative | 17 (29) | 7 (25) | 10 (33) |
| Frontline healthcare worker | 20 (35) | 12 (43) | 8 (27) |
| Policy/Decision Maker | 12 (21) | 6 (21) | 6 (20) |
| Researcher | 7 (12) | 3 (11) | 4 (13) |
| Other | 2 (3) | 0 | 2 (7) |
| **Years of TB work experience^#^** |  |  |  |
| 0-3 | 11 (19) | 7 (25) | 4 (13) |
| 4-10 | 16 (28) | 6 (21 | 10 (33) |
| 10-19 | 20 (34) | 9 (32) | 11 (37) |
| 20+ | 11 (19) | 6 (21) | 5 (17) |
| **Primary setting** |  |  |  |
| Urban | 20 (34) | 10 (36) | 10 (33) |
| Rural | 2 (3) | 0 | 2 (7) |
| Both | 36 (62) | 18 (64) | 18 (60) |
| **Involved in national TB decision making^^^** |  |  |  |
| Yes | 27 (50) | 14 (56) | 13 (45) |
| No | 27 (50) | 11 (44) | 16 (55) |

^†^Countries represented by participants were: Bangladesh, Cambodia, India, Indonesia, Myanmar, Nepal, Philippines, Sri Lanka, Thailand, Vietnam; Botswana, Cote D’Ivoire, Ethiopia, Ghana, Kenya, Lesotho, Liberia, Malawi, Nigeria, Rwanda, South Africa, Uganda, Zambia, Zimbabwe

^#^Includes both paid and volunteer work.

^^^1 person preferred not to report their sex; 4 people preferred not to report if they were involved in national TB decision making.

**Table S8a. Results of the Asia regional workshop evaluation of the 30 candidate TB Change Strategies according to each APEASE domain.** Scores ranged from 1 to 4 (4 being the most favorable), and results represent the mean score overall or for each APEASE domain across the 28 in-person and virtual stakeholders.

| **TB Change Strategy** | **Overall score** | **Affordability** | **Practicability** | **Effectiveness** | **Acceptability** | **Safety** | **Equity** |
| --- | --- | --- | --- | --- | --- | --- | --- |
| **Address financial and social needs** | 3.39 | 2.89 | 2.96 | 3.64 | 3.68 | 3.50 | 3.68 |
| **Analyze and solve problems** | 3.50 | 3.29 | 3.14 | 3.68 | 3.64 | 3.64 | 3.61 |
| **Assess local TB challenges and needs** | 3.64 | 3.18 | 3.43 | 3.89 | 3.82 | 3.71 | 3.79 |
| **Assess readiness, obstacles, and strengths before implementation** | 3.75 | 3.46 | 3.54 | 3.89 | 3.86 | 3.89 | 3.86 |
| **Build agreement through discussions** | 3.60 | 3.32 | 3.46 | 3.68 | 3.61 | 3.75 | 3.79 |
| **Build partnerships with key stakeholders** | 3.65 | 3.36 | 3.39 | 3.75 | 3.86 | 3.79 | 3.79 |
| **Change service delivery sites** | 3.50 | 3.00 | 3.21 | 3.82 | 3.61 | 3.57 | 3.79 |
| **Conduct educational sessions** | 3.53 | 3.25 | 3.21 | 3.71 | 3.79 | 3.68 | 3.54 |
| **Create a detailed implementation plan** | 3.80 | 3.57 | 3.57 | 3.93 | 3.93 | 3.89 | 3.89 |
| **Create action plans** | 3.55 | 3.21 | 3.32 | 3.64 | 3.68 | 3.68 | 3.75 |
| **Create and share educational materials** | 3.61 | 3.39 | 3.54 | 3.57 | 3.96 | 3.71 | 3.50 |
| **Create systems to track quality** | 3.53 | 2.96 | 3.14 | 3.82 | 3.68 | 3.75 | 3.82 |
| **Document and share lessons learned** | 3.73 | 3.43 | 3.61 | 3.82 | 3.86 | 3.79 | 3.89 |
| **Empower people with TB to be active participants** | 3.59 | 3.11 | 3.43 | 3.82 | 3.75 | 3.68 | 3.75 |
| **Engage local influential leaders** | 3.60 | 3.29 | 3.61 | 3.61 | 3.86 | 3.68 | 3.57 |
| **Find and train champions** | 3.61 | 3.18 | 3.46 | 3.79 | 3.82 | 3.61 | 3.82 |
| **Find early adopters** | 3.40 | 3.11 | 3.32 | 3.71 | 3.39 | 3.39 | 3.50 |
| **Gradually expand from small pilots to broader rollout** | 3.70 | 3.39 | 3.54 | 3.82 | 3.79 | 3.86 | 3.79 |
| **Involve people affected by TB in planning and feedback** | 3.49 | 3.18 | 3.25 | 3.68 | 3.61 | 3.57 | 3.68 |
| **Provide training** | 3.67 | 3.07 | 3.54 | 3.93 | 3.93 | 3.75 | 3.79 |
| **Provide hands on implementation support** | 3.70 | 3.18 | 3.57 | 3.86 | 3.93 | 3.82 | 3.82 |
| **Provide social support and mentorship** | 3.56 | 3.11 | 3.32 | 3.71 | 3.79 | 3.71 | 3.71 |
| **Regularly review and adjust implementation approaches** | 3.79 | 3.46 | 3.71 | 3.96 | 3.82 | 3.86 | 3.93 |
| **Strengthen connections between people and organizations** | 3.65 | 3.32 | 3.39 | 3.82 | 3.75 | 3.75 | 3.86 |
| **Support and guide healthcare workers** | 3.73 | 3.39 | 3.50 | 3.89 | 3.93 | 3.86 | 3.82 |
| **Support flexible implementation** | 3.76 | 3.64 | 3.61 | 3.86 | 3.86 | 3.75 | 3.86 |
| **Tailor strategies based on local care** | 3.63 | 3.18 | 3.36 | 3.82 | 3.82 | 3.75 | 3.82 |
| **Use mass media** | 3.52 | 2.75 | 3.43 | 3.68 | 3.86 | 3.79 | 3.64 |
| **Use prompts and reminders** | 3.51 | 3.18 | 3.32 | 3.71 | 3.68 | 3.57 | 3.57 |
| **Use trusted messengers** | 3.59 | 3.29 | 3.64 | 3.75 | 3.89 | 3.46 | 3.50 |

**Table S8b. Results of the Africa regional workshop evaluation of the 30 candidate TB Change Strategies according to each APEASE domain.** Scores ranged from 1 to 4 (4 being the most favorable), and results represent the mean score overall or for each APEASE domain across the 30 in-person and virtual stakeholders.

| **TB Change Strategy** | **Overall score** | **Affordability** | **Practicability** | **Effectiveness** | **Acceptability** | **Safety** | **Equity** |
| --- | --- | --- | --- | --- | --- | --- | --- |
| **Address financial and social needs** | 3.51 | 2.93 | 3.10 | 3.77 | 3.83 | 3.73 | 3.70 |
| **Analyze and solve problems** | 3.62 | 3.30 | 3.50 | 3.60 | 3.70 | 3.93 | 3.70 |
| **Assess local TB challenges and needs** | 3.76 | 3.50 | 3.70 | 3.77 | 3.90 | 3.93 | 3.77 |
| **Assess readiness, obstacles, and strengths before implementation** | 3.73 | 3.37 | 3.50 | 3.80 | 3.87 | 4.00 | 3.87 |
| **Build agreement through discussions** | 3.76 | 3.60 | 3.63 | 3.77 | 3.83 | 3.90 | 3.83 |
| **Build partnerships with key stakeholders** | 3.78 | 3.53 | 3.63 | 3.83 | 3.90 | 3.83 | 3.97 |
| **Change service delivery sites** | 3.58 | 3.13 | 3.07 | 3.93 | 3.80 | 3.63 | 3.90 |
| **Conduct educational sessions** | 3.70 | 3.20 | 3.60 | 3.70 | 3.97 | 3.93 | 3.80 |
| **Create a detailed implementation plan** | 3.78 | 3.67 | 3.70 | 3.77 | 3.83 | 3.93 | 3.77 |
| **Create action plans** | 3.67 | 3.53 | 3.57 | 3.57 | 3.77 | 3.83 | 3.73 |
| **Create and share educational materials** | 3.67 | 3.37 | 3.73 | 3.60 | 3.97 | 3.93 | 3.43 |
| **Create systems to track quality** | 3.71 | 3.33 | 3.53 | 3.73 | 3.83 | 3.93 | 3.90 |
| **Document and share lessons learned** | 3.72 | 3.47 | 3.60 | 3.73 | 3.80 | 3.87 | 3.83 |
| **Empower people with TB to be active participants** | 3.77 | 3.57 | 3.67 | 3.83 | 3.90 | 3.80 | 3.87 |
| **Engage local influential leaders** | 3.69 | 3.27 | 3.70 | 3.70 | 3.83 | 3.90 | 3.73 |
| **Find and train champions** | 3.72 | 3.23 | 3.67 | 3.83 | 3.90 | 3.80 | 3.87 |
| **Find early adopters** | 3.41 | 2.90 | 3.20 | 3.60 | 3.60 | 3.67 | 3.50 |
| **Gradually expand from small pilots to broader rollout** | 3.69 | 3.13 | 3.60 | 3.83 | 3.80 | 3.97 | 3.83 |
| **Involve people affected by TB in planning and feedback** | 3.74 | 3.40 | 3.60 | 3.90 | 3.87 | 3.77 | 3.90 |
| **Provide training** | 3.83 | 3.50 | 3.83 | 3.80 | 4.00 | 3.97 | 3.90 |
| **Provide hands on implementation support** | 3.67 | 3.30 | 3.57 | 3.73 | 3.83 | 3.83 | 3.73 |
| **Provide social support and mentorship** | 3.71 | 3.53 | 3.50 | 3.73 | 3.80 | 3.87 | 3.83 |
| **Regularly review and adjust implementation approaches** | 3.71 | 3.53 | 3.50 | 3.67 | 3.80 | 3.90 | 3.83 |
| **Strengthen connections between people and organizations** | 3.65 | 3.33 | 3.57 | 3.63 | 3.80 | 3.80 | 3.77 |
| **Support and guide healthcare workers** | 3.74 | 3.37 | 3.67 | 3.87 | 3.90 | 3.90 | 3.77 |
| **Support flexible implementation** | 3.65 | 3.33 | 3.50 | 3.73 | 3.63 | 3.83 | 3.87 |
| **Tailor strategies based on local care** | 3.72 | 3.37 | 3.47 | 3.77 | 3.90 | 4.00 | 3.83 |
| **Use mass media** | 3.69 | 3.03 | 3.73 | 3.83 | 3.97 | 3.83 | 3.77 |
| **Use prompts and reminders** | 3.59 | 3.13 | 3.57 | 3.73 | 3.70 | 3.70 | 3.73 |
| **Use trusted messengers** | 3.76 | 3.30 | 3.77 | 3.80 | 3.97 | 3.87 | 3.87 |

**Table S9. Global workshop participant characteristics (Phase 4)**

|  | **Overall (n=12)** |
| --- | --- |
| **Primary role** |  |
| National TB program manager | 2 (17) |
| Technical and implementation assistance provider | 6 (50) |
| Funder/donor | 1 (8) |
| Researcher/academic | 1 (8) |
| Other | 2 (17) |
| **Years of TB work experience^#^** |  |
| 0-5 | 0 |
| 6-10 | 1 (8) |
| 10+ | 11 (92) |
| **Setting of primary focus** |  |
| Country-specific | 2 (17) |
| Africa Region (AFRO) | 3 (25) |
| South-East Asia Region (SEARO) | 3 (25) |
| Western Pacific Region | 1 (8) |
| Global | 3 (25) |

^^^1 person preferred not to report their primary work setting focus

**Table S10. Results of global stakeholder evaluation of 12 core TB Change Strategies (Phase 4)**

| **Metric** | | **Involve people affected by TB** | **Build partnerships with key stakeholders** | **Use mass media** | **Create and share educational materials** | **Conduct educational sessions** | **Engage local influential leaders** |
| --- | --- | --- | --- | --- | --- | --- | --- |
| **Current Implementation** | Widely used | 4 (31%) | 6 (50%) | 2 (17%) | 5 (42%) | 2 (17%) | 1 (8%) |
|  | Some areas | 8 (62%) | 5 (42%) | 9 (75%) | 6 (50%) | 9 (75%) | 8 (67%) |
|  | Piloting | 1 (8%) | 0 | 0 | 0 | 0 | 1 (8%) |
|  | Not being used* | 0 | 1 (8) | 1 (8) | 1 (8) | 1 (8%) | 2 (17%) |
| **Top 3 main challenges with current implementation** | 1. | Insufficient scale/ coverage (11, 92%) | Poor stakeholder coordination (7, 64%) | Insufficient resources (8, 80%) | Insufficient resources (7, 64%) | Insufficient resources (8, 73%) | Insufficient scale/ coverage (9, 100%) |
|  | 2. | Used too infrequently/ inconsistently (6, 50%) | Insufficient scale/ coverage (6, 55%) | Lack of follow-up activities (6, 60%) | Lack of follow-up activities (7, 64%) | Lack of follow-up activities (8, 73%) | Used too infrequently/ inconsistently (5, 56%) |
|  | 3 | Insufficient resources (6, 50%) | Insufficient resources (6, 55%) | Insufficient coverage; used too infrequently; poor stakeholder coordination (5, 50%) | Insufficient scale/ coverage (5, 45%) | Insufficient scale/ coverage (6, 55%) | Insufficient resources (5, 56%) |
| **Potential impact if implemented better or more widely** | Substantial | 9 (75%) | 6 (50%) | 4 (33%) | 3 (27%) | 5 (42%) | 5 (45%) |
|  | Moderate | 2 (17%) | 5 (42%) | 6 (50%) | 6 (50%) | 5 (42%) | 5 (45%) |
|  | Little^#^ | 0 | 0 | 1 (8%) | 1 (9%) | 2 (17%) | 1 (9%) |
|  | Unsure | 1 (8%) | 1 (8%) | 1 (8%) | 1 (9%) | 0 | 0 |
| **Relative priority to improve implementation** | High | 6 (55%) | 9 (82%) | 3 (27%) | 3 (27%) | 5 (45%) | 3 (30%) |
|  | Medium | 4 (36%) | 2 (18%) | 5 (45%) | 5 (45%) | 5 (45%) | 4 (40%) |
|  | Low | 1 (9%) | 0 | 3 (27%) | 3 (27%) | 1 (9%) | 2 (20%) |
|  | Not a priority | 0 | 0 | 0 | 0 | 0 | 1 (10%) |
| **Top 3 most valuable resources for implementing more effectively** | 1. | Dedicated funding (7, 58%) | Practical guidance on different ways to implement (7, 58%) | Practical guidance on different ways to implement (7, 58%) | Dedicated funding (8, 67%) | Dedicated funding (9, 75%) | Practical guidance on different ways to implement (9, 82%) |
|  | 2. | Evidence on CE of different delivery approaches (6, 50%) | Evidence on CE of different delivery approaches (7, 58%) | Evidence on effectiveness of different delivery approaches (5, 42%) | Practical guidance on different way to implement (6, 50%) | Practical guidance on different way to implement (6, 50%) | Training and capacity building (6, 55%) |
|  | 3 | Practical guidance; training; better stakeholder coordination (5, 42%) | Detailed examples from other programs (5, 42%) | Evidence on CE of different delivery approaches (7, 42%) | Evidence on CE; training (6, 50%) | Evidence on CE; training (5, 42%) | Dedicated funding (5, 45%) |

Combines both never-used and previously used but stopped

^#^Combines little impact – already working well, AND little impact – previously tried and either limited effectiveness and/or couldn’t sustain, AND little impact – not suitable for this setting

Abbreviations: CE=cost-effectiveness

**Table S10 (continued). Results of global stakeholder evaluation of 12 core TB Change Strategies (Phase 4)**

| **Metric** | | **Use trusted messengers** | **Find and train champions** | **Provide training** | **Support and guide HCWs** | **Change service delivery sites** | **Adjust people’s costs** |
| --- | --- | --- | --- | --- | --- | --- | --- |
| **Current Implementation** | Widely used | 1 (9%) | 0 | 6 (55%) | 4 (36%) | 1 (9%) | 2 (22%) |
|  | Some areas | 9 (82%) | 7 (64%) | 5 (45%) | 7 (64%) | 9 (82%) | 5 (56%) |
|  | Piloting | 0 | 2 (18%) | 0 | 0 | 1 (9%) | 2 (22%) |
|  | Not being used* | 1 (9%) | 2 (18%) | 0 | 0 | 0 | 0 |
| **Top 3 main challenges with current implementation** | 1. | Insufficient resources (7, 70%) | Used too infrequently/ inconsistently (7, 78%) | Insufficient resources (10, 91%) | Insufficient resources (10, 91%) | Insufficient scale/ coverage (6, 60%) | Insufficient resources (8, 89%) |
|  | 2. | Lack of follow-up activities (6, 60%) | Insufficient resources (7, 78%) | Lack of follow-up activities (8, 73%) | Used too infrequently/ inconsistently (6, 55%) | Insufficient resources (6, 60%) | Insufficient scale/ coverage (5, 56%) |
|  | 3 | Used too infrequently/ inconsistently (5, 50%) | Insufficient coverage; lack of follow-up activities (5, 56%) | Insufficient coverage; used too infrequently (5, 45%) | Lack of follow-up activities (6, 55%) | Poor stakeholder coordination (6, 60%) | Used too infrequently/ inconsistently (5. 56%) |
| **Potential impact if implemented better or more widely** | Substantial | 4 (36%) | 4 (36%) | 8 (73%) | 7 (64%) | 7 (64%) | 7 (64%) |
|  | Moderate | 7 (64%) | 6 (55%) | 3 (27%) | 4 (36%) | 4 (36%) | 4 (36%) |
|  | Little^#^ | 0 | 1 (9%) | 0 | 0 | 0 | 0 |
|  | Unsure | 0 | 0 | 0 | 0 | 0 | 0 |
| **Relative priority to improve implementation of the strategy** | High | 3 (30%) | 4 (40%) | 6 (60%) | 4 (40%) | 7 (70%) | 7 (70%) |
|  | Medium | 4 (40%) | 3 (30%) | 4 (40%) | 6 (60%) | 3 (30%) | 3 (30%) |
|  | Low | 3 (30%) | 3 (30%) | 0 | 0 | 0 | 0 |
|  | Not a priority | 0 | 0 | 0 | 0 | 0 | 0 |
| **Top 3 most valuable resources for implementing more effectively** | 1. | Practical guidance on different ways to implement (6, 55%) | Dedicated funding (7, 64%) | Practical guidance on different ways to implement (6, 55%) | Dedicated funding (8, 73%) | Better stakeholder coordination (7, 64%) | Dedicated funding (7, 64%) |
|  | 2. | Training and capacity building (6, 55%) | Practical guidance on different ways to implement (6, 55%) | Dedicated funding (7, 64%) | Practical guidance on different ways to implement (6, 55%) | Practical guidance on different ways to implement (6, 55%) | Training and capacity building (7, 64%) |
|  | 3. | Dedicated funding (5, 45%) | Training and capacity building (6, 55%) | Technical assistance or mentorship (5, 45%) | Better stakeholder coordination (5, 45%) | Dedicated funding (5, 45%) | Better stakeholder coordination (5, 45%) |

*Combines “never used” and “previously used but stopped”

^#^Combines “little impact – already working well”, AND “little impact – previously tried and either limited effectiveness and/or couldn’t sustain”, AND “little impact – not suitable for this setting”

Abbreviations: CE=cost-effectiveness
