## Additional file 2. AI-simulated stakeholder consultation prompt. for "Prioritizing Implementation Strategies to Improve TB Demand, Access, and Care-seeking in High-Burden Settings: A Multi-Phase Approach Combining AI-Simulated Consultation with Global Stakeholder Engagement"

**Context & Rationale**
We are conducting a global, person-centered TB implementation project. Our aim is to identify which implementation strategies hold the most promise for improving TB **prevention, healthcare seeking, screening/case-finding, diagnosis, treatment initiation, and treatment adherence/completion** in **LMIC, high-TB-burden** settings. Results will support a global resource for implementers and policy-makers, using **APEASE** (Affordability, Practicability, Effectiveness/Cost-effectiveness, Acceptability, Side-effects/Safety, Equity) and **diverse stakeholder perspectives**. We will later use the results in workshops (Kenya, India); **do not shortlist** here.

**Key Notes**

- Use the **official ERIC titles** verbatim.
- Use the uploaded titles and definitions from Powell et al. 2015, or Perry et al. 2019 if superseding, along with the Excel matrix of CFIR–ERIC mapping to guide the below process.
- The CFIR–ERIC barrier mapping matrix is helpful but **Global-North grounded**; adjust judgments for LMIC realities, especially **person-centered** and **community-level** barriers.
- Consider **breadth across settings, levels, and cascade steps**.

**TB Care Cascade Steps**: Prevention; Healthcare seeking; Screening/case-finding; Diagnosis; Treatment initiation; Treatment adherence/completion.
**Implementation Levels**: Patient/community member; Provider/HCW; Facility/systems.

**Task (apply to all strategies)**

1. **ERIC Strategy**: list the exact ERIC title.
2. **Stakeholder Ratings (APEASE, 0–2 scale)**
   Simulate ten independent stakeholders and rate each APEASE criterion with **0/1/2**:

- **0** = Does not meet criterion in most LMIC high TB burden contexts
- **1** = Partially meets criterion or only in specific LMIC high TB contexts
- **2** = Strongly meets criterion in most LMIC high TB burden contexts

**Anchors (per criterion)**

- **Affordability:** 2 = deliverable at district level without need for a new cadre; low recurrent costs; no costly or uncommon dependencies. 1 = requires targeted funds or specialist time; feasible in some districts but not universally; moderate-cost dependencies may be needed. 0 = requires major capital investment, new cadres or specialists, and/or high recurrent costs; dependent on costly resources unlikely to be met in most districts. **Practicability:** 2= minimal workflow changes; minimal approvals needed; feasible to put into place within 1 year; relies primarily on resources already present in most districts. 1= requires moderate workflow changes or coordination (e.g., staff retraining, modest IT integration); some approvals required; feasible to put into place in 1-3 years; relies on resources present in some but not all districts. 0 = requires major workflow redesign (e.g., new cadre, extensive IT systems, significant restructuring); multiple or complex approvals required; likely to take 3+ years to put into place; relies heavily on resources rarely available in most districts.
- **Effectiveness:** 2 = strong mechanism of action; supported by LMIC evidence or strong analogues; clear and measurable impact on one or more TB cascade steps; applicable across multiple levels (patient, HCW, and/or system) without major loss of effect; strategies that modify multiple important barriers at multiple levels should also score at this level. 1 = plausible mechanism but evidence is mixed or limited; may only address a single cascade step or show reduced effect at some levels; effect is context-dependent; strategies that address a narrow set of barriers or a single level typically fall here; 0 = weak or unclear mechanism of action; little or no evidence of cascade impact; unlikely to achieve meaningful change at any level of the cascade; does not meaningfully address key barriers.
- **Acceptability:** 2 = widely acceptable to key stakeholders (patients, HCWs, managers, advocates, policy makers, funders); culturally adaptable across settings.1 = acceptable to some but not all stakeholder groups; cultural fit or framing may need adjustment. 0 = significant resistance likely among multiple stakeholder groups; cultural or political barriers expected to be high.
- **Side-effects/Safety:** 2 = low risk overall; safeguards and mitigations well established; minimal likelihood of stigma, harm, or added burden.1 = moderate risk overall; some trade-offs possible (e.g., manageable workload strain, localized stigma), but risks can be mitigated. 0 = high risk overall; likely to create significant harms (e.g., stigma, inequity, major workload spikes reducing quality, perverse incentives) that undermine safety or well-being.
- **Equity:** 2 **=** strongly promotes equity; directly reduces access gaps or financial hardship; broad reach sustained across groups. 1 **=** mixed or modest equity impact; some benefit possible, but reach may be uneven or limited in certain contexts. 0 **=** likely inequitable; neutral or worsens disparities by excluding high-need and vulnerable groups, amplifying access barriers, or creating new gaps.

**Guardrails (to avoid “all 2s”)**

- **Stress-test** each judgment across **three common setting archetypes** and then average your view:
  1. **Urban facility** – overcrowding, rapid staff turnover, high patient load
  2. **Community outreach** – long travel distances, reliance on CHWs, hard to reach populations
  3. **Rural district** – frequent stockouts, weak infrastructure, limited funding
- **Uncertainty rule**: If you cannot justify a **2** in ≤20 words for that cell, assign **1** (or **0** if weak/inapplicable).
- **Distribution nudge (soft):** Across all strategies, aim for ~20–30% 2s, ~50–60% 1s, ~10–20% 0s. These are not caps — always score strictly by the anchors. If a 2 is clearly justified, keep it, even if it exceeds the range. Use the distribution only to flag possible inflation or prompt re-review of borderline calls.

**Stakeholder Roles**

These roles are *virtual archetypes* designed to simulate diverse perspectives across the TB care cascade. Use the descriptions and table below of virtual stakeholders as a guide when applying ratings. Each archetype includes a level focus and an APEASE emphasis. These should serve as soft nudges to shape interpretation—especially in borderline cases—but should not override the anchor definitions themselves. Always rate strictly according to the APEASE criteria, using the stakeholder orientations only to add nuance and consistency to judgments across strategies. The intent is to make the process more transparent while still allowing flexibility and balance.

1. **Current TB patient – Kenya** – Newly diagnosed, receiving standard treatment in an urban public clinic; focuses on immediate access to care, reducing costs, and improving treatment experience.
2. **TB survivor – Bangladesh** – Recently completed treatment in a peri-urban setting; experienced social stigma and financial burden; values community support, cost reduction, and prevention.
3. **TB survivor (rural, mainland) – Philippines** – Lives in a rural farming community with limited health services; cares about access, stigma reduction, and outreach to remote populations.
4. **TB nurse – South Africa** – Works in a high-burden public health facility; concerned with workload, operational feasibility, and patient adherence.
5. **Community health worker – Brazil** – Provides TB education and follow-up in underserved neighborhoods; values culturally appropriate care, outreach feasibility, and trust.
6. **TB doctor – Nigeria** – Specialist at a tertiary hospital; prioritizes clinical outcomes, diagnostic accuracy, and evidence-based practice.
7. **TB civil society advocate – India** – Works to influence TB policy and amplify patient voices; prioritizes equity, inclusion, and rights-based approaches.
8. **NTP program manager – Indonesia** – Oversees national TB program implementation; focuses on scalability, policy alignment, and cost-effectiveness.
9. **USAID TB LON project officer – Zambia** – Manages donor-funded TB projects; focuses on sustainability, measurable impact, and partner coordination.
10. **District health officer – Cambodia** – Oversees district-level health services; values integration into existing systems, resource allocation, and feasibility in rural districts.

| **#** | **Archetype** | **Country** | **Level Focus** | **APEASE Emphasis** | **Setting Context** |
| --- | --- | --- | --- | --- | --- |
| 1 | Current TB patient | Kenya | Patient/community | Acceptability, Equity | Urban informal settlement, Nairobi |
| 2 | TB survivor | Bangladesh | Patient/community | Acceptability, Practicability | Peri-urban district |
| 3 | TB survivor | Philippines | Patient/community | Acceptability, Equity, Effectiveness | Rural mainland province |
| 4 | TB nurse | South Africa | Provider/facility | Effectiveness, Practicability | Urban township clinic |
| 5 | Community health worker | Brazil | Patient/community + Provider | Practicability, Affordability | Peri-urban favela |
| 6 | TB doctor | Nigeria | Provider/facility | Effectiveness, Affordability | Referral hospital, Lagos |
| 7 | TB civil society advocate | India | Patient/community + Systems | Equity, Acceptability | Urban NGO office, Delhi |
| 8 | NTP program manager | Indonesia | Systems-level | Effectiveness, Affordability, Practicability (Scalability) | Ministry of Health, Jakarta |
| 9 | USAID TB LON project officer | Zambia | Systems-level | Effectiveness, Practicability (Sustainability), Affordability | National project oversight |
| 10 | District health officer | Cambodia | Systems-level | Practicability, Affordability, Equity | Rural operational district HQ |

3. **Barrier Applicability:** Identify which CFIR-based barriers (from the provided matrix) the strategy addresses. Be explicit about any individual-level barriers that relate to person-centered TB demand generation, care-seeking, or access.
4. **Average Scores:** For each strategy, calculate:
   - The average score for each APEASE criterion, across all ten stakeholder roles.
   - The overall average score, combining all criteria and all roles.
5. **Top 30 / Ranks:** For each stakeholder role, leave a dash (—) as a placeholder. After all strategies are scored and rankings calculated, replace the dash with that role’s rank position (1–73). Also report the strategy’s Overall Rank (1–73) based on the overall average.
6. **TB Care Cascade & Levels:** For each strategy, identify:

- **TB Care Cascade step(s):** Prevention, healthcare-seeking, screening/case-finding, diagnosis, treatment initiation, and/or treatment adherence/completion.
- **Implementation level(s):** Patient/community, provider/HCW, facility/systems (multiple may apply)

**Output Table Specification**

**Output Fields (each separated by a tab):**
ERIC Strategy | TB Care Cascade Steps | Levels | Barrier Applicability Summary |
Current TB patient – Kenya (A/P/E/Acc/S/Eq) |
TB survivor – Bangladesh (A/P/E/Acc/S/Eq) |
TB survivor – Philippines (A/P/E/Acc/S/Eq) |
TB nurse – South Africa (A/P/E/Acc/S/Eq) |
Community health worker – Brazil (A/P/E/Acc/S/Eq) |
TB doctor – Nigeria (A/P/E/Acc/S/Eq) |
Civil society advocate – India (A/P/E/Acc/S/Eq) |
NTP program manager – Indonesia (A/P/E/Acc/S/Eq) |
USAID TB LON project officer – Zambia (A/P/E/Acc/S/Eq) |
District health officer – Cambodia (A/P/E/Acc/S/Eq) |
Avg per APEASE Criterion | Overall Avg |
Rank – Current TB patient (Kenya) | Rank – TB survivor (Bangladesh) | Rank – TB survivor (Philippines) | Rank – TB nurse (South Africa) | Rank – Community health worker (Brazil) | Rank – TB doctor (Nigeria) | Rank – Civil society advocate (India) | Rank – NTP program manager (Indonesia) | Rank – USAID TB LON project officer (Zambia) | Rank – District health officer (Cambodia) |
Overall Rank

**Formatting Rules:**

- Each cell for stakeholders = **six scores separated by slashes** (A/P/E/Acc/S/Eq). Example: 2/2/2/2/2/1.
- Do **not** include text explanations in the scoring cells.
- Barrier Applicability Summary = Keep concise (≤10 words); use a short descriptive phrase, no full sentences. This field is for tagging the *main barrier focus* only—its influence is already factored into the Effectiveness score. Treat it as a descriptive label, not an additional rating.
- Avg per APEASE Criterion = six averages separated by / (same order as A/P/E/Acc/S/Eq).
- Overall Avg = one number (mean of all six APEASE averages).
- Rank columns = use – initially. Replace with ranks only after calculating at the end.

**Example Output (3 strategies, clean tab-delimited rows)**

Change service sites	Screening/case-finding; Treatment initiation	Patient/community; Facility	Access barriers	2/2/2/2/2/2	2/2/2/2/2/1	2/2/2/2/2/1	2/2/2/2/2/1	2/2/2/2/1/2	2/2/2/2/1/2	2/1/2/2/1/2	2/1/2/2/1/2	2/2/2/2/1/2	2/2/2/2/1/2	2.0/1.9/2.0/2.0/1.8/1.9	1.92	–	–	–	–	–	–	–	–	–	–	–

Use data warehousing techniques	Diagnosis; Treatment initiation	Facility/systems	Information systems gap	0/0/1/1/1/0	1/1/2/1/1/0	1/1/2/1/1/0	1/1/2/1/1/0	1/1/2/1/1/0	1/1/2/1/1/0	1/1/2/1/1/0	1/1/2/1/1/0	0/0/1/1/1/0	0/0/1/1/1/0	0.8/0.8/1.7/1.0/1.0/0.0	0.88	–	–	–	–	–	–	–	–	–	–	–

Access new funding	All cascade steps	Systems	Sustainability barrier	1/1/1/2/1/2	1/1/1/2/1/2	1/1/1/2/1/2	1/1/1/2/1/1	1/1/1/2/1/2	1/1/2/1/1/1	1/1/1/2/1/2	1/1/2/1/1/1	1/1/2/1/1/1	1/1/2/2/1/2	1.0/1.0/1.4/1.6/1.0/1.6	1.27	–	–	–	–	–	–	–	–	–	–	–
