## Additional file 3. TB Change Strategy Prioritization Survey for "Prioritizing Implementation Strategies to Improve TB Demand, Access, and Care-seeking in High-Burden Settings: A Multi-Phase Approach Combining AI-Simulated Consultation with Global Stakeholder Engagement"

**About the TB Strategy Prioritization Survey**

We are working to improve tuberculosis (TB) care in communities around the world. As Community Advisory Board members and Community Technical Advisors, your insights are particularly valuable because you understand both the community needs and the practical realities of implementing TB interventions. Your input will help us:

- Choose the best strategies to overcome barriers to seeking and accessing TB services
- Focus on solutions that will work in real-world settings like yours

**Participation and Consent**

This survey should take about 90 minutes to complete. Your participation is entirely voluntary. Your individual responses will be kept confidential. Results will be shared in aggregate form only. For questions about this survey, please contact: [Research Data Analyst]. By continuing to the survey, you are giving your consent to participate.

**Survey Instructions**

Please follow these steps as you complete the survey:

1. **Read each strategy description carefully**
2. **Think about your own community and health system**, and consider how the strategy could improve:
   - TB services at one or more levels: Patient/Community, Healthcare Worker, System
   - One or more steps in the TB care cascade: Prevention, Care-seeking, Screening, Diagnosis, Treatment initiation, Treatment adherence
   - TB outcomes

**When we say “TB outcomes,” we mean:**

- People get and finish TB preventive therapy if they are at risk
- People with TB get diagnosed quickly and accurately
- People start treatment quickly, complete it, and are cured
- People avoid long-term symptoms or health problems from TB

**Rating the Strategies**

Now, please read each of the following strategies carefully and rate each one on **Feasibility** and **Impact**.

For each strategy, select the circle beneath the option that best matches your opinion.

| **Feasibility**  Thinking about your setting specifically, please tell us how practical it would be to carry out this strategy, meaning to take the key actions it requires, work with the right partners, and keep it going over time.  **Very feasible** – the main actions of this strategy could be carried out and sustained with available processes, approvals, and support.  **Feasible** – the strategy could be carried out with some additional support, partnerships, or moderate changes to current processes.  **Somewhat feasible** – the strategy could be carried out, but would need significant new support, partnerships, or changes to current processes.  **Not feasible** – would be very hard to do without big system or policy changes. | **Impact**  Thinking about your setting specifically, please tell us how much this strategy could improve TB outcomes if it were implemented well.  **Very strong impact** – would meaningfully improve TB outcomes across one or more cascade steps in most settings like yours.  **Good impact** – would improve TB outcomes for some steps or populations, but effects might be smaller or more targeted.  **Some impact** – could improve TB outcomes in limited ways or only under specific conditions.  **No or minimal impact** – unlikely to meaningfully improve TB outcomes in your setting. |
| --- | --- |

**Section 1: Training and Education**

|  | | | **Feasibility** | | | | **Impact** | | | |
| --- | --- | --- | --- | --- | --- | --- | --- | --- | --- | --- |
|  |  |  | Very Feasible | Feasible | Somewhat Feasible | Not Feasible | Very Strong Impact | Good Impact | Some Impact | No or minimal impact |
| **Conduct Educational Meetings** | **What this means:** Organize meetings to educate different groups (healthcare providers, community leaders, patients, families) and share knowledge about TB activities, guidelines, best practices, or new approaches. | **Barrier it addresses:** TB guidelines and best practices may exist, but without consistent efforts to educate healthcare providers, community leaders, patients, and families, awareness may remain low and use in daily practice will be inconsistent. | ○ | ○ | ○ | ○ | ○ | ○ | ○ | ○ |
| **Conduct Educational Outreach Visits** | **What this means:** Send trained staff to meet with healthcare providers, community workers, or other partners in their own settings to provide personalized education about TB activities and support behavior change. | **Barrier it addresses:** When healthcare providers and community workers don't get TB training brought directly to the settings in which they work, they may lack the information they need to properly care for people in their community. | ○ | ○ | ○ | ○ | ○ | ○ | ○ | ○ |
| **Conduct Ongoing Training** | **What this means:** Provide regular refresher training for healthcare workers to maintain skills, update knowledge, and adapt to new guidelines. | **Barrier it addresses:** Health workers may forget key practices or miss new updates if they only train once, leading to lower quality care over time. | ○ | ○ | ○ | ○ | ○ | ○ | ○ | ○ |
| **Develop Educational Materials** | **What this means:** Create easy-to-understand TB information for patients and communities using simple language, pictures, and local examples (like pamphlets, posters, or videos). | **Barrier it addresses:** Communities may lack clear, easy-to-understand information about TB, making it harder to recognize symptoms, seek testing, or stick with treatment. | ○ | ○ | ○ | ○ | ○ | ○ | ○ | ○ |
| **Distribute Educational Materials** | **What this means:** Make sure TB information (like pamphlets, posters, or videos) gets directly into the hands of patients, families, and community members where they live, work, and gather. | **Barrier it addresses:** Even if good TB information exists, many people may not see it or may only hear myths and misinformation instead. | ○ | ○ | ○ | ○ | ○ | ○ | ○ | ○ |
| **Use interactive and varied training methods** | **What this means:** Make TB training for healthcare workers more interesting and effective by using activities like role-playing, group work, and hands-on practice instead of just lectures. | **Barrier it addresses:** Traditional lecture-style training may be ineffective, leading to poor learning and skill retention among healthcare workers. | ○ | ○ | ○ | ○ | ○ | ○ | ○ | ○ |
| **Educate TB affected persons to be engaged in their care** | **What this means:** Help TB patients learn how to ask important questions, understand their options, and speak up for what they need during healthcare visits. | **Barrier it addresses:** Patients may feel powerless or confused during healthcare interactions, leading to poor communication and decision-making about TB services. | ○ | ○ | ○ | ○ | ○ | ○ | ○ | ○ |
| **Learn by observing experienced implementers** | **What this means:** Arrange for healthcare workers to spend time watching and learning from experienced providers who are already doing excellent TB work. | **Barrier it addresses:** Healthcare workers and organizations may lack knowledge about how to successfully implement TB activities because they haven't observed experienced implementers in action. | ○ | ○ | ○ | ○ | ○ | ○ | ○ | ○ |
| **Train local people to train others** | **What this means:** Train healthcare workers or community members so they can then teach others about TB activities, creating a chain of learning that spreads both knowledge and skills faster. | **Barrier it addresses:** There aren't enough TB experts to train everyone who needs knowledge and skills, creating bottlenecks in capacity development. | ○ | ○ | ○ | ○ | ○ | ○ | ○ | ○ |
| **Learn from visiting other sites** | **What this means:** Organize trips for healthcare teams to visit other places that have successfully implemented TB activities so they can see what works and get practical tips. | **Barrier it addresses:** Healthcare teams may lack knowledge about successful TB activity implementation because they haven't seen effective approaches demonstrated in real-world settings. | ○ | ○ | ○ | ○ | ○ | ○ | ○ | ○ |

**Section 2: Creating Support Systems and Relationships**

|  | | | **Feasibility** | | | | **Impact** | | | |
| --- | --- | --- | --- | --- | --- | --- | --- | --- | --- | --- |
|  |  |  | Very Feasible | Feasible | Somewhat Feasible | Not Feasible | Very Strong Impact | Good Impact | Some Impact | No or minimal impact |
| **Create partnerships with key partners** | **What this means:** Form a formal partnership of different community members, leaders, and organizations who commit to working together actively to support TB activities. | **Barrier it addresses:** TB activities often lack coordinated support from multiple organizations, making it harder to reach people and sustain efforts. | ○ | ○ | ○ | ○ | ○ | ○ | ○ | ○ |
| **Document and spread successful local practices** | **What this means:** Write down the practical lessons learned from TB clinics in different places and share these real-world tips with other sites facing similar challenges. | **Barrier it addresses:** Valuable local experience and problem-solving strategies may be lost when lessons learned are not documented and shared. | ○ | ○ | ○ | ○ | ○ | ○ | ○ | ○ |
| **Form groups for shared learning and improvement** | **What this means:** Bring together teams from different sites or organizations to share strategies, successes, and challenges in improving TB care. | **Barrier it addresses:** Health facilities often work in isolation, so good ideas don’t get shared and weaker sites can’t learn from stronger ones. | ○ | ○ | ○ | ○ | ○ | ○ | ○ | ○ |
| **Provide ongoing implementation support through relationships** | **What this means:** Assign trained helpers to work directly with healthcare teams to provide hands-on support, problem-solving help, and encouragement during TB activity startup. | **Barrier it addresses:** Healthcare teams often get stuck on implementation challenges and need guidance and support to work through problems. | ○ | ○ | ○ | ○ | ○ | ○ | ○ | ○ |
| **Find and train champions** | **What this means:** Find people who are excited about TB activities and help them become strong leaders and advocates who can encourage others to participate. | **Barrier it addresses:** TB activities may fail without enthusiastic local supporters who can encourage participation, overcome resistance, and keep momentum going. | ○ | ○ | ○ | ○ | ○ | ○ | ○ | ○ |
| **Hold regular implementation meetings for teams** | **What this means:** Set up regular meetings for healthcare workers and staff who are starting TB activities, giving them protected time to share experiences and support each other. | **Barrier it addresses:** Healthcare teams implementing TB activities may feel isolated and overwhelmed without regular opportunities to share challenges and learn from each other. | ○ | ○ | ○ | ○ | ○ | ○ | ○ | ○ |
| **Strengthen connections between organizations and people** | **What this means:** Help different groups, hospitals, and community organizations connect and work together better on TB activities. | **Barrier it addresses:** Organizations working in isolation miss opportunities to share resources, learn from each other, and coordinate efforts to address TB. | ○ | ○ | ○ | ○ | ○ | ○ | ○ | ○ |
| **Provide supervision to providers** | **What this means:** Provide healthcare providers with regular supervision to answer questions, give feedback, and help solve TB care problems. | **Barrier it addresses:** Healthcare providers may struggle with TB care but have no one to ask for help or guidance, leading to poor quality services. | ○ | ○ | ○ | ○ | ○ | ○ | ○ | ○ |
| **Create stakeholder groups to provide input and guidance** | **What this means:** Set up official groups with people from different organizations and communities who can give ongoing advice and help guide TB activities. | **Barrier it addresses:** If TB activities lack diverse input and expertise, this may lead to narrow solutions that miss important perspectives and needs. | ○ | ○ | ○ | ○ | ○ | ○ | ○ | ○ |
| **Provide mentorship** | **What this means:** Set up formal or informal mentoring relationships where experienced people (like seasoned healthcare providers, recovered TB patients, or experienced community members) provide guidance, skill sharing, emotional support, and empowerment to help others succeed with TB activities. | **Barrier it addresses:** New healthcare workers and community volunteers may feel overwhelmed and unsupported when starting TB work without experienced guidance. | ○ | ○ | ○ | ○ | ○ | ○ | ○ | ○ |
| **Provide social support** | **What this means:** Connect TB patients and healthcare workers with supportive networks of family, friends, peers, or support groups who can provide encouragement and practical help. | **Barrier it addresses:** TB patients and healthcare workers often feel isolated and overwhelmed without emotional support and help from others. | ○ | ○ | ○ | ○ | ○ | ○ | ○ | ○ |

**Section 3: Planning and Adaptation Strategies**

|  | | | **Feasibility** | | | | **Impact** | | | |
| --- | --- | --- | --- | --- | --- | --- | --- | --- | --- | --- |
|  |  |  | Very Feasible | Feasible | Somewhat Feasible | Not Feasible | Very Strong Impact | Good Impact | Some Impact | No or minimal impact |
| **Evaluate organizational readiness and identify obstacles** | **What this means:** Study healthcare organizations and communities before implementing TB activities to understand what might help or hurt success. | **Barrier it addresses:** TB activities sometimes fail because implementers may not understand local conditions, resources, and challenges before starting. | ○ | ○ | ○ | ○ | ○ | ○ | ○ | ○ |
| **Build agreement through discussions** | **What this means:** Hold meetings with healthcare providers, community leaders, and other local people to build agreement about TB problems and the best solutions for their community. | **Barrier it addresses:** TB activities may fail when local stakeholders don't agree on priorities and approaches, leading to resistance and poor buy-in and participation. | ○ | ○ | ○ | ○ | ○ | ○ | ○ | ○ |
| **Study local TB problems and resource needs** | **What this means:** Collect and analyze information about TB service gaps, barriers, and community needs to guide planning. | **Barrier it addresses:** Without good local information, TB activities may waste resources or offer services that don’t match what people in the community actually need. | ○ | ○ | ○ | ○ | ○ | ○ | ○ | ○ |
| **Create a detailed implementation plan** | **What this means:** Make a detailed step-by-step plan for how to put a TB activities into action, including who will do what and when, and what resources are needed. | **Barrier it addresses:** Without a clear, step-by-step plan, programs may start strong but lose focus, waste resources, or fail to follow through. | ○ | ○ | ○ | ○ | ○ | ○ | ○ | ○ |
| **Encourage flexible implementation while maintaining core elements** | **What this means:** Help healthcare workers figure out which parts of TB activities can be changed to fit their local situation and which parts must stay exactly the same to be effective. | **Barrier it addresses:** Rigid, one-size-fits-all approaches don't work equally well in different communities with different resources, cultures, and challenges. | ○ | ○ | ○ | ○ | ○ | ○ | ○ | ○ |
| **Adapt implementation approaches to local needs and resources** | **What this means:** Change TB activity implementation approaches to fit the specific problems and strengths of each community or healthcare facility, rather than using the same approach everywhere. | **Barrier it addresses:** TB activities may fail when they use the same generic approach everywhere without considering what each community specifically needs or what resources they have available. | ○ | ○ | ○ | ○ | ○ | ○ | ○ | ○ |
| **Create action plans** | **What this means:** Work with patients, healthcare workers, and organizations to create detailed plans for specific TB behaviors, like taking medication daily, attending appointments, or conducting screenings. Action plans should include exactly when, where, how, and how often each action will happen. | **Barrier it addresses:** People often fail to follow through with TB care because they don't have clear, specific plans for how to fit TB actions into their daily routines and schedules. | ○ | ○ | ○ | ○ | ○ | ○ | ○ | ○ |
| **Set goals** | **What this means:** Work with patients, healthcare workers, and organizations to set specific goals for TB behaviors so everyone knows exactly what success looks like for them. | **Barrier it addresses:** Without clear, specific goals for TB behaviors, people don't know what they're trying to achieve and can't tell if they're succeeding with their TB actions | ○ | ○ | ○ | ○ | ○ | ○ | ○ | ○ |

**Section 4: Implementation Support and Problem-Solving**

|  | | | **Feasibility** | | | | **Impact** | | | |
| --- | --- | --- | --- | --- | --- | --- | --- | --- | --- | --- |
|  |  |  | Very Feasible | Feasible | Somewhat Feasible | Not Feasible | Very Strong Impact | Good Impact | Some Impact | No or minimal impact |
| **Provide local implementation support and guidance** | **What this means:** Set up systems so healthcare teams can get hands-on technical help in their own communities, from local experts or specialists who come to help solve problems. | **Barrier it addresses:** Healthcare teams need practical, hands-on help with technical challenges but often have no access to experts who can provide on-site assistance. | ○ | ○ | ○ | ○ | ○ | ○ | ○ | ○ |
| **Offer continuous expert advice and support** | **What this means:** Make sure healthcare teams can always reach external TB experts, for example, technical advisors, who can answer questions, solve problems, and give advice during TB activity implementation. | **Barrier it addresses:** Healthcare teams may get stuck on complex TB issues but have no expert support available when they need help with difficult cases or implementation challenges. | ○ | ○ | ○ | ○ | ○ | ○ | ○ | ○ |
| **Analyze and solve problems** | **What this means:** Teach healthcare teams and communities ways to identify TB activity challenges and work together to find practical solutions. | **Barrier it addresses:** TB activities often get stuck when teams don't know how to identify challenges and create effective solutions. | ○ | ○ | ○ | ○ | ○ | ○ | ○ | ○ |
| **Create reminders and memory aids** | **What this means:** Create reminder systems to help patients, healthcare workers, and community members remember and follow through with important TB actions, from taking medications to conducting screenings to attending appointments. | **Barrier it addresses:** People may forget to take important TB actions (like taking medicine, conducting screenings, attending appointments, or following guidelines) in their busy daily lives. | ○ | ○ | ○ | ○ | ○ | ○ | ○ | ○ |
| **Use clinical decision support reminders** | **What this means:** Set up reminder systems (like computer alerts, checklists, or posters) to help busy healthcare providers remember to follow TB guidelines during patient visits. | **Barrier it addresses:** Healthcare workers may forget to follow TB guidelines during busy workdays, leading to missed opportunities for screening, diagnosis, and treatment. | ○ | ○ | ○ | ○ | ○ | ○ | ○ | ○ |

**Section 5: Testing and Scale-Up Strategies**

|  | | | **Feasibility** | | | | **Impact** | | | |
| --- | --- | --- | --- | --- | --- | --- | --- | --- | --- | --- |
|  |  |  | Very Feasible | Feasible | Somewhat Feasible | Not Feasible | Very Strong Impact | Good Impact | Some Impact | No or minimal impact |
| **Conduct small tests of change** | **What this means:** Try TB activity improvements through repeated small tests, measure what happens, make changes based on what you learn, then repeat the process before full implementation. | **Barrier it addresses:** Major TB activity changes may fail because they weren't tested and refined on a small scale first. | ○ | ○ | ○ | ○ | ○ | ○ | ○ | ○ |
| **Find early adopters** | **What this means:** Find healthcare providers and organizations who are willing to try new TB activities first, then learn from what happens to improve programs before expanding them. | **Barrier it addresses:** Attempting to implement TB activities everywhere at once may lead to overwhelming challenges and poor results. | ○ | ○ | ○ | ○ | ○ | ○ | ○ | ○ |
| **Practice implementation before rollout** | **What this means:** Use practice sessions, role-playing, or computer programs to help healthcare teams practice new TB procedures before trying them with real patients. | **Barrier it addresses:** Healthcare teams may lack confidence and skills with new procedures, leading to mistakes and poor implementation when working with real patients. | ○ | ○ | ○ | ○ | ○ | ○ | ○ | ○ |
| **Gradually expand from small pilots to full implementation** | **What this means:** Phase TB activity implementation by starting with small pilot sites, learn from the results, make improvements, then gradually expand to system-wide rollout. | **Barrier it addresses:** Large-scale TB activties rollouts may fail because problems weren't identified and solved during smaller pilot phases. | ○ | ○ | ○ | ○ | ○ | ○ | ○ | ○ |

**Section 6: Quality Improvement and Monitoring**

|  | | | **Feasibility** | | | | **Impact** | | | |
| --- | --- | --- | --- | --- | --- | --- | --- | --- | --- | --- |
|  |  |  | Very Feasible | Feasible | Somewhat Feasible | Not Feasible | Very Strong Impact | Good Impact | Some Impact | No or minimal impact |
| **Create systems to track quality and performance** | **What this means:** Create data collection tools and measures to track how well TB activities are working and what outcomes they're achieving. | **Barrier it addresses:** Without proper measurement tools, organizations can't tell if TB activities are working or know what needs to be improved. | ○ | ○ | ○ | ○ | ○ | ○ | ○ | ○ |
| **Establish ongoing quality improvement processes** | **What this means:** Set up organized systems to continuously track how well TB activities are working and make improvements based on what the data show. | **Barrier it addresses:** Healthcare systems may have monitoring tools but may not have organized ways to regularly use them to improve TB care quality. | ○ | ○ | ○ | ○ | ○ | ○ | ○ | ○ |
| **Collect and apply feedback from TB affected persons for improvement** | **What this means:** Ask TB patients and their families what's working well and what needs to be better, and make changes based on what they share. | **Barrier it addresses:** TB activities continue making the same mistakes because no one asks patients what they actually experience or need. | ○ | ○ | ○ | ○ | ○ | ○ | ○ | ○ |
| **Regularly review and adjust implementation approaches** | **What this means:** Regularly look at how TB activities are working and deliberately make changes to improve results and solve problems. | **Barrier it addresses:** TB activities become stagnant and ineffective without regular review and continuous improvement efforts. | ○ | ○ | ○ | ○ | ○ | ○ | ○ | ○ |

**Section 7: Community Engagement and Demand Creation**

|  | | | **Feasibility** | | | | **Impact** | | | |
| --- | --- | --- | --- | --- | --- | --- | --- | --- | --- | --- |
|  |  |  | Very Feasible | Feasible | Somewhat Feasible | Not Feasible | Very Strong Impact | Good Impact | Some Impact | No or minimal impact |
| **Create pressure to provide services** | **What this means:** Use community outreach, education campaigns, and advocacy to get more patients and community members to ask for TB services, therefore putting pressure on health systems to prioritize these services. | **Barrier it addresses:** When patients and communities don't actively seek TB services, healthcare systems feel little pressure to prioritize, improve, or expand TB care offerings. | ○ | ○ | ○ | ○ | ○ | ○ | ○ | ○ |
| **Engage influential community and professional leaders** | **What this means:** Identify and educate respected healthcare providers and community leaders who are influential among their peers, teaching them about TB activities so they can influence colleagues and community members to participate. | **Barrier it addresses:** TB activities may lack local champions and influencers who can encourage adoption among their peer networks. | ○ | ○ | ○ | ○ | ○ | ○ | ○ | ○ |
| **Work with TB affected individuals to enhance uptake and engagement in TB services** | **What this means:** Work directly with TB patients to help them overcome challenges and find practical ways to start and stick with TB services like testing, treatment, and follow-up care. | **Barrier it addresses:** TB patients and affected communities face many barriers (cost, side effects, stigma, work conflicts, transportation) that prevent them from accessing and continuing with TB services. | ○ | ○ | ○ | ○ | ○ | ○ | ○ | ○ |
| **Include TB affected individuals in implementation planning** | **What this means:** Ask TB patients, their families, and community members to help plan and improve TB activities, making sure their experiences and ideas are heard and used. | **Barrier it addresses:** TB activities often fail because they don't reflect what patients and families actually need or want, leading to poor participation. | ○ | ○ | ○ | ○ | ○ | ○ | ○ | ○ |
| **Use media campaigns to promote activities** | **What this means:** Use TV, radio, social media, newspapers, and other mass communication to reach lots of people with TB education and awareness messages. | **Barrier it addresses:** Many people never receive TB education because programs only reach small numbers through individual interactions. | ○ | ○ | ○ | ○ | ○ | ○ | ○ | ○ |
| **Use trusted messengers** | **What this means:** Use respected and trusted people, like community leaders, recovered TB patients, experienced doctors, or recognized experts, to directly communicate TB messages to target audiences. | **Barrier it addresses:** People may not believe TB information or think TB services are important when the messages come from sources they don't trust or respect. | ○ | ○ | ○ | ○ | ○ | ○ | ○ | ○ |

**Section 8: Service Delivery and System Changes**

|  | | | **Feasibility** | | | | **Impact** | | | |
| --- | --- | --- | --- | --- | --- | --- | --- | --- | --- | --- |
|  |  |  | Very Feasible | Feasible | Somewhat Feasible | Not Feasible | Very Strong Impact | Good Impact | Some Impact | No or minimal impact |
| **Adjust patient costs to encourage preferred care** | **What this means:** Change what patients pay for TB services to make the right care affordable and discourage alternative treatments that won't be effective. | **Barrier it addresses:** High costs for TB services prevent people from accessing care, while cheap inappropriate alternatives may seem more attractive than proper treatment. | ○ | ○ | ○ | ○ | ○ | ○ | ○ | ○ |
| **Change service delivery sites** | **What this means:** Move TB services to new or additional locations, or integrate them into other services, to make access easier. Could include mobile clinics, outreach in community venues, or adding TB screening to other health services. | **Barrier it addresses:** TB services are often far away, expensive to reach, or only offered at inconvenient times, making it harder for people to get tested and treated. | ○ | ○ | ○ | ○ | ○ | ○ | ○ | ○ |
| **Recruit and train implementation leaders** | **What this means:** Find people who could be good leaders and give them the training and authority they need to successfully guide TB activities. | **Barrier it addresses:** TB activities may fail when there's unclear leadership, undefined roles, or lack of people with authority and skills to guide implementation effectively. | ○ | ○ | ○ | ○ | ○ | ○ | ○ | ○ |
| **Change job responsibilities to support activities** | **What this means:** Change healthcare workers' job roles and responsibilities by reassigning tasks and redesigning job roles to better support TB activities. | **Barrier it addresses:** Healthcare workers can't effectively implement TB activities when their current job roles and task assignments don't align with what's needed for successful TB care delivery.. | ○ | ○ | ○ | ○ | ○ | ○ | ○ | ○ |
