## Additional file 4. APEASE Criteria: Workshop Reference Guide for "Prioritizing Implementation Strategies to Improve TB Demand, Access, and Care-seeking in High-Burden Settings: A Multi-Phase Approach Combining AI-Simulated Consultation with Global Stakeholder Engagement"

**Introduction**

In this survey, you will evaluate each proposed change strategy using six criteria: Acceptability, Practicality, Effectiveness, Affordability, Safety and Side Effects, and Equity. These criteria help us understand whether a strategy is not only effective in theory but also realistic, safe, fair, and sustainable in your community and health system. Your feedback will guide us in identifying which strategies are most likely to succeed in practice.

**Instructions**

As you're reviewing each change strategy, consider the following about your setting:

- The resources, staff, and funding that are usually available
- The approvals or partnerships that would be required
- The existing strengths of your program, practice or community that could be built upon
- Whether changes could realistically be carried out and sustained

**Definitions**

| **Criterion** | **Definition** | **Example** |
| --- | --- | --- |
| **Acceptability** | Would this strategy be welcomed and supported by patients and community members, healthcare workers, facility managers, and program leaders? | If a program uses text messages to remind patients about appointments, will patients welcome this, or will they worry about privacy and stigma? |
| **Practicability** | Could this strategy work under current routine conditions in TB programs with existing time, skills, tools, and infrastructure? | If a strategy requires every healthcare worker to use a new app, do they have smartphones and reliable internet access to make this possible? |
| **Effectiveness** | Would this strategy improve TB prevention, diagnosis, or treatment outcomes when used by TB programs? | If we train community volunteers to raise TB awareness, will this lead to more people getting tested and treated? |
| **Affordability** | Could this strategy work using a budget that is realistic and possible for TB programs, both now and in the long run? | If we offer free transport to clinics to help patients, is there enough funding to sustain this support for everyone who needs it? |
| **Safety & Side-effects** | Would this strategy be safe and not cause harm to patients, healthcare workers, or communities? | If we ask healthcare workers to add a new task, could it overload them and cause burnout or reduce their ability to provide high-quality care? |
| **Equity** | Would this strategy reduce unfair differences in TB care between groups and not create new barriers for any group? | If we create a new clinic service, will it work well for people in cities and those in remote villages, or will it leave some groups behind? |
