## Additional file 6. Thematic analysis of regional stakeholder feedback (Phase 3) for "Prioritizing Implementation Strategies to Improve TB Demand, Access, and Care-seeking in High-Burden Settings: A Multi-Phase Approach Combining AI-Simulated Consultation with Global Stakeholder Engagement"

**Table 1. Cross-regional thematic analysis of implementation barriers identified during APEASE evaluation of TB change strategies (Phase 3)** This table summarizes implementation barriers identified through inductive thematic analysis of open-ended responses collected during the APEASE evaluation of 30 candidate TB change strategies across the South/Southeast Asia and Sub-Saharan Africa regional stakeholder workshops. The "Strategies most impacted" column reflects strategies for which participants explicitly identified each barrier during the workshops; regional differences represent variation in stakeholder responses and prioritization rather than evidence that a barrier is unique to, or absent from, a particular region.

| **Barrier Theme** | **Key Challenges** | **Strategies most impacted by this barrier** |
| --- | --- | --- |
| Funding and Resource Constraints | • Insufficient allocation to overall TB budget • Lack of dedicated funding lines • Unsustainable financing models • Competition for limited resources • Donor dependency • Limited budgets for materials, training, and scale-up | **Asia and Africa:** • Conduct Educational Sessions  • Change Service Delivery Sites  • Adjust people’s costs to enable care  **Asia only:** • Use Mass Media  **Africa only:** • Gradual expansion from pilots  • Find & train champions |
| Healthcare Worker Capacity and Workload | • Healthcare workers (HCWs) 'too busy' for additional tasks • High staff turnover • Limited training availability • Resistance to additional workload • Staff shortages • Time constraints | **Asia and Africa:** • Change Service Delivery Sites  **Asia only:** • Conduct Educational Sessions  •Involve people affected by TB in planning and feedback **Africa only:** • Analyze & Solve Problems  • Empower people with TB to be active participants • Create Action Plans  •Create Implementation Plans |
| Time Constraints | • Limited time availability among implementers, such as HCWs, who face competing responsibilities that constrain participation in additional activities • Competing priorities • Scheduling conflicts • Rushed implementation | **Asia only:** • Conduct Educational Sessions  • Engage local influential leaders  • Empower people with TB to be active participants • Provide social support  • Create action plans |
| Political Will and Governance / Policy & Administrative Barriers | • Lack of political commitment • Bureaucratic hurdles • Weak coordination between levels • Policy implementation gaps • Lengthy approval processes • Regulatory constraints • Competing priorities | **Africa only:**  • Adjust people's costs  •Change service delivery sites  •Gradually expand from pilots  •Support flexible implementation  •Create and share educational materials  **Asia only:**  • Involve people affected by TB in planning and feedback |
| Infrastructure and Technology | • Poor internet connectivity • Limited digital access and literacy • Inadequate health facilities • Geographic accessibility challenges | **Asia and Africa:** • Use Prompts & Reminders  • Create systems to track quality **Asia only:** • Create & share educational materials **Africa only:** • Empower people with TB to be active participants |
| Stigma and Discrimination / Stigma & Privacy | • TB-related stigma in communities • Fear of disclosure • Discrimination against vulnerable groups • Confidentiality concerns | **Asia and Africa:** • Involve people affected by TB • Empower people with TB to be active participants **Asia only:** • Use Mass Media **Africa only:** • Provide Social Support • Use prompts/reminders |
| Language, Literacy & Communication | • Multiple local languages/dialects reflects challenges related to translation, cultural adaptation, and the cost and feasibility of producing linguistically appropriate materials at scale • Low literacy levels • Need for culturally appropriate materials • Digital divide | **Asia and Africa:** • Create & share educational materials  • Conduct Educational Sessions  • Use Mass Media • Use prompts/reminders |
| Distribution and Access | • Reaching hard-to-reach communities • Geographic barriers • Dissemination challenges | **Africa only:** • Use prompts/reminders  • Create & share educational materials • Use mass media  • Conduct educational sessions  • Change service delivery sites |
| Reimbursement and Compensation | • Need for stipends, travel reimbursement, and incentives for participants | **Africa only:** • Involve people affected by TB  • Find & train champions  • Engage local influential leaders  • Provide hands-on implementation support  • Conduct educational sessions |

**Table 2. Comparison of cross-cutting implementation themes across regions** This table summarizes broader implementation themes that emerged across the regional workshops beyond individual TB change strategies. Themes reflect common patterns identified during qualitative analysis, with regional differences indicating differences in emphasis during workshop discussions rather than mutually exclusive implementation challenges.

| **Asia Cross-Cutting Themes** | **Africa Cross-Cutting Themes** |
| --- | --- |
| **Geographic Disparities**:  •Rural/remote face compounded challenges  •Limited infrastructure, greater distances  •Fewer HCWs | **Sustainability and Continuity**:  •Donor dependency  •Lack of long-term funding  •Difficulty maintaining interventions |
| **Gender and Equity Issues**:  •Women more likely to participate but face access barriers  •Men often absent due to livelihood activities  •Migrant populations excluded | **Coordination and Implementation**:  •Poor stakeholder coordination  •Logistics challenges  •Implementation gaps between planning and execution |
| **Implementation Capacity Gaps**:  •Limited technical expertise  •Inadequate supervision and monitoring  •Weak feedback mechanisms  •Poor coordination across stakeholders | **Cultural and Context-Specific Issues**:  •Cultural limitations  •Traditional beliefs  •Local context variations |

**Table 3. Cross-regional thematic analysis of implementation barriers identified during facilitated stakeholder discussions** This table presents the major themes arising from facilitated discussions conducted during the regional stakeholder workshops, including shared implementation challenges and region-specific contextual considerations. Participant quotations are illustrative of each theme and have been lightly edited for clarity while preserving their original meaning. Differences between regions reflect the issues most prominently discussed during each workshop and should not be interpreted as indicating that themes are absent from other settings.

| **Theme** | **South/Southeast Asia: Key Insights & Quotes** | **Sub-Saharan Africa: Key Insights & Quotes** |
| --- | --- | --- |
| Capacity Building and Continuous Support | Ongoing capacitation needed for HCWs, CHWs, and communities; one-off trainings insufficient.  *Capacitation needs to be continuous.*  *Training is required but training alone without regular supervision and monitoring is useless.* | Training alone is insufficient. Ongoing supervision, mentorship, and follow-up needed to maintain motivation and implementation fidelity.  *After training, people get tired and don't pay much attention. We need to follow up and work together for successful implementation.* |
| Retention, Motivation, and Recognition of Champions | Sustaining champions requires incentives, recognition, and growth opportunities; tokenistic use undermines sustainability.  *There are challenges in retaining TB champions. People have work, families, etc.*  *We use champions as a token, then move onto another phase. We need to compensate people for their time. They're volunteers. It's their livelihood.* | Champions face burnout and livelihood conflicts; financial and moral support needed to sustain engagement.  *How can people sustain champions without funding?* |
| Partnerships, Alliances, and Networks | Building effective civil society organizations (CSO), non-governmental organizations (NGOs), and government networks strengthens implementation, but buy-in and bureaucracy remain barriers.  *In Sri Lanka they created district CSO networks and connected with chest clinics.*  *Without endorsement from national Tuberculosis programs, it's hard to convince local NGOs.* | Effective implementation requires transparent, bidirectional communication and trust across public–private, community, and institutional actors.  *Relationships are built on trust and accountability.*  *Make sure communities are seen and heard.* |
| Monitoring, Evaluation, and Learning (Monitoring, Evaluation, and Learning (MEL)/ Monitoring, Evaluation, Accountability, and Learning (MEAL)) | Embedding monitoring, evaluation, and adaptive learning from start ensures accountability and iterative improvement.  *Integrate MEL/MEAL from the onset of program implementation. We need to document, share, and amplify learnings.* | Learning loops must include implementers and communities, not just high-level actors; feedback mechanisms often lacking.  *We often collect information but don't share lessons learned with the local population.*  *Regular feedback to implementers and patients may be very impactful.* |
| **Asia Specific Themes** | | |
| Power Dynamics and Enabling Environment | Hierarchical structures and unsupportive environments suppress voices; enabling conditions are needed for meaningful engagement.  *If you meet with a health facility leader or the ministry of health, it’s very difficult. Staff will not say anything. They will look at the director.*  *How do we create an enabling environment when people we’re working with don’t think working with us is important?* | |
| Local Context, Equity, and Relevance | National strategies often overlook local realities, rural–urban disparities, and marginalized groups; implementation must be context-sensitive.  *Government doesn’t have local data on how to scale up* *Tuberculosis Preventive Treatment.*  *There are no organizations working in rural areas due to issues of caste. There is a focus on Mumbai despite higher TB incidence in Uttar Pradesh.* | |
| Political Will and Local Commitment | Political buy-in and resource allocation at local and national levels are prerequisites for implementation and sustainability.  *The importance of local level commitment is always critical.*  *The investment should come first. We can formulate the strategy later depending on the investment.*  *Political leaders are needed to support and overcome structural barriers.* | |
| Community Voices and Participation | Engagement must move beyond tokenism to amplify rural, poor, and marginalized voices; communities need capacity and safe spaces to participate.  *The voices of voiceless TB patients remain unheard due to lack of investment at community level.*  *The community is not always considered a partner.* | |
| Flexibility and Adaptation of Guidelines | Guidelines are often treated as rigid; successful implementation requires flexibility, pragmatism, and adaptation to local context.  *Some guidelines are interpreted as law. How can we be flexible?*  *Sometimes we develop local evidence for adoption of drugs and it takes years to roll out.*  *Both guideline implementors and the community need to be flexible.* | |
| Unintended Consequences and Opportunity Costs | Strategies can have negative side effects, such as diverting HCWs from patient care or perpetuating outdated knowledge.  *The unintended negative consequence of training and capacity building is that it takes staff away from patients.* | |
| **Africa Specific Themes** | | |
| Leveraging Media and Communication Platforms *(Africa-specific)* | Participants emphasized the power of digital and traditional media in raising TB awareness and mobilizing communities through social media, radio, and television. However, sustainability, coordination, and reach remain key challenges.  *In Kenya, we realized during COVID how many people were unaware of TB, even among the middle class who you would expect to know…they had a lack of knowledge. We engaged with mainstream media using TV and radio and saw a significant increase in people going to facilities to be tested for TB.* | |
| Influence of Traditional and Local Leaders *(Africa-specific)* | Engaging traditional, cultural, and religious leaders enhances legitimacy and reach of TB messaging. Gatekeepers play a crucial role in community buy-in and mobilization.  *Every region has a king. We should use kings to mobilize TB campaigns.*  *We found that when engaging gatekeepers (village elders, informal HWs), we’re likely to get more traction.* | |
| Sustainability and Resource Dependence *(Africa-specific)* | Participants noted that financial sustainability limits the continuation of social support, mentorship, and transport initiatives after external funding ends.  *Transport vouchers are only in areas with NGOs. It’s not sustainable.*  *Initiating support is easy, but it’s challenging to sustain.* | |
| Limited Use and Ownership of Local Data *(Both regions, more explicit in Africa)* | Data use remains weak at sub-national levels. Participants emphasized the need for capacity-building to interpret and apply local data to tailor interventions.  *At the sub-national they’re level not excited about using data to inform strategies.*  *TB community-led monitoring should be integrated within the health system.* | |
| Digital Systems and Monitoring Infrastructure *(Africa-specific)* | Digital adherence and tracking systems are valuable but fragmented, with challenges in interoperability, coverage, and data quality.  *It would be helpful to have a unified system visible at the national level to see real-time drug stockouts.* | |
| Socioeconomic Barriers and Patient Support Needs *(Africa-specific)* | Economic and social vulnerabilities hinder TB care-seeking and adherence. Holistic support such as food and transportation reduces loss to follow-up.  *Food, poverty, accessibility, and substance abuse are barriers. Food and transportation support help reduce treatment failure.* | |
| Scaling and Sustainability of Pilot Programs *(Africa-specific)* | While pilots yield results, limited funding and human resources hinder scale-up. Sustainable scale-up requires integration into existing systems.  *Most pilots fail. We adopted the term “learning exercise”…the focus is on implementing with the resources you have.*  *Challenges include shortage of funds, human resources, and procurement delays.* | |
| Policy and System Readiness *(Africa-specific)* | Successful implementation depends on assessing policy environments, resources, and cultural norms to ensure readiness before rollout.  *We need to assess policies, resources, and social attributes (culture and religion).* | |
