## Additional file 7. TB barriers each TB change strategy can directly modify for "Prioritizing Implementation Strategies to Improve TB Demand, Access, and Care-seeking in High-Burden Settings: A Multi-Phase Approach Combining AI-Simulated Consultation with Global Stakeholder Engagement"

Final consensus classification of all 468 strategy–barrier pairs (12 TB change strategies × 39 TB barriers). A filled circle marks a pair classified as direct.

| | | FOUNDATIONAL (DASH-4-TB) | | | | TARGETED | | | | | | | | |
|---|---|---|---|---|---|---|---|---|---|---|---|---|---|---|
| | **Barrier** | **Build Community and Multisectoral Partnerships** | **Offer Tailored Educational Sessions** | **Provide Enhanced Training** | **Change How and Where Services Are Delivered** | **Engage People Affected by TB** | **Use Mass and Social Media** | **Create and Share Tailored Educational Materials** | **Secure Support from Local Leaders** | **Amplify Trusted Voices** | **Find and Prepare Champions** | **Provide Supportive Supervision and Mentorship** | **Address Financial and Social Needs** | **Strategies that can directly modify** |
| **Patient & community** | Cultural Beliefs | · | ● | · | · | · | ● | ● | · | ● | ● | · | · | 5 |
| | Distance to Care | · | · | · | ● | · | · | · | · | · | · | · | · | 1 |
| | Fear and Concerns | · | ● | · | · | · | ● | ● | · | ● | · | · | · | 4 |
| | Financial Factors | · | · | · | ● | · | · | · | · | · | · | · | ● | 2 |
| | Gender Factors | · | · | · | ● | · | · | · | ● | · | · | · | ● | 3 |
| | Knowledge (Patient) | · | ● | · | · | · | ● | ● | · | · | ● | · | · | 4 |
| | Legal Issues | · | · | · | · | · | · | · | · | · | · | · | ● | 1 |
| | Social Support | · | · | · | · | · | · | · | · | · | · | · | · | 0 |
| | Stigma | · | ● | · | ● | · | ● | ● | · | ● | ● | · | · | 6 |
| | Substance Use & Mental Health | · | · | ● | ● | · | · | · | · | · | · | ● | · | 3 |
| | Symptom Perception | · | ● | · | · | · | ● | ● | · | · | · | · | · | 3 |
| | Trust in Healthcare | · | · | ● | ● | ● | · | · | · | ● | ● | · | · | 5 |
| | Work Factors | · | · | · | ● | · | · | · | ● | · | · | · | ● | 3 |
| **Healthcare worker** | Attitudes (HCW) | · | · | ● | · | · | · | · | · | · | ● | ● | · | 3 |
| | Communication Skills | · | · | ● | · | · | · | · | · | · | · | ● | · | 2 |
| | Knowledge (HCW) | · | ● | ● | · | · | · | ● | · | · | ● | ● | · | 5 |
| | Motivation | · | · | · | · | · | · | · | · | · | ● | ● | · | 2 |
| | Role Clarity | · | · | ● | · | · | · | · | · | · | · | ● | · | 2 |
| | Workload | · | · | · | ● | · | · | · | · | · | · | · | · | 1 |
| **Health facility & system** | Alternative Protocols & Contingencies | · | · | ● | · | · | · | · | · | · | · | · | · | 1 |
| | Care Environment | · | · | · | ● | · | · | · | · | · | · | · | · | 1 |
| | Care Transitions | ● | · | · | ● | · | · | · | · | · | · | · | · | 2 |
| | Commitment and Policy | ● | · | · | · | · | · | · | ● | · | · | · | · | 2 |
| | Community Engagement | ● | · | · | · | ● | · | · | · | · | ● | · | · | 3 |
| | Cost of Care | · | · | · | · | · | · | · | · | · | · | · | ● | 1 |
| | Cross-Border & Regional Coordination | ● | · | · | · | · | · | · | · | · | · | · | · | 1 |
| | Drugs and Supplies | · | · | · | · | · | · | · | · | · | · | · | · | 0 |
| | Emergency Readiness | ● | · | · | · | · | · | · | · | · | · | · | · | 1 |
| | Financing & Resource Allocation | · | · | · | · | · | · | · | · | · | · | · | · | 0 |
| | Geographic Access | · | · | · | ● | · | · | · | · | · | · | · | · | 1 |
| | Health Records and Data | ● | · | · | · | · | · | · | · | · | · | · | · | 1 |
| | Holistic Prevention and Care | · | · | ● | ● | · | · | · | · | · | · | · | ● | 3 |
| | Intervention & Tool Acceptability | · | · | · | · | ● | ● | · | · | · | · | · | · | 2 |
| | Multisectoral Coordination | ● | · | · | · | · | · | · | · | · | · | · | · | 1 |
| | Public-Private Coordination | ● | · | · | · | · | · | · | · | · | · | · | · | 1 |
| | Service Hours & Schedules | · | · | · | ● | · | · | · | · | · | · | · | · | 1 |
| | Staffing | · | · | · | · | · | · | · | · | · | · | ● | · | 1 |
| | Supervision and Support | · | · | · | · | · | · | · | · | · | · | ● | · | 1 |
| | Training | · | · | ● | · | · | · | · | · | · | · | ● | · | 2 |
| | **Barriers it can directly modify (of 39)** | **8** | **6** | **9** | **13** | **3** | **6** | **6** | **3** | **4** | **8** | **9** | **6** | **81 pairs** |

**81 of 468**
strategy–barrier pairs classified as direct

**30 of 39**
barriers the four Foundational strategies (DASH-4-TB) can directly modify

**36 of 39**
barriers at least one of the 12 strategies can directly modify

● Direct   · Not direct   **0** No TB change strategy can directly modify this barrier

**Direct** indicates that the strategy has an intrinsic mechanism that could modify the barrier itself. **Not direct** combines pairs where the strategy could only enable or support another strategy to modify the barrier, and pairs where it would have no credible effect on that barrier. Initial classifications were generated with a large language model and resolved by two-reviewer consensus with reference to ERIC strategy definitions (including Perry et al.), the Behaviour Change Technique Taxonomy (v1), and a one-sentence mechanistic description for each direct pair. Barriers are listed alphabetically within level.
