## Additional file 8. Description of the direct mechanism by which a TB Change Strategy can modify a given barrier. for "Prioritizing Implementation Strategies to Improve TB Demand, Access, and Care-seeking in High-Burden Settings: A Multi-Phase Approach Combining AI-Simulated Consultation with Global Stakeholder Engagement"

### Build Community and Multisectoral Partnerships (Foundational) • 8 Barriers Directly Modifiable

#### Care Transitions

This strategy addresses patients getting lost between providers by establishing formal referral agreements and shared responsibilities between TB programs and the providers that patients move between across sectors and levels of care.

#### Commitment and Policy

This strategy addresses weak political commitment to TB by forming advocacy coalitions and multi-stakeholder platforms that bring TB onto the agenda of government and political decision-makers and build sustained commitment to action.

#### Community Engagement

This strategy addresses the absence of formal community engagement structures by establishing ongoing partnerships and working arrangements between TB programs and community-based and civil society organizations.

#### Cross-Border & Regional Coordination

This strategy addresses the gap in cross-border TB coordination by setting up formal cross-border agreements and regional structures that let neighboring TB programs share information, refer patients, and align approaches.

#### Emergency Readiness

This strategy addresses gaps in TB emergency readiness by building working relationships with the agencies that respond during disruptions before crises occur, establishing the cross-sector agreements and supply-chain contingencies that activate when needed.

#### Health Records and Data

This strategy addresses fragmented TB data by establishing agreements across partners and health information systems that enable patient information and program data to be shared across organizations and settings.

#### Multisectoral Coordination

This strategy addresses fragmented multisectoral coordination by establishing formal working relationships between TB programs and the government sectors and organizations whose work affects TB outcomes, enabling them to plan and act together on TB.

#### Public-Private Coordination

This strategy addresses fragmented public-private coordination by establishing working agreements between national TB programs and private providers that connect private-sector TB services, referrals, notification, and reporting with the national TB response.

### Offer Tailored Educational Sessions (Foundational) • 6 Barriers Directly Modifiable

#### Cultural Beliefs

This strategy addresses cultural beliefs that affect TB care-seeking by delivering sessions tailored to the local cultural context, where beliefs about TB can be discussed openly and accurate information provided in ways that respect that context.

#### Fear and Concerns

This strategy addresses fear about TB by providing interactive sessions where patients and community members can surface specific worries, ask questions, and hear from people with TB experience in a trusted setting.

#### Knowledge (HCW)

This strategy addresses gaps in healthcare worker TB knowledge by delivering current TB information through educational meetings and outreach visits.

#### Knowledge (Patient)

This strategy addresses gaps in patient and community TB knowledge by delivering accurate, tailored information through group meetings, household visits, and one-on-one conversations designed for the people being reached.

#### Stigma

This strategy addresses TB stigma by creating discussion spaces where stigmatizing beliefs and fears of judgment or rejection can be surfaced, challenged, and reframed through dialogue and accurate information.

#### Symptom Perception

This strategy addresses symptom perception by providing tailored information that helps people recognize when symptoms they might otherwise dismiss as minor, improving, or unrelated to TB should prompt care-seeking.

### Provide Enhanced Training (Foundational) • 9 Barriers Directly Modifiable

#### Alternative Protocols & Contingencies

This strategy addresses gaps in alternative protocols and contingencies by training healthcare workers in approved alternative procedures and adaptive practices for situations when standard tools, medications, or procedures are not available.

#### Attitudes (HCW)

This strategy addresses negative or stigmatizing healthcare worker attitudes by providing training that builds self-awareness, reduces stigma and bias, and strengthens person-centered approaches to care.

#### Communication Skills

This strategy addresses gaps in healthcare worker communication skills by directly teaching and practicing counseling, motivational interviewing, and person-centered communication for TB care.

#### Holistic Prevention and Care

This strategy addresses gaps in holistic prevention and care by training healthcare workers to integrate TB prevention and care with management of comorbidities and attention to patients' broader health and social needs.

#### Knowledge (HCW)

This strategy addresses gaps in healthcare worker TB knowledge by teaching current approaches to TB prevention, diagnosis, treatment, and care through interactive, practice-based training.

#### Role Clarity

This strategy addresses unclear roles in TB service delivery by teaching and practicing how responsibilities and workflows are distributed across cadres, levels of care, and integrated service models.

#### Substance Use & Mental Health

This strategy addresses substance use and mental health barriers to TB care by training healthcare workers to identify these challenges and support patients to manage their effects on TB care, including through appropriate treatment and referral.

#### Training

This strategy addresses inadequate healthcare worker training by providing structured, interactive, ongoing opportunities to build and maintain the knowledge and skills needed for high-quality TB care.

#### Trust in Healthcare

This strategy addresses distrust of the health system by training healthcare workers in person-centered, respectful, and ethical practice, reshaping the interaction patterns through which trust is built or undermined.

### Change How and Where Services Are Delivered (Foundational) • 13 Barriers Directly Modifiable

#### Care Environment

#### This strategy addresses care environment barriers by moving TB services to settings that are more appropriate and acceptable for the people being served.

#### Care Transitions

This strategy addresses gaps in care transitions by building referral and handoff processes into the service model, including warm referrals, information sharing at transition points, and service models that reduce unnecessary transitions.

#### Distance to Care

This strategy addresses distance to TB care by decentralizing services to lower levels of the health system, mobile units, and community-based platforms, bringing care closer to where people live and work.

#### Financial Factors

This strategy addresses the financial impact of seeking TB care by reducing the visits and travel patients need through longer prescription cycles, combined visits, decentralized pick-up, and same-day diagnostic and treatment pathways.

#### Gender Factors

This strategy addresses gender-related barriers to care by delivering TB services in ways and settings that accommodate gender-related constraints, including home-based care, workplace delivery, and integration with maternal and child health services.

#### Geographic Access

**This strategy addresses geographic access barriers by using decentralized, mobile, and community-based delivery to bring TB services closer to populations in underserved areas.**

#### Holistic Prevention and Care

This strategy addresses fragmented TB care by integrating TB prevention and care with HIV, antenatal, diabetes, mental health, and other primary care services where people already get their care.

#### Service Hours & Schedules

**This strategy addresses restrictive service hours and schedules by changing when and how TB care is available through flexible hours, evening or weekend services, and appointment systems that better fit patients' lives.**

#### Stigma

This strategy addresses TB-related stigma by shifting TB services into integrated, community-based, or non-TB-specific settings, reducing the likelihood that accessing care publicly identifies someone as seeking TB services.

#### Substance Use & Mental Health

This strategy addresses substance use and mental health barriers to TB care by integrating TB with mental health, substance use, and harm reduction services through co-located services, coordinated care, and shared care pathways.

#### Trust in Healthcare

This strategy addresses distrust of the health system by redesigning services to be more accessible, responsive, and person-centered, improving the healthcare experiences through which trust is built.

#### Work Factors

**This strategy addresses work-related barriers to care by adapting TB services to patients' working lives through extended hours, workplace-based delivery, and shorter or less frequent visits.**

#### Workload

This strategy addresses healthcare worker workload by redesigning TB service workflows to remove unnecessary steps, simplify care pathways, and reduce duplicative or time-consuming tasks.

### Engage People Affected by TB (Targeted) • 3 Barriers Directly Modifiable

#### Community Engagement

This strategy addresses gaps in genuine community engagement by giving people affected by TB meaningful roles in decisions about how TB programs and services are designed and delivered.

#### Intervention & Tool Acceptability

This strategy addresses low acceptability of TB tools by building affected people's preferences and concerns directly into how those tools are designed, tested, and refined.

#### Trust in Healthcare

This strategy addresses distrust of the health system by giving people affected by TB meaningful influence over program design and delivery, making services more responsive to their experiences, priorities, and concerns.

### Use Mass and Social Media (Targeted) • 6 Barriers Directly Modifiable

#### Cultural Beliefs

This strategy addresses TB-related cultural beliefs by reaching broad audiences with culturally resonant messages that engage and reframe beliefs about TB at scale.

#### Fear and Concerns

This strategy addresses fear about TB by spreading visible, relatable counter-narratives at scale through testimony, recovery stories, and accessible formats that show TB as treatable.

#### Intervention & Tool Acceptability

**This strategy addresses low acceptability of TB tools by spreading accurate information about diagnostic methods, treatment regimens, and prevention tools at population scale, addressing concerns and shaping public perceptions of and willingness to accept these interventions.**

#### Knowledge (Patient)

This strategy addresses gaps in patient and community TB knowledge by spreading accurate information at scale about symptoms, testing, treatment, and where to seek care through channels that reach large populations.

#### Stigma

This strategy addresses TB stigma at population scale by changing what is seen and said about TB in the wider information environment through anti-stigma messages, recovery stories, and normalized portrayals on high-reach channels.

#### Symptom Perception

This strategy addresses delayed recognition of TB symptoms by spreading messages at scale that connect persistent or concerning symptoms with the need to get tested for TB.

### Create and Share Tailored Educational Materials (Targeted) • 6 Barriers Directly Modifiable

#### Cultural Beliefs

This strategy addresses TB-related cultural beliefs by developing tailored content that engages with specific beliefs and reframes them with accurate information in locally resonant language, examples, imagery, and formats.

#### Fear and Concerns

This strategy addresses TB-related fears and concerns by providing tailored materials that name and respond to common fears about prevention, diagnosis, treatment, or social consequences with clear, accessible information.

#### Knowledge (HCW)

This strategy addresses gaps in healthcare worker TB knowledge by providing tailored educational and reference materials that make relevant guidance and information easier to understand and use in practice.

#### Knowledge (Patient)

This strategy addresses gaps in patient and community TB knowledge by providing tailored materials that help people understand TB, its prevention and care, and what actions to take in language and formats appropriate to their needs.

#### Stigma

This strategy addresses TB stigma by providing tailored materials that challenge misconceptions and present accurate, non-stigmatizing information, portrayals, and lived experiences in ways that resonate with the intended audience.

#### Symptom Perception

This strategy addresses delayed recognition of TB symptoms by providing tailored materials that help people recognize possible TB symptoms, understand their significance, and know when and where to seek care.

### Secure Support from Local Leaders (Targeted) • 3 Barriers Directly Modifiable

#### Commitment and Policy

This strategy addresses barriers arising from weak political commitment by securing formal approval from leaders whose decision is required for specific TB actions to proceed.

#### Gender Factors

#### **This strategy addresses gendered barriers by engaging the religious, traditional, and community leaders whose authority shapes gendered norms, including leaders whose endorsement can shift gendered expectations around health-seeking, permission, and care.**

#### Work Factors

This strategy addresses occupational barriers by securing the support of employers and occupational leaders or representatives who can grant time off, permit workplace access, adjust work arrangements, or coordinate a workforce around TB activities, exercising authority that messaging alone cannot substitute for.

### Amplify Trusted Voices (Targeted) • 4 Barriers Directly Modifiable

#### Cultural Beliefs

This strategy addresses TB-related cultural beliefs by placing accurate information in the voices of people the community already trusts, who are positioned to engage cultural beliefs credibly from a place of shared standing or lived experience.

#### Fear and Concerns

This strategy addresses TB fear by putting reassurance and accurate information in voices the community already trusts, including those with lived TB experience, shared community ties, or recognized community standing, whether inside or outside the formal health system.

#### Stigma

This strategy addresses TB stigma by normalizing TB through the visible presence of TB survivors and people with lived experience as credible voices in their communities, making it possible to see that people can live an ordinary life with or after TB.

#### Trust in Healthcare

This strategy addresses distrust of the health system by routing communication through people the community already trusts, including those whose credibility comes from lived experience, shared community ties, or community standing rather than from their position in the formal health system.

### Find and Prepare Champions (Targeted) • 8 Barriers Directly Modifiable

#### Attitudes (HCW)

This strategy addresses negative or stigmatizing attitudes by creating visible peer examples, including healthcare workers who model positive, person-centered TB practice — whose visibility shifts attitudes among colleagues.

#### Community Engagement

This strategy addresses weak community engagement by building local capacity to participate in and sustain TB program activities and decision-making through prepared community-based advocates.

#### Cultural Beliefs

This strategy addresses TB-related cultural beliefs by developing local advocates who can reshape beliefs from the inside and are equipped to engage cultural beliefs about TB in their own communities.

#### Knowledge (HCW)

This strategy addresses gaps in healthcare worker TB knowledge by building peer-to-peer expertise that spreads knowledge through facilities, with healthcare workers who go deeper on TB practice and serve as peer resources for colleagues.

#### Knowledge (Patient)

This strategy addresses gaps in community TB knowledge by developing local champions who become TB reference points, answering questions and sharing accurate information with their neighbors and networks.

#### Motivation

This strategy addresses weak healthcare motivation around TB by creating visible peer examples of engaged TB practice and giving healthcare workers and community members whose modeling shifts what colleagues see as possible.

#### Stigma

This strategy addresses TB stigma by building local champions, including TB survivors and allies developed into visible, prepared advocates who can publicly challenge stigma in their communities.

#### Trust in Healthcare

This strategy addresses distrust of the health system by building visible, credible bridge figures, including community-based and healthcare worker advocates who help rebuild the relationship between people and the health system.

### Provide Supportive Supervision and Mentorship (Targeted) • 9 Barriers Directly Modifiable

#### Attitudes (HCW)

This strategy addresses negative or stigmatizing healthcare worker attitudes by engaging providers through the supervisor-mentor relationship, including ongoing reflection on patient experience, stigma, and person-centered care.

#### Communication Skills

This strategy addresses gaps in provider communication skills by building those skills through supervised practice, including observation, feedback, and case-based reflection on actual interactions with people who have TB.

#### Knowledge (HCW)

This strategy addresses gaps in healthcare worker TB knowledge by building knowledge through ongoing one-on-one engagement with a more experienced colleague who teaches, troubleshoots, and reinforces TB practice.

#### Motivation

This strategy addresses weak HCW motivation by strengthening the professional relationships that sustain engagement over time, with supervisor-mentor relationships that provide recognition, reinforce competence and purpose, and support professional development in TB work.

#### Role Clarity

This strategy addresses unclear roles through ongoing supervisor engagement, including clarifying expectations, walking through unclear situations, and reinforcing role boundaries in practice.

#### Staffing

This strategy addresses TB workforce retention by providing ongoing support and professional development that help reduce burnout and keep staff from leaving, while building commitment, competence, and professional identity in TB roles.

#### Substance Use & Mental Health

This strategy addresses substance use and mental health barriers to TB care by providing supervision and mentorship on identifying, managing, and referring patients with co-occurring conditions, building the practiced skills and confidence for integrated care that training alone doesn't deliver.

#### Supervision and Support

This strategy addresses inadequate supervision and support by directly providing the ongoing, supportive, capacity-building engagement that is itself the supervision the barrier identifies as missing.

#### Training

This strategy addresses gaps left by one-off training by providing ongoing, practice-based skill development through clinical mentorship, supervised practice, communities of practice, coaching, and on-the-job problem-solving.

### Address Financial and Social Needs (Targeted) • 6 Barriers Directly Modifiable

#### Cost of Care

This strategy addresses the cost burden of TB care by directly removing or reducing the costs patients face through fee waivers, free or subsidized services, and linkage to social protection programs.

#### Financial Factors

This strategy addresses patient financial barriers by providing or linking people to financial, material, and social protection support that offsets the costs and income losses associated with seeking and completing TB care.

#### Gender Factors

#### This strategy addresses gendered barriers to care by providing material supports that make care easier to access, including childcare during clinic visits, transport support, and compensation for lost domestic labor or wages.

#### Holistic Prevention and Care

This strategy addresses fragmented, non-person-centered care by providing financial and social support directly or linking TB patients with existing support services, moving away from purely clinical care.

#### Legal Issues

This strategy addresses legal barriers to TB care by connecting TB-affected people with resources that help resolve or navigate those barriers, including legal aid, documentation and status-related services, and protections.

#### Work Factors

This strategy addresses work-related TB barriers by providing or linking people to support that protects against income and job security losses that interfere with care, including wage replacement, sickness benefits, employment protections, and support for informal workers.
